# Predicting the optimal switching time for extinction therapy in cancer

**DOI:** 10.64898/2026.12.02.26369490

**Authors:** Weiqi Wang, Joel S. Brown, Robert A. Gatenby, Corbin D. Jones, Daniel R. Schrider

## Abstract

Therapeutic resistance remains a major source of treatment failure and disease progression in cancer. Evolutionary models can help identify new vulnerabilities created as therapy changes the size and composition of a tumor. Extinction therapy seeks to exploit these vulnerabilities by applying a second treatment after an effective first treatment has reduced the cancer population to a vulnerable state, typically near its nadir. The timing of this second strike critical, but we do not know how best to assay tumor growth to determine when this second strike should occur. Using genetically explicit evolutionary simulations, Approximate Bayesian computation (ABC) for prediction, and analysis of longitudinal data from prostate cancer patients, we examined whether early treatment response can forecast nadir timing and inform treatment switching. From the simulation data, we showed that our ABC prediction can inform when to switch with relatively few assays of tumor cell population size taken early during the course of treatment; this approach outperformed standard practice of performing intermittent scans and switching treatments after observing progression/recurrence. However, the accuracy of the ABC prediction was affected by noise, suggesting that multiple independent measures should be used if possible. Using data from PSA from subjects in MAINSAIL and VENICE prostate cancer clinical trials, we were able to distinguish between patients that would go on to experience early progression from those for whom progression would be more delayed, although prediction of the nadir was weak. This likely reflects the variability among individuals in the trials and the inexact nature of the PSA test. That said, we were successful at predicting whether a subject was likely to progress in the near term. Together these results suggest that early, well timed surveillance of tumors—ideally with multiple assay modalities—can inform when to switch therapeutic agents as part of extinction therapy.

## 1 Introduction

Cancer treatments change the size and genetic composition of a malignant tumor cell population. An initially effective therapy can strongly reduce the number of sensitive cells while selecting for cell lineages that harbor resistance to the treatment that later repopulate the tumor. (Nowell, 1976; Merlo et al., 2006; Greaves and Maley, 2012). From a population-genetic perspective, this decline and recovery is a form of evolutionary rescue: adaptation allows a population to recover after an environmental change that would otherwise drive it toward extinction (Gomulkiewicz and Holt, 1995; Orr and Unckless, 2008, 2014). These evolutionary models also suggest that population can pass through a period in which it is both small and evolutionarily vulnerable.

“Extinction therapy” seeks to exploit this temporary vulnerability as follows: a highly effective first treatment (the “first strike”) shrinks the population, but before resistant cells repopulate it, a second treatment (the “second strike”) is then used to kill off the remaining cells in the already-diminished population (Gatenby et al., 2019, 2020). The rationale, motivated by the dynamics of anthropocene extinctions, is that even if the disruption caused by the second strike would previously have not been a threat to the population, because the population is already in a vulnerable state the second strike may be sufficient to drive it to extinction (Walther et al., 2015; Gatenby et al., 2020). The timing of the second strike may be crucial to its probability of success. For example, applying the second strike after the cancer cell population has had ample time to begin recovering will likely fail (Gatenby et al., 2020) because the population once again contains a large number of cells that could mutate to resistant genotypes, if these genotypes are not already present.

The time at which the population reaches its nadir following the first strike, *t*_min_, is an obvious target as the population size is minimized and thus the population-wide rate of influx of new mutations is minimized (Foo and Michor, 2009). Evolutionary modeling studies have shown that the optimal time for the second strike, *t*_opt_ should be near the nadir, *t*_min_, although in some conditions *t*_opt_ occurs slightly before or after the nadir (Patil et al., 2026; Dabi et al., 2026). However, a key practical question is whether available assays that capture proxies for tumor population size can be used to identify the nadir before too much regrowth has occurred for the second strike to have a high chance of success. Longitudinal biomarkers make this question testable in clinical data. For example, PSA trajectories have been used to estimate regression and growth rates in prostate cancer and to relate those rates to patient outcomes (Stein et al., 2008, 2011; Brady-Nicholls et al., 2020). Serial circulating-tumor-DNA measurements can also track response and emerging resistance (Dawson et al., 2013; Murtaza et al., 2013). However, previous tumor-growth studies have shown that while models can fit completed trajectories well, forecasting is less accurate (Benzekry et al., 2014), and sparse observation can leave dynamical parameters weakly determined (Raue et al., 2009). Further, current standard-of-care monitoring often identifies recurrence only after recovery has begun. It would therefore be preferable to predict the nadir in advance while the population is still approaching its minimum.

Here we examine the problem of predicting *t*_min_ in cancer patients in three ways (Figure 1). First, we use evolutionary-rescue simulations and Approximate Bayesian computation to ask whether early treatment response can anticipate the population *t*_min_ and whether acting on that prediction improves extinction outcomes compared with waiting for detectable regrowth. Second, we move to longitudinal data from prostate cancer clinical trial participants, assessing how well we can predict *t*_min_ and distinguish between early- and late-recurring cancers on the basis of PSA tests taken early after the beginning of treatment. After finding, not surprisingly, that prediction on empirical data is far more challenging than on simulated data, we then return to our simulations to assess the degree to which the addition of census noise degrades degrades forecasting performance, and evaluate the extent to which independent biomarker measurements can potentially compensate and restore our ABC predictor’s ability to improve outcomes.

**Figure 1:**
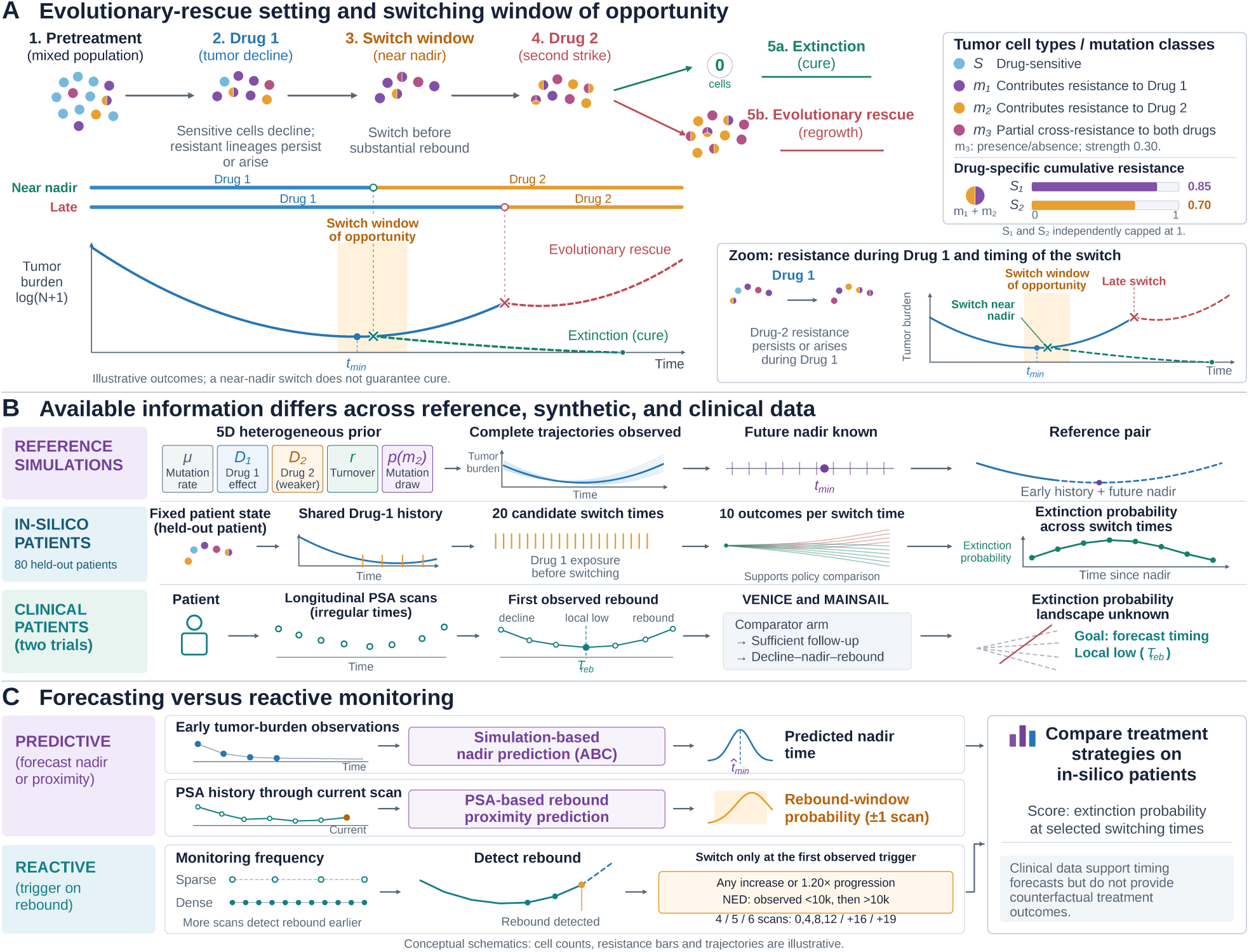
Study design for forecasting treatment-switching opportunities. **(A)** Overview of the evolutionary rescue model. Cell colors illustrate mutation classes without encoding exact mutation counts. The separate resistance inset illustrates independent drug-specific resistance levels *S*_1_ and *S*_2_. The first strike shrinks the population, but during this time resistant lineages may persist or arise—even those that are not currently being selected for by the application of drug 1. After switching to the second drug, we record whether extinction or evolutionary rescue ultimately occurs. This depends on the size of the population at the time of the second strike and whether resistance to drug 2 is already present. **(B)** The types of data examined in this study. Reference simulations pair early histories with known future nadirs. The 80 held-out simulated patients have a fixed trajectory before and during the first strike, but then stochastic treatment outcomes are simulated for each of the 20 possible times of the switch to drug 2, yielding estimates of the extinction probability for each possible switch time. We also examined PSA trajectories in metastatic prostate cancer patients, using the first observed local low followed by a rise, *T*_reb_, as the prediction target. **(C)** ABC uses four early population measurements to predict the nadir. We compare this forecast with three rules that switch treatment at the first observed increase, at 20% progression above the previous observed minimum, or upon recurrence above 10,000 simulated cells after a scan below that threshold. We evaluate each rule after four, five, and six scans on the common schedule of cycles 0, 4, 8, 12, 16, and 19. We record for which patients a given rule triggers a treatment switch and compare the resulting extinction probability estimates to those obtained from applying our ABC-predictive strategy to those same patients. The analyses of clinical trial participant data evaluate our ability to predict the timing of PSA rebound and to distinguish between patients that will experience early versus late progression.

## 2 Methods

### 2.1 Study design

The study has three linked components (Figure 1). The first component, in which we attempt to predict *t*_min_ in simulated data, relied on Approximate Bayesian Computation (ABC) for predictions (Beaumont et al., 2002; Sunnåker et al., 2013). Briefly, our ABC approach compares an observed early trajectory with a library of simulations (the “reference table”) and uses the nadir times of similar simulations to predict *t*_min_ for the observed trajectory. Our reference table contained 9,983 trajectories with measurements at cycles 0–3, a nadir after cycle 3, and at least one observation after the population first reached its minimum. We used these references to forecast nadir timing in 80 independently simulated patients. For each simulated patient, a single trajectory was simulated under treatment via drug 1 alone (the “drug 1 trajectory”). Next, for each possible time of initiating the second strike (the “switch time”), we performed ten simulation replicates for which the trajectory up until that switch time matched the drug 1 trajectory exactly, but then the outcomes after the switch were stochastic (following Dabi et al., 2026). This strategy allows us to measure how altering a particular patient’s switch time would change the distribution of treatment outcomes, information that can only be obtained for simulations. We then examined how well the forecasting principle evaluated on these simulated data transferred to clinical data for which frequent indirect measurements of tumor burden are available: PSA measurements in metastatic castrate-resistant prostate cancer (mCRPC) patients from the VENICE (Tannock et al., 2013) and MAINSAIL (Petrylak et al., 2015) clinical trials. We used the early PSA decline in these patients to forecast the time at which the PSA value would begin to rebound, *T*_reb_ (Section 2.6). Finally, we returned to the 80 simulated patients to isolate the effect of observation error and test whether averaging several independent measurements improved the timing decision.

### 2.2 Evolutionary-rescue simulations and heterogeneous patients

We used the genetically explicit evolutionary-rescue model of Dabi et al. (2026) implemented in SLiM 5.1 (Haller et al., 2026). This model begins with a pretreatment expansion phase from a single cell until the population size reaches at least 90% of 2^20^ cells. In the model, the treatment imposes some probability that sensitive cells will be killed during each cell cycle (the treatment’s “dose effect”). The first treatment is applied for some number of cell cycles following the pretreatment expansion phase, and we refer to the duration of this treatment as the “switch time”. At the switch time, the first treatment is discontinued and replaced with the second treatment, which has its own dose effect parameter. These treatments can be thought of as any therapeutic agent or combination thereof, but we use the shorthands drug 1 and drug 2 to refer to them throughout the paper. We used the version of this model that treats drug 1- and drug 2-specific resistance as quantitative traits for which individual resistance mutations have independent additive effects. This gives a graded resistance phenotype and allows different resistant lineages to respond differently to treatment.

Cells were diploid and reproduced clonally without recombination. The events in each cell cycle were 1) replication, 2) mutation, and 3) survival under background turnover and the active drug. The 80 held-out simulated patients and their independent ABC reference library used the same parameter distributions, including variation in mutation supply, turnover, and treatment effects (Table 1). Resistance mutations occur at a specified rate, are inherited by all descendant cells, and have no fitness cost in the absence of treatment. Mutations conferring resistance specifically to drug 1 are referred to as *m*_1_ mutations, and those conferring resistance to drug 2 are referred to as *m*_2_ mutations. Background turnover was sampled between 0.10 and 0.30 and held fixed within each trajectory. More details for these simulations, as well as a separate set of simulations used for predictions on clinical data, are shown in Table 2.

**Table 1:**
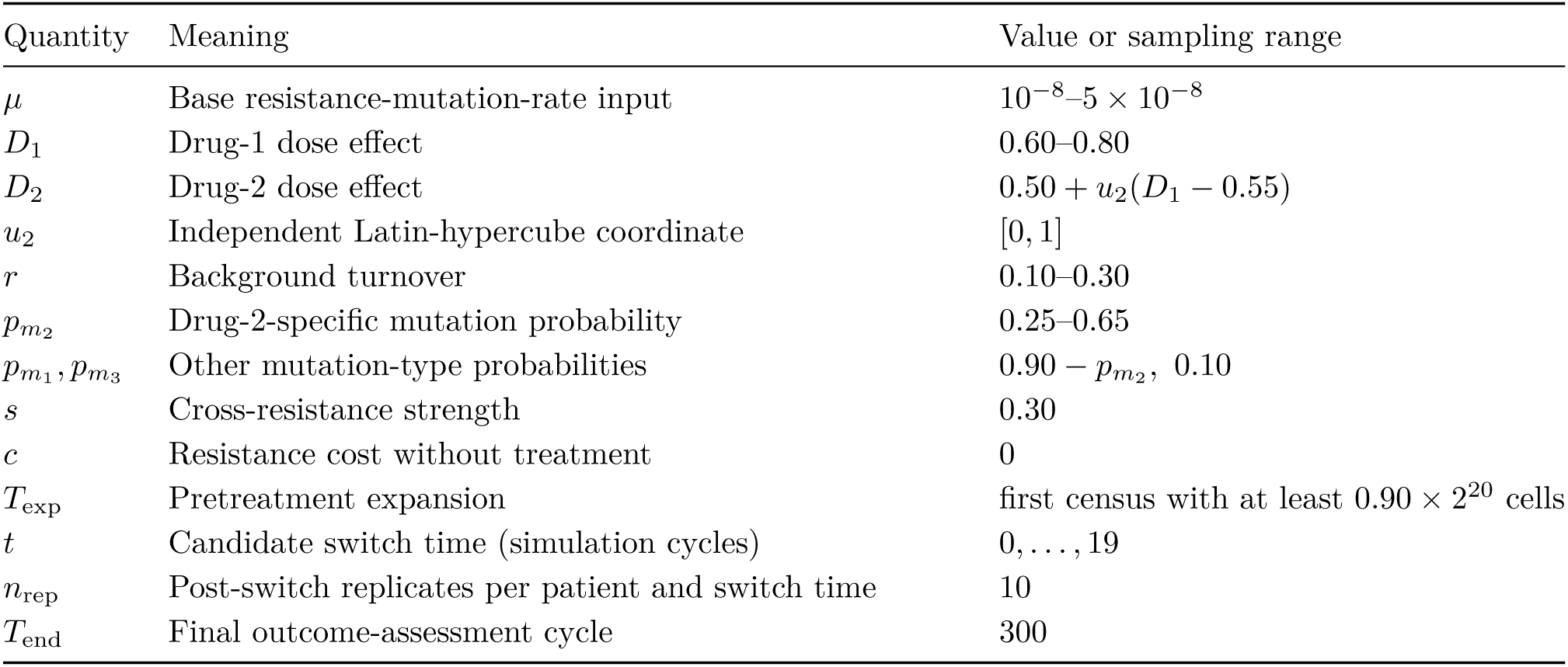
Primary in-silico design.

**Table 2:**
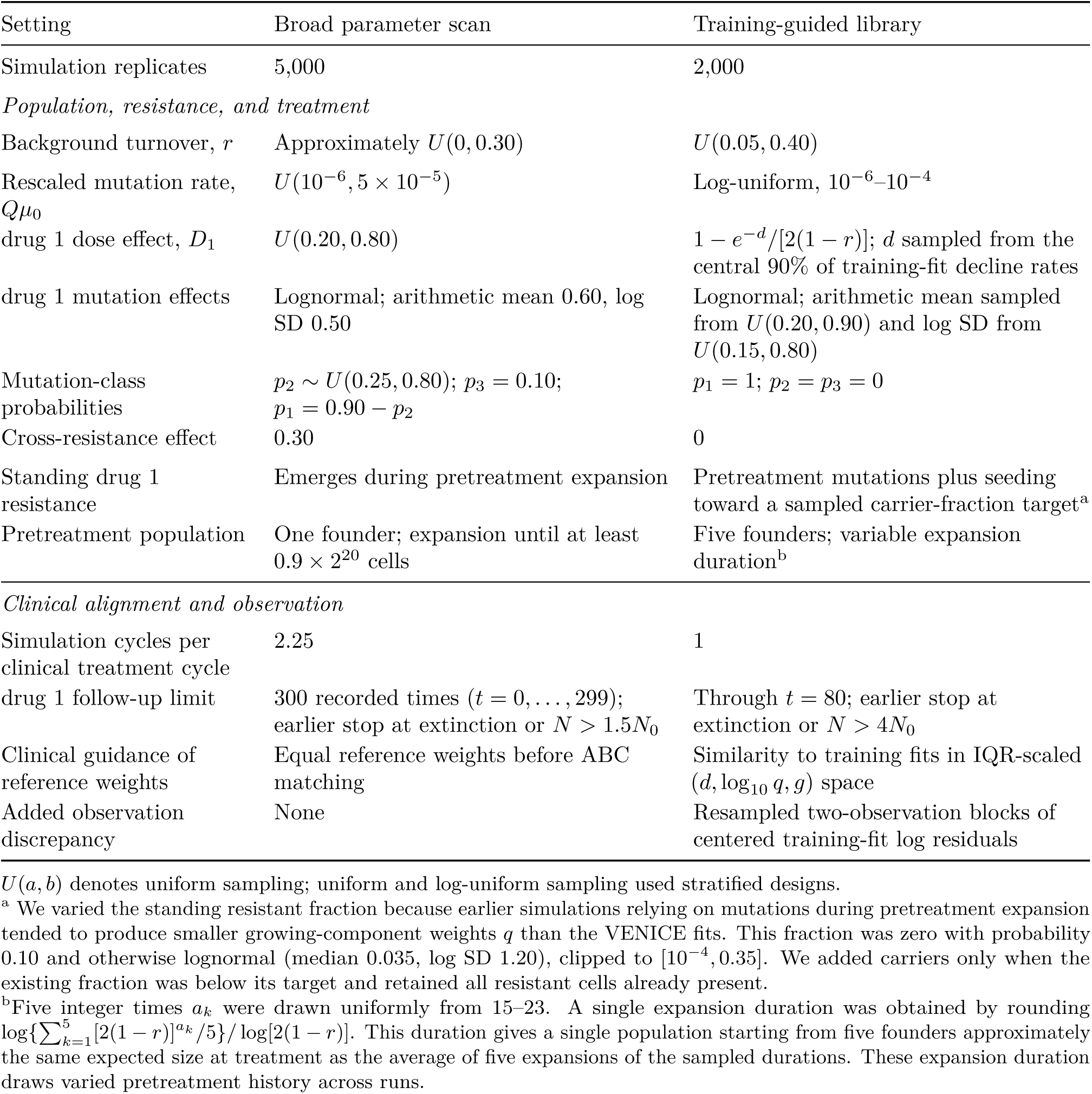
Simulation design for clinical forecasting. The first library (column “Broad parameter scan”) spanned a broad range of responses to drug 1. The second (“Training-guided library”) used VENICE training fits to guide treatment intensity and the relative weight given to each simulation when forecasting *T*_reb_ or classifying early and late rebound.

| Setting | Broad parameter scan | Training-guided library |
|---|---|---|
| Simulation replicates | 5,000 | 2,000 |
| *Population, resistance, and treatment* |  |  |
| Background turnover, *r* | Approximately *U*(0, 0.30) | *U*(0.05, 0.40) |
| Rescaled mutation rate, *Qµ*<sub>0</sub> | *U*(10<sup>−6</sup>, 5 × 10<sup>−5</sup>) | Log-uniform, 10<sup>−6</sup>–10<sup>−4</sup> |
| drug 1 dose effect, *D*<sub>1</sub> | *U*(0.20, 0.80) | 1 − *e*<sup>−*d*</sup>/[2(1 − *r*)]; *d* sampled from the central 90% of training-fit decline rates |
| drug 1 mutation effects | Lognormal; arithmetic mean 0.60, log SD 0.50 | Lognormal; arithmetic mean sampled from *U*(0.20, 0.90) and log SD from *U*(0.15, 0.80) |
| Mutation-class probabilities | *p*<sub>2</sub> ∼ *U*(0.25, 0.80); *p*<sub>3</sub> = 0.10; *p*<sub>1</sub> = 0.90 − *p*<sub>2</sub> | *p*<sub>1</sub> = 1; *p*<sub>2</sub> = *p*<sub>3</sub> = 0 |
| Cross-resistance effect | 0.30 | 0 |
| Standing drug 1 resistance | Emerges during pretreatment expansion | Pretreatment mutations plus seeding toward a sampled carrier-fraction target<sup>a</sup> |
| Pretreatment population | One founder; expansion until at least 0.9 × 2<sup>20</sup> cells | Five founders; variable expansion duration<sup>b</sup> |
| *Clinical alignment and observation* |  |  |
| Simulation cycles per clinical treatment cycle | 2.25 | 1 |
| drug 1 follow-up limit | 300 recorded times (*t* = 0, . . . , 299); earlier stop at extinction or *N* > 1.5*N*<sub>0</sub> | Through *t* = 80; earlier stop at extinction or *N* > 4*N*<sub>0</sub> |
| Clinical guidance of reference weights | Equal reference weights before ABC matching | Similarity to training fits in IQR-scaled (*d*, log<sub>10</sub> *q*, *g*) space |
| Added observation discrepancy | None | Resampled two-observation blocks of centered training-fit log residuals |

*U*(*a*, *b*) denotes uniform sampling; uniform and log-uniform sampling used stratified designs.
<sup>a</sup> We varied the standing resistant fraction because earlier simulations relying on mutations during pretreatment expansion tended to produce smaller growing-component weights *q* than the VENICE fits. This fraction was zero with probability 0.10 and otherwise lognormal (median 0.035, log SD 1.20), clipped to [10<sup>−4</sup>, 0.35]. We added carriers only when the existing fraction was below its target and retained all resistant cells already present.
<sup>b</sup>Five integer times *a*<sub>*k*</sub> were drawn uniformly from 15–23. A single expansion duration was obtained by rounding log{∑<sub>*k*=1</sub><sup>5</sup>[2(1 − *r*)]<sup>*a*<sub>*k*</sub></sup>/5}/ log[2(1 − *r*)]. This duration gives a single population starting from five founders approximately the same expected size at treatment as the average of five expansions of the sampled durations. These expansion duration draws varied pretreatment history across runs.

In the 80-patient *in silico* experiment and its reference library, each *m*_1_ or *m*_2_ mutation was assigned a resistance effect *w ∼* LogNormal(*−*0.635825624, 0.5). The lognormal parameters are the mean and standard deviation of ln *w* and give an uncapped arithmetic mean effect of approximately 0.6. The total strength of resistance of cell *j* to drug *a* is as follows:

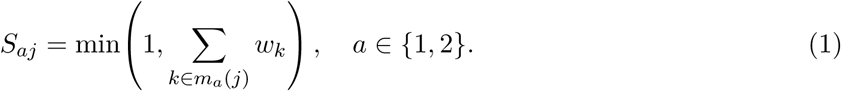

Here, *m_a_*(*j*) denotes the set of individual *m_a_*-class mutations carried by cell *j*, *w_k_* is the effect of mutation *k*, and *S_aj_* is that cell’s cumulative drug-specific resistance. To calculate the probability that a cell is killed by a drug, the drug’s dose effect is multiplied by 1 *− S_aj_*. Thus, *S_aj_* = 0 indicates no protection from the drug, *S_aj_* = 1 indicates complete resistance to the drug-induced killing effect, and intermediate values confer partial drug-specific protection.

Cells can also receive partial protection from drugs if they have a cross-resistance mutation, denoted *m*_3_. Unlike the quantitative resistance traits conferred by *m*_1_ and *m*_2_ mutations, cross-resistance is treated as a binary phenotype where if any *m*_3_ mutations are present the cell has the cross-resistance effect. Independent of any drug-specific resistance contributed by *S*_1_*_j_* and *S*_2_*_j_*, cross-resistance reduces the drug-induced killing effect of either treatment by a fixed cross-resistance strength, which was 30% in the 80-patient *in silico* patients and the initial reference library. The reference library for predicting the nadir in clinical data used drug 1-specific resistance only (Table 2). For cells carrying only *m*_3_, the per-cycle survival probability under drug *a* is (1 *− r*)[1 *− D_a_*(1 *− s*)], where *s* = 0.30 and *r* is the turnover rate. Whether these cells can grow therefore depends on treatment strength and background turnover. To summarize, survival in each cycle depended on background turnover, the dose effect of the active drug, accumulated drug-specific resistance, and cross-resistance.

Following Dabi et al. (2026), we simulated populations whose sizes peaked on the order of 10^6^ cells and used mutation rates on the order of 10*^−^*^5^. These populations might therefore be thought of as analogous to populations with *∼* 10^9^ cells and a mutation rate on the order of 10*^−^*^8^, but with key parameters rescaled with a scaling factor of *Q* = 1000. However, we note that it is likely that there are considerable discrepancies between the dynamics of our simulations and those of much larger populations due to rescaling effects (Dabi and Schrider, 2025; Ferrari et al., 2025; Marsh et al., 2026; Johri et al., 2026).

### 2.3 Fixed histories and extinction landscapes

Each of our *in silico* patients is represented by a combination of model parameters: the turnover rate, the mutation rate, drug 1’s dose effect, a coordinate determining drug 2’s dose effect, and the probability that a new resistance mutation was of type *m*_2_. 10% of mutations were always of type *m*_3_, and the remaining mutations were of type *m*_1_ (Table 1). Drug 2 was always weaker than drug 1. We generated 80 patients by drawing their model parameters via five-dimensional Latin hypercube sampling (McKay et al., 1979). The Latin-hypercube seed was 20260908. If a sampled patient went extinct during pretreatment expansion, we retained its biological parameters and retried with successive increments of 10,000 to the original stochastic seed until it survived to treatment. Fifty-five patients survived on the first seed; 17, 7, and 1 required one, two, and three additional seed offsets.

Each patient’s pretreatment and drug 1 trajectory was generated once and reused across all candidate switch times, including the same mutations and stochastic events before the switch. This was done by fixing the random seed throughout the simulation prior to onset of the second treatment, at which point a new random seed is supplied to generate a stochastic outcome following the second strike. Each of the 20 candidate switch times used ten post-switch replicates with independent seeds, giving 80 *×* 20 *×* 10 = 16,000 outcome simulations. A replicate counted as extinct if the cell population reached zero by cycle 300. Pre-switch relapse and populations still present at cycle 300 were scored as non-extinct for this endpoint.

Indexing the 20 candidate switch times by *l* = 1*, …,* 20, with physical time *t* = *l −* 1, we estimated for patient *i*

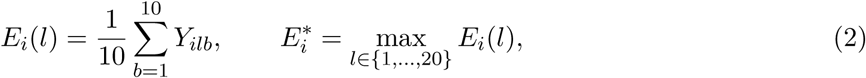

where *Y_ilb_* is the binary extinction outcome for replicate *b* at switch-time index *l*. We use *E_i_^∗^* as the empirical best-switch benchmark across the 20 tested switch times. Note that selecting the largest of 20 estimates based on ten replicates each can inflate this benchmark and overstate the difference compared to a fixed switching policy. Sixty patients had multiple switch times tied for the highest estimate of *E_i_^∗^*. We retained all ties and used the earliest when reporting a single optimal time.

The time of the nadir following the first strike, *t*_min_, was defined as the first simulated cell cycle that reached the minimum size across the complete trajectory obtained when administering drug 1 only. To characterize the extinction outcomes of a forecast-based treatment switch, we rounded the predicted nadir to the nearest integer and restricted it to cycles 0–19. Its switch-time index was *l̂_i_* = round(*t̂*_min,*i*_) + 1. We decomposed the gap from the empirical best switch as

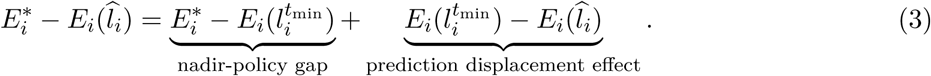

The first term measures how much is lost by using the nadir as the treatment landmark. When *l̂_i_* indexes the switch selected by the predicted nadir for patient *i*, the second term measures the additional change caused by error in forecasting *t*_min_.

### 2.4 ABC prediction from an independent reference library

To perform approximate Bayesian inference of *t*_min_, we generated a reference table of simulations independently from the same parameter distributions used for the 80 held-out patients. These simulations continually administered drug 1 after pretreatment expansion, with no subsequent treatment switch. Of 10,000 simulated drug 1 trajectories, 9,983 reached their nadir within cycles 4–18 and did not go extinct during the observation window which ended after the 20^th^ cycle. Reference simulations and held-out patients used independent stochastic histories.

The ABC query consisted of *x_t_* = log_10_(*N_t_* + 1) at cycles *t* = 0, 1, 2, 3. The matching summaries comprised (*x*_0_*, x*_1_*, x*_2_*, x*_3_) and the three consecutive changes (*x*_1_ *− x*_0_*, x*_2_ *− x*_1_*, x*_3_ *− x*_2_). We calculated separate root-mean-square distances between the population sizes and changes for a test simulation and each simulation in the reference table, and divided each distance by its pooled reference standard deviation (estimated separately for each training fold). The distances for a given reference-test comparison were combined as *D* = *D*_size_ + *λD*_change_. *λ* determines the relative weight given to the scaled changes in population size compared to the population sizes themselves. To estimate the nadir for a given test simulation, we only examined those *K* nearest reference simulations according to *D* and used inverse-distance weights to average their known nadir times, giving *t̂*_min_ (Beaumont et al., 2002; Sunnåker et al., 2013). To obtain optimal values of the *K* and *λ* hyperparameters, we performed a grid search across all combinations of *K ∈ {*10, 25, 50, 100, 200, 400*}* and *λ ∈ {*0.25, 0.5, 1, 2*}*. Five-fold cross-validation within the reference library was performed for each hyperparameter combination in this grid (seed 20260910), and the resulting selected values were *K* = 25 and *λ* = 2. We also evaluated ABC using only the four *x_t_* values; this population size-only version selected *K* = 100. These settings were then applied unchanged to estimate *t*_min_ for each of the 80 held-out patients. The outcomes of the second strikes were used only after prediction to assess the effectiveness of the selected switch time.

### 2.5 Reactive monitoring and detection-threshold sensitivity

To compare forecasting with waiting for evidence of regrowth, we monitored the saved drug 1 trajectories of the 80 *in silico* patients. At each scheduled census (a *scan*), a reactive strategy would trigger a switch to drug 2 if the counts seen so far met its rule. We compared three rules on the same schedule, described below. For each rule we evaluated three monitoring schedule: 1) Four scans covered cycles 0, 4, 8, and 12, 2) five scans added cycle 16, and 3) six scans added cycle 19. The last interval was three cycles because cycle 19 was the last recorded drug 1 cycle and the last switch time for which we had extinction estimates.

The three reactive monitoring rules that we evaluated were termed the “first-increase rule”, the “progression rule”, and the “recurrence rule”. The first-increase rule triggered a treatment switch as soon as the count from a scan exceeded that of the previous scan. The progression rule waited for the count to reach at least 1.20 times its smallest value at any earlier scan. We used the 20% increase as an illustrative threshold for detectable progression. The recurrence rule modeled a scenario in which the tumor first fell below the limit of detection. A count strictly below 10,000 simulated cells was considered a finding of no evidence of disease (NED), and a subsequent count strictly above 10,000 was considered evidence of recurrence and triggered a switch. With the scaling factor *Q* = 1000, this illustrative detection threshold corresponds to 10^7^ cells at the unscaled population size.

For each rule and schedule, we reported the number of patients whose scans triggered a switch. We then compared the extinction probability at that switch with the probability obtained by switching at the ABC forecast in the same patients. ABC used the first four counts (cycles 0–3) regardless of the number of scans in the reactive schedule. A patient who had not triggered by the last scan contributed to the count of patients monitored but had no second-strike outcome under that rule. We measured delay as the switch cycle minus the patient’s true *t*_min_. Two histories ended at cycle 16 when the growing tumor reached the simulator’s population cap. For these patients we used only scans prior to simulation cycle 16, including any trigger already observed, and left their later counts missing.

To separate the effect of scan frequency from the duration of follow-up, we also tested the first-increase rule with two to 20 scans spaced as evenly as possible across the range of integer cycles from 0 to 19. We repeated this comparison over cycles 0–12 with two to 13 scans. We obtained 95% intervals for reactive outcomes and paired differences by resampling the patients 2,000 times and retaining each patient’s extinction estimates at all candidate switch times.

### 2.6 Clinical trial data and forecasting experiments

#### Clinical records and prediction target

One approach to predicting *t*_min_ is to measure a proxy for cancer cell population size frequently early in treatment and test whether its decline predicts the later rebound. For some cancers, longitudinal biomarkers make this question testable in clinical data, such as PSA levels in prostate cancer. To examine whether early declines in PSA could predict the timing of eventual PSA rebounds, we analyzed longitudinal PSA measurements from the comparator arms of the VENICE and MAINSAIL trials, obtained through Project Data Sphere (Tannock et al., 2013; Petrylak et al., 2015; Green et al., 2015). Patients in both trials received docetaxel, prednisone, and placebo, with treatment cycles scheduled every 21 days. We treated baseline as cycle 0 and, when multiple positive PSA measurements were available within a cycle, selected the one closest to the scheduled visit.

Unlike the simulations, which recorded tumor cell counts at every cycle, clinical PSA measurements were available only at scheduled visits. We therefore defined *T*_reb_ as the first observed local minimum after cycle 3: the earliest PSA measurement that was no higher than the preceding measurement and was followed by a strictly higher value at the next available visit.

We chose this endpoint to capture the first observed reversal of the initial treatment response, rather than the lowest PSA value over the entire follow-up. In 94 of 263 evaluable VENICE patients (35.7%), the global minimum occurred after this initial rebound (Figure S18). In such cases, the global minimum may not represent the initial decline-to-rebound transition.

For the later experiments, we randomly split the 231 patients who met the curve-fitting criterion below. We used 184 training histories to guide the new simulations and fit clinical predictors, reserving the other 47 for testing. We evaluated transfer to the MAINSAIL data by examining the set of 181 patients with PSA at cycles 0–3, at least two later readings, and an observed *T*_reb_ defined in the same manner as for the VENICE cohort (Figure S27 and *Additional analysis details for reproducibility*).

#### Direct transfer from simulations to VENICE

We first asked how well the simulation-based ABC approach transferred directly to VENICE. We matched each patient’s PSA measurements through cycle 3, expressed as log ratios to baseline, and their early decline slope to the corresponding features of simulated drug 1 trajectories (Table 2). Because ABC relies on nearby simulated trajectories, we restricted this analysis to patients whose early responses were sufficiently represented in the reference library as follows. We defined an empirical support threshold as the 95th percentile of the distances from each simulation to its 25th nearest simulated neighbor. Patients whose 25th nearest simulation exceeded this threshold were excluded to avoid predictions based on poorly matched references. We also restricted the set of patients to those whose *T*_reb_ occurred between treatment cycles 4–12, covering the period through the 95th percentile of observed VENICE rebound times while excluding the sparsely represented late tail. For the 90 patients meeting both criteria, ABC predicted rebound timing by averaging the rebound cycles of the 25 closest simulations, weighted inversely by distance.

Even when early trajectories were well matched, differences between simulated tumor dynamics and clinical PSA responses could introduce systematic errors in the predicted rebound times. We therefore tested whether clinical data could correct these errors by fitting a Gaussian process to the difference between observed and ABC-predicted rebound cycles. Corrected forecasts were evaluated using patient-level cross-validation in the same 90 patients. As a simulation-independent comparison, we also evaluated ridge regression using early PSA measurements. Because ridge regression did not require support from the simulation library, we included all 263 patients with an observed *T*_reb_, using the median rebound cycle in each training fold as the benchmark.

#### Characterizing decline and regrowth

Clinical PSA trajectories often showed irregular fluctuations, making the underlying patterns of decline and regrowth difficult to interpret. We therefore asked whether these trajectories could still be approximated by the characteristic U-shaped pattern expected from evolutionary rescue, in which an initially declining population is eventually overtaken by a growing resistant population. To examine this, we first characterized the completed PSA histories using a biexponential model (Stein et al., 2008, 2011),

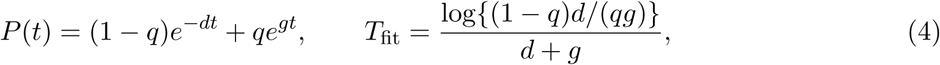

where *P* (*t*) is PSA relative to baseline, *d* and *g* describe the rates of decline and growth, and *q* is the initial weight of the growing component. We fitted the model by minimizing squared errors on the log scale. We excluded a fit only if its estimated minimum fell outside the observed follow-up window and either *g* or *q* was within 1% of its lower fitting bound. The 32 fits that met both conditions were excluded.

The fitted minimum, *T*_fit_, describes the global minimum of a smooth curve, whereas *T*_reb_ is our main clinical forecasting target. We compared the two to assess how well the fitted model captured the observed rebound timing. We also examined whether the first four PSA measurements could constrain the fitted values of *d*, *q*, and *g* in the training patients (see the curve-fitting and early-parameter analyses).

#### Using the clinical fits to guide a second library

We used the completed histories of VENICE training patients to guide a second simulation library, first by matching their decline rates and then by weighting simulations according to their overall fitted trajectories. For each of 2,000 simulations, we sampled a decline rate *d* from the middle 90% of the fitted rates among the 184 VENICE training patients. Given the simulated turnover rate, we calculated the dose effect for drug 1 needed to produce that expected rate of decline in treatment-sensitive cells (Table 2). We then fitted the same biexponential model to each simulated trajectory.

Matching the initial decline alone did not determine how the population would subsequently rebound. We therefore used the fitted decline and growth parameters to give greater weight to simulations that resembled the full treatment responses of the training patients. For each training patient, we identified the 25 closest simulated fits using the distance between their *d*, log_10_ *q*, and *g* values, with each parameter scaled by its interquartile range among training patients. We allocated 90% of the total reference weight equally across training patients, distributing each patient’s share among their 25 nearest simulations in inverse proportion to distance. The remaining 10% was distributed uniformly across all simulated fits to retain broader reference coverage.

However, fitting smooth simulated trajectories still did not account for the short-term PSA fluctuations that could affect the observed *T*_reb_. For example, a temporary PSA increase could establish an early local minimum even if PSA subsequently declined further. We therefore tested whether incorporating the variation observed around the fitted clinical curves would improve the correspondence between simulated and clinical rebound times. For each simulation, we randomly selected one VENICE training patient and calculated the differences between that patient’s observed and fitted log PSA values at visits after the baseline measurement (treatment cycle 0). After centering these residuals on their median, we resampled consecutive pairs and added them to the simulated log-relative cell counts from cycle 1 onward. This introduced fluctuations without changing the underlying simulated population dynamics. The residuals represented departures from the fitted clinical curves, rather than a separately calibrated measurement-error model.

We identified *T*_reb_ separately in the original and residual-adjusted trajectories, allowing the added fluctuations to affect both early observations and the detected rebound cycle. The residual-adjusted trajectories were used for the primary ABC forecasts, while the original trajectories provided information about sensitivity to random fluctuations in the PSA data.

#### Forecasting the rebound cycle

We first applied the second-library ABC model described above to 47 held-out VENICE and 181 MAINSAIL patients using four PSA measurements. To assess the value of additional measurements without changing the evaluation population, we compared forecasts using between two and six readings in the same 28 VENICE and 94 MAINSAIL patients, all of whom had measurements through cycle 5 and *T*_reb_ *>* 5. Each forecast used only the measurements available up to that point. We compared ABC with its Gaussian-process correction, VENICE-trained ridge regression, and the VENICE training median (see the forecasting and tuning procedures). We also repeated the analysis using the first occurrence of the global PSA minimum, followed by a later measurement, as an alternative endpoint. This six-measurement comparison included 28 VENICE and 72 MAINSAIL patients with both endpoints after cycle 5 (Figure S26).

#### Classifying early and late rebound

We next tested whether early PSA could distinguish early from late rebound rather than predict its exact timing. We defined early rebound as *T*_reb_ *≤* 8, and late rebound *T*_reb_ *>* 8. Using the same 28 VENICE and 94 MAINSAIL patients, ABC estimated the probability of late rebound from the weights of matched simulations. We selected ABC settings by area under the ROC curve (AUROC) and its classification threshold by balanced accuracy in reference cross-validation. We also evaluated a logistic regression model trained on the training partition of the VENICE data. We also compared performance across measurement counts and tested alternative early vs. late cutoffs of cycles 6, 7, and 9. For the logistic regression model, we assessed the extent to which the amount of training data affected performance, we trained the six-reading PSA classifier on five sample sizes ranging from 45 to 154 patients, drawing 20 stratified subsets at each size from the 182 eligible VENICE training patients. We also fitted the model using all 182 training patients, evaluating every model on the same held-out patients.

We also tested whether baseline clinical and laboratory information could improve early-versus-late rebound classification beyond PSA alone. Using the VENICE training patients, we compared classifiers based on the first six PSA measurements, baseline variables, or both. The baseline variables included absolute PSA, performance status, BMI, and laboratory measurements such as testosterone, hemoglobin, and blood chemistry. We evaluated the models in the same 28 held-out VENICE patients; MAINSAIL was excluded because its laboratory records were insufficiently complete (Figure S15). All preprocessing and model tuning steps for all classifiers were performed using training patients only.

#### Updating predictions during follow-up

Our biexponential analysis suggested why predicting rebound from early PSA alone was difficult: the first few measurements constrained the initial decline rate *d* much more strongly than the growing component’s weight *q* or the growth rate *g*. Different combinations of these parameters could therefore produce similar early declines but reach their minima at very different times. We next asked whether additional PSA measurements could gradually distinguish these possible trajectories and improve rebound forecasts.

We first developed an empirical Bayes approach using the completed PSA fits from the 184 VENICE training patients. We sampled 10,000 joint (*d, q, g*) parameter sets with replacement from these fits, adding small independent Gaussian perturbations (*σ* = 0.08) to log *d*, log *g*, and log (*q/*(1 *− q*)). This generated a range of synthetic PSA curves while approximately preserving the relationships among parameters observed in the training patients. To test whether the observed pairing of *q* and *g* helped predict rebound, we ranked the 184 training patients by their fitted decline rate *d* and divided them into five approximately equally sized groups. We then shuffled *g* among patients within each group, keeping each patient’s *d* and *q* together, and repeated the forecasts using this modified prior.

As each new PSA measurement became available, we updated the weight of every candidate curve according to how closely it matched the patient’s observed history. For each candidate curve *j*, we calculated *L_j_*, the likelihood of the patient’s post-baseline log-relative PSA measurements through the current visit under that curve. We used Student-*t* errors with four degrees of freedom and a common scale estimated from the VENICE training residuals. The updated weight of curve *j* was *w_j_* = *L_j_*/∑_*k*=1_^10,000^ *L_k_*, where the denominator sums the likelihoods of all 10,000 candidate curves. We then preserved the patient’s actual measurements and generated possible future PSA trajectories through cycle 80 using the weighted curves and resampled blocks of training-fit residuals. From these trajectories, we estimated the weighted median and central 95% prediction interval for *T*_reb_. These intervals were conditional on an observable rebound by cycle 80, and the probability of no such rebound was recorded separately.

We first evaluated forecasts using two through six measurements in the same 28 VENICE and 94 MAINSAIL patients used for the earlier ABC comparisons. We then updated predictions at each available visit, beginning with the fourth measurement, in all 47 held-out VENICE and 181 MAINSAIL patients. Only forecasts made before *T*_reb_ were scored. We compared the empirical Bayes forecasts with two simpler benchmarks: the fixed VENICE training median (cycle 6), and a median recalculated at each visit from training patients whose rebound had not yet been confirmed. The second benchmark tested how much could be predicted simply from reaching a later visit without an observed rebound, rather than from changes in PSA itself.

We then examined a different question: could the recent PSA trend indicate that a patient was already approaching the rebound, even without reliably predicting its exact cycle? In particular, we asked whether the current measurement was within one recorded visit of *T*_reb_. Because individual PSA measurements can fluctuate substantially, we used a robust Kalman filter to estimate a smoother underlying trend from the observations available up to each visit (Kalman, 1960; Roth et al., 2013). The filter tracked log-relative PSA level, slope, and acceleration, accounting for the actual time between measurements in units of 21 days. A Student-*t* update reduced the influence of unusually large fluctuations.

We used three features from the filtered trajectory to train a logistic classifier: how close the current slope was to zero, whether the slope had increased since the previous visit, and whether it had increased over two consecutive intervals. The latter two features captured possible slowing of the decline before rebound. The model used standardized features, nonnegative coefficients, and L2 regularization.

To determine whether these PSA trends provided information beyond the passage of time, we compared this model with a second logistic classifier using only the elapsed time since the fourth measurement. Both classifiers were fitted using VENICE training visits, with probability thresholds selected to maximize training-set balanced accuracy. A visit was labeled positive if it occurred within one available observation of *T*_reb_. The primary evaluation included visits up to and including the local minimum, before the confirming rise was observed. A sensitivity analysis also included the following visit, when the rise confirmed *T*_reb_ (see the sequential evaluation criteria).

We evaluated timing forecasts using mean absolute error and Spearman rank correlation between the true and predicted valuse of *T*_reb_. For the rebound-window classifiers we evaluated performance using AUROC. Confidence intervals were obtained by resampling patients while keeping their repeated visits together and predictions (1,000 resamples for the initial transfer comparisons and 2,000 for subsequent comparisons described in Figure S27).

### 2.7 Observation-noise and multiple-biomarker stress test

To isolate the effect of imperfect measurements on our predictions, we kept the true population histories and post-switch outcomes fixed and varied only what the observer could measure in the presence of noise. For patient *i*, biomarker *b*, noise realization *r*, and observation time *t*, we generated

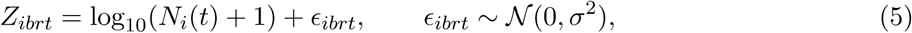

with independent errors across patients, biomarkers, realizations, and observation times. We used 100 noise realizations at each *σ ∈ {*0, 0.05, 0.10, 0.20, 0.30*}*. ABC used observations at cycles 0–3 from one biomarker or the arithmetic mean of two or three biomarkers measured on the log scale. Under this observation model, averaging *B* independent signals reduces the imposed error variance to *σ*^2^*/B*.

Each reactive rule used the first biomarker alone. We converted its reading *Z* back to a count as max(10*^Z^* − 1, 0) and applied the four-, five-, and six-scan schedules described in Section 2.5. For a direct comparison with ABC, we used that same biomarker and matched the patient and noise realization whenever a reactive rule triggered. Separately, we evaluated ABC with one, two, and three biomarkers in all 80 patients. The bootstrap for paired extinction differences resampled whole patients 2,000 times, keeping the 100 noise realizations for a patient together. The fitted predictor and the extinction estimate at each switch time were held fixed.

## 3 Results

### 3.1 The optimal timing of treatment switch varies across a simulated patient cohort

We used the evolutionary rescue simulation model from Dabi et al. (2026) to investigate the feasibility of predicting a favorable time for switching from first- to second-line therapies in cancer. We simulated a set of 80 *in silico* patients under the quantitative-resistance trait version of this model as described in the Methods. For each *in silico* patient, we recorded a fixed population size trajectory obtained when treatment with drug 1 continued through the observation period (the “drug 1 trajectory”), and also estimated the extinction probability obtained when this trajectory was interrupted by initiating a second strike at each possible switch time. The outcomes of these simulations served as held-out test data for many of the analyses below.

These simulations exhibited substantial variation in the depth and rate of response to the first drug, and also in the timing of the eventual rebound (Figure 2a). Across all *in silico* patients, *t*_min_ ranged from cycle 5 to 12 (with “cycle” here referring to the number of cell cycles of the simulation following the onset of treatment), with mean 8.73, standard deviation 1.63, and median 9. All four measurements of the population size, or “scans”, used to predict *t*_min_ occurred before the nadir for each *in silico* patient.

**Figure 2:**
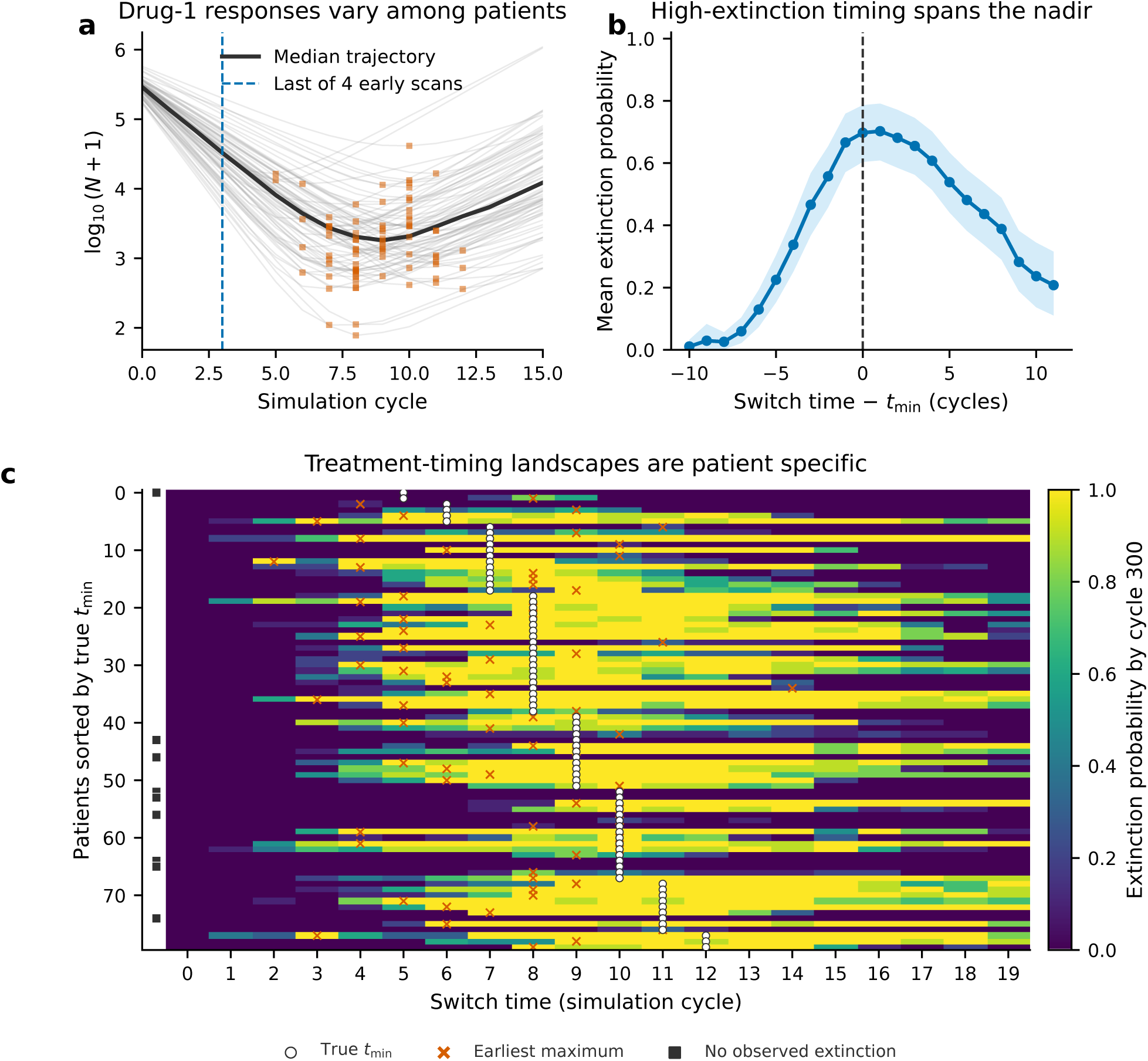
Heterogeneous patients exhibit distinct second-strike timing landscapes. (a) Drug 1 trajectories of the 80 simulated patients, with individual trajectories in gray, their median in black, nadirs in orange, and the final predictive input marked by the blue dashed line. (b) Mean extinction probability aligned by each patient’s true nadir. Shading gives a patient-bootstrap 95% interval; switch times tested in fewer than 20 patients are omitted. (c) Patient-specific extinction estimates, ordered by true nadir. White circles mark the nadir, orange crosses mark the earliest switch setting to achieve the highest observed extinction estimate (ties were possible), and black squares to the left of the heatmap mark patients with zero observed extinction across all tested settings. Each estimate of extinction probability was based on ten post-switch replicates. The horizontal axis gives the switch time in number of simulation cycles since the beginning of treatment with drug 1 (0–19).

The extinction landscape also varied markedly from patient to patient. Some *in silico* patients had a broad interval of favorable switch times, some had a narrow peak, and some had zero observed extinction events at every tested switch time. When the landscapes were aligned by each patient’s nadir, mean extinction probability was highest across a region surrounding the nadir (Figure 2b,c). The earliest maximum occurred at the nadir for some patients and several cycles later for others. These results were consistent with our previous simulation study of this model (Dabi et al., 2026) and an analytical study by Patil et al. (2026), and support using the nadir as a common timing landmark even though the proximity between the optimal switch time and *t*_min_ may vary somewhat from patient to patient.

### 3.2 In simulated data, repeated early scans can be used to predict the nadir and improve extinction probability

We used approximate Bayesian computation to predict *t*_min_ based on repeated early measures of the cancer cell population size in our simulations (Methods). To perform these predictions, we generated an independent reference library of simulations that covered the nadir range of the 80 held-out *in silico* patients (Figure S1). Using only cycles 0–3, ABC predicted *t*_min_ with mean absolute error (MAE) of 0.883 cycles, root mean squared error (RMSE) of 1.137 cycles, and mean signed error of *−*0.030 cycles (Figure 3). Across the 80 held-out patients, Spearman’s correlation between predicted and true nadir times was *ρ* = 0.752. Predictions were within one cell cycle of the true value of *t*_min_ for 63.7% of patients and within two cycles for 91.2%.

**Figure 3:**
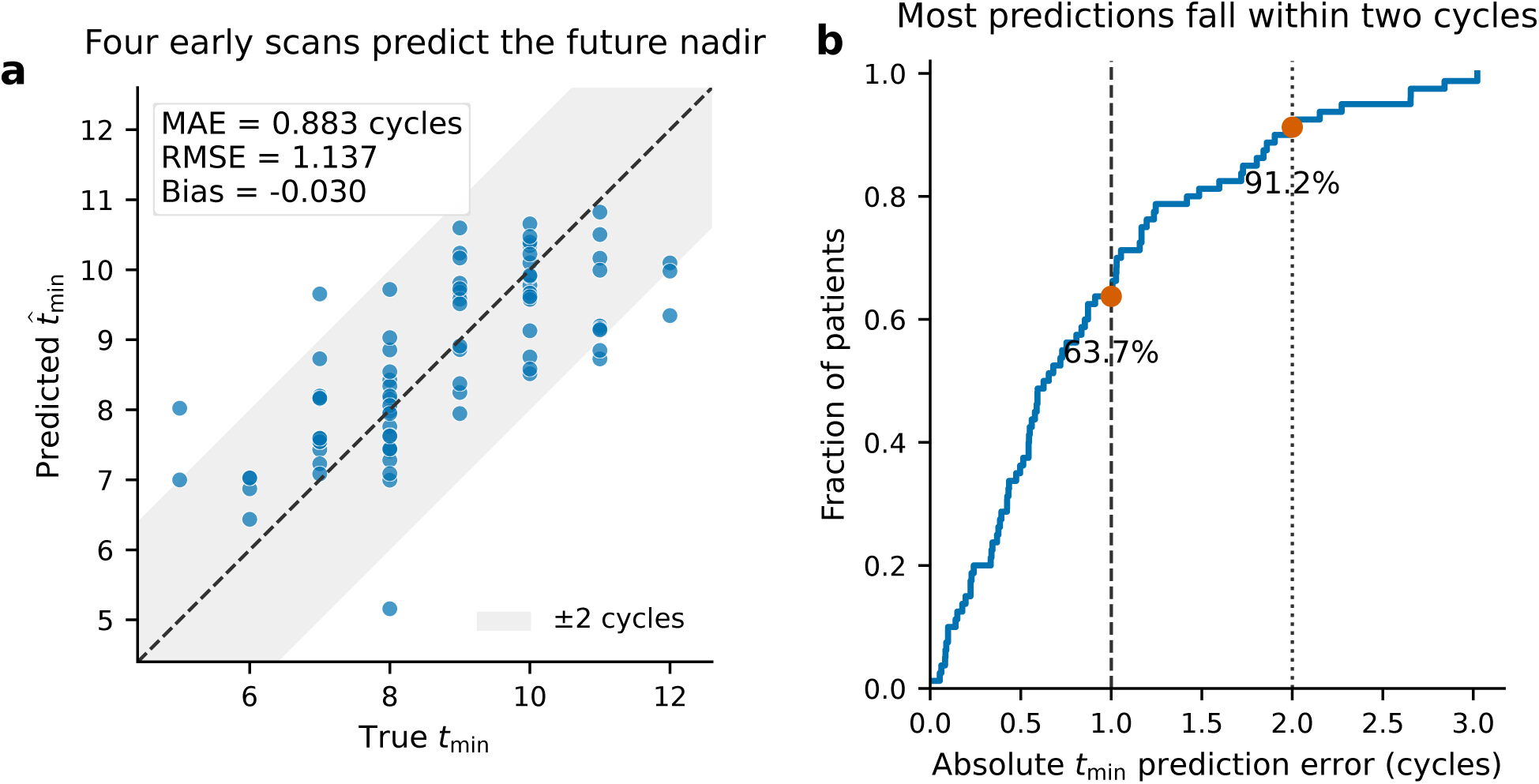
Four early scans predict the future nadir in simulated data. (a) Predicted versus true *t*_min_ for 80 *in silico* patients using observations of the population size trajectory across cycles 0–3, with the identity line and a *±*2-cycle region. (b) Cumulative absolute-error distribution of *t*_min_ predictions on the same *in silico* patients shown in panel (a). 63.7% of predictions fall within one simulation cycle and 91.2% within two.

These timing errors had little effect on the average treatment outcome (Figure S28). Mean extinction probability was 0.70375 when switching at the ABC-predicted nadir, 0.69750 at the known nadir, and 0.77000 at the empirically observed optimal switch time (the “oracle” in Figure S28). Thus, the difference in extinction probability between switching at the optimal switch time and switching at our estimate *t̂_min_* was 0.06625, and this difference is primarily due to the fact that *t*_min_ does not always maximize the observed extinction estimate (the “nadir-policy gap” term in Equation 3) rather than our error in predicting *t*_min_ (the “prediction-displacement” term in Equation 3). The latter was *−*0.00625, meaning that our forecast error had, on average, almost no impact on extinction probability, and in fact moved the switch to a time with a slightly higher estimated extinction probability than that obtained at *t*_min_.

### 3.3 In simulated patients, monitoring via intermittent scans is less effective than prediction based on the same number of scans conducted in rapid succession early during treatment

How many scans would it take to recognize regrowth in time for an effective second strike? With four scans distributed over cycles 0–12, the first-increase rule detected regrowth in 63 of the 80 simulated patients. In those 63, mean estimated extinction probability was 0.608 when switching upon detection compared to 0.686 when switching at the nadir predicted from the four early counts. All 17 of the other patients showed an increase at the next scan, at cycle 16. Across all 80 patients, reactive switching then gave an extinction probability of 0.601, compared with 0.704 for ABC, a paired difference of 0.103 (95% interval [0.045, 0.159]). These noiseless outcomes were the same after six scans (Table S2 and Figure S20).

More frequent scans narrowed this difference (Figure 4). When we observed every cycle through cycle 19, all 80 patients showed an increase one cycle after their true nadir. Mean extinction probability was 0.703 for a switch at that increase and 0.704 for the early ABC forecast (paired difference 0.001, 95% interval [*−*0.021, 0.021]). An earlier end to follow-up mattered even with a scan every cycle. By cycle 12, 77 patients had shown an increase, while the other three had just reached their nadir. In this model, four measurements at the start of treatment gave extinction outcomes close to those achieved by monitoring every cycle through rebound.

**Figure 4:**
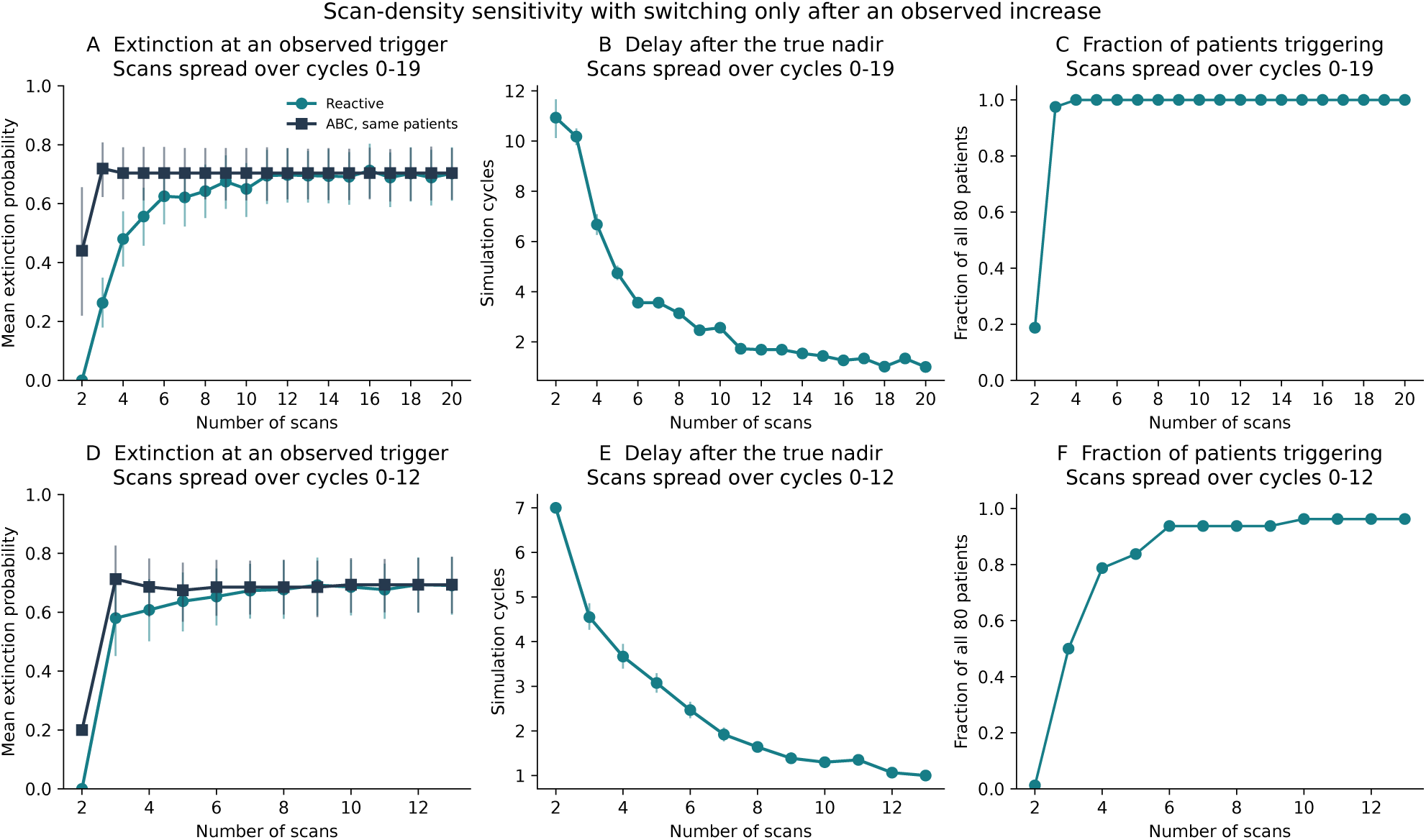
Scan frequency and follow-up duration determine when regrowth is observed. Noiseless observations were placed as evenly as possible at integer cycles over cycles 0–19 (A–C) or 0–12 (D–F). Panels A and D show estimated extinction probabilities for switching at the first observed increase or at the ABC forecast, averaged over the same patients with a detected increase. Panels B and E show mean reactive switch delay relative to the true nadir. Panels C and F show the fraction of all 80 patients for whom reactive monitoring triggers a second strike. Error bars show 95% patient-bootstrap intervals.

### 3.4 Waiting for detectable progression or recurrence delays the second strike

Our initial reactive monitoring strategy administered a treatment switch even if a very small increase in the cancer population size was observed. However, in clinical data small increases cannot be distinguished from measurement noise, and thus a larger increase (typically 20%) is required before considering the disease to have progressed delayed the switch. When we required a 20% increase relative to the previous observed minimum, we observed that the treatment switch was delayed considerably. Fifty-seven patients met this 20% threshold by the fourth scan and all 80 met it by the fifth. Across all 80, switching at observed progression occurred an average of 4.33 cycles after the true nadir. The mean estimated extinction probability was 0.588, compared with 0.704 when switching at ABC’s prediction in the same patients (paired difference 0.116, 95% interval [0.056, 0.179]).

Our third reactive monitoring treatment rule was modeled after diseases for which a first-line therapy often results in complete remission, but later on may recurr. In our model this corresponds to a cancer cell population that shrinks below a detection threshold prior to evolutionary rescue causing it to eventually recover above this threshold; we refer to this as the NED threshold and set it to 10,000 simulated cells (Methods). We found that when examining our *in silico* patients, the population often required several cycles of growth following *t*_min_ to once again rise above our NED threshold (Figure 5A). The four-, five-, and six-scan schedules detected recurrence after NED in 11, 41, and 60 patients, respectively. Of the 80 patients monitored on the six-scan schedule, 70 had an observed count below the threshold and 60 of those later had a count above it. For these 60 patients, recurrence was detected an average of 7.68 cycles after the true nadir. Switching then gave a mean extinction probability of 0.340, versus 0.770 with ABC (paired difference 0.430, 95% interval [0.325, 0.529]; Figure 5B).

**Figure 5:**
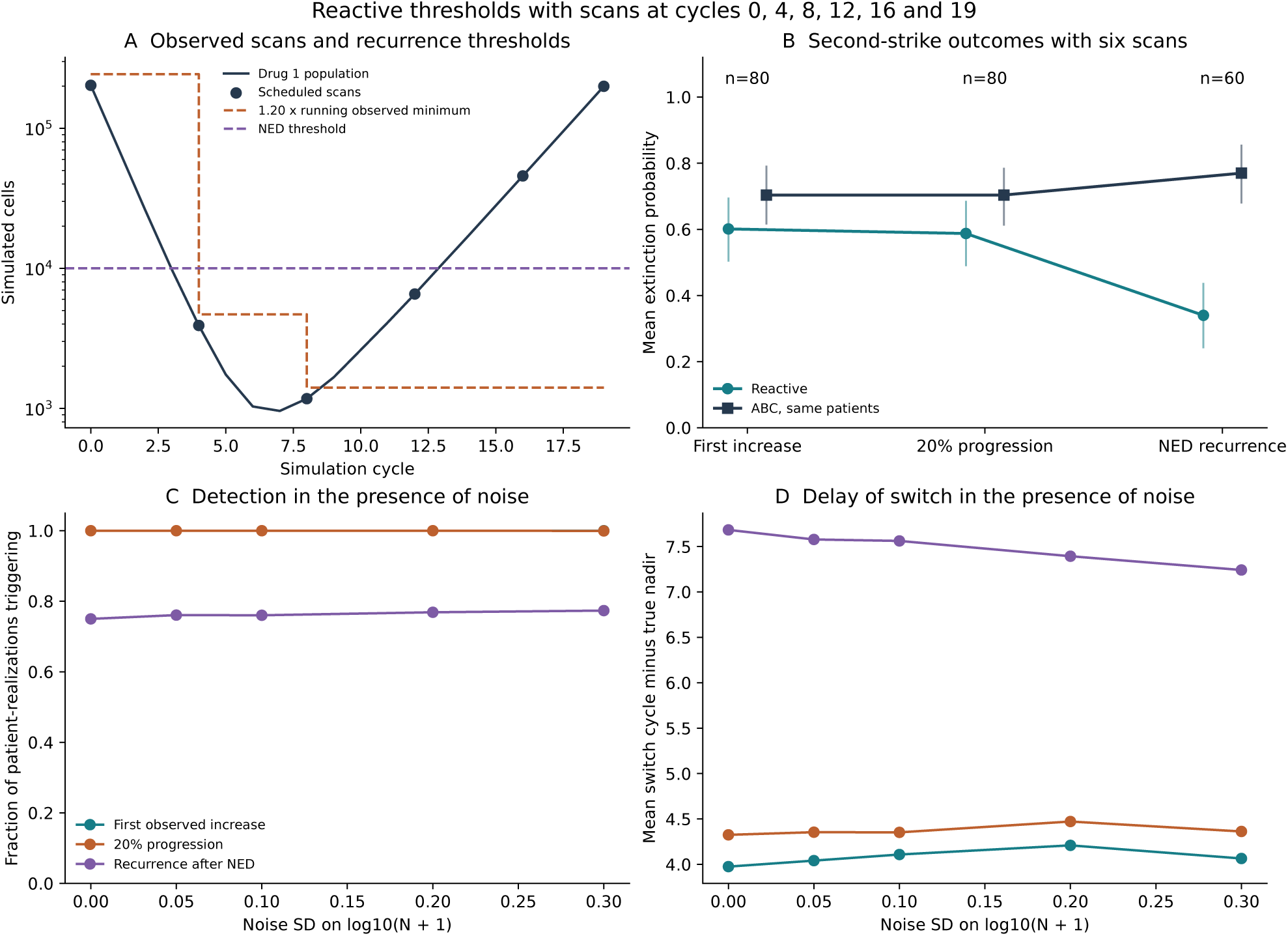
A reactive switch waits for regrowth to cross an observable threshold. (A) Noiseless drug 1 trajectory with scans at cycles 0, 4, 8, 12, 16, and 19. The orange dashed line marks 1.20 times the running minimum of the available scans, and the purple dashed line marks the 10,000-cell detection threshold. (B) Noiseless extinction estimates under the three reactive monitoring rules and ABC in the same patients. All 80 patients triggered the first-increase and progression rules, and 60 triggered the NED rule. Whiskers show 95% patient-bootstrap intervals. (C) Fraction of the patient–realization pairs that triggered with one noisy biomarker at each noise level. (D) Mean reactive switch delay after the true nadir among the pairs triggering at that noise level. Panels C and D use 100 noise realizations per patient.

### 3.5 Early measurements of tumor burden yield poor estimates of the time to observed progression in prostate cancer patients

In VENICE, 263 patients had an evaluable rebound (Figure 6A). We tested whether the first four PSA measurements could predict *T*_reb_ in the 90 patients whose early responses were represented in the simulation library and whose rebound occurred in cycles 4–12 (Figure S27). ABC’s mean absolute error (MAE) was 1.87 treatment cycles, compared with 1.83 for the reference-median forecast. A Gaussian-process correction reduced MAE to 1.78, although predictions from both models had near-zero correlations with observed rebound times (Figures S2 and S4). As an alternative to using simulated data for predictions, we trained and evaluated a ridge regression model on the VENICE patients with an observed *T*_reb_ via cross-validation, obtaining an MAE of 2.00 cycles, compared with 1.92 for the training-fold median (Figure S3).

**Figure 6:**
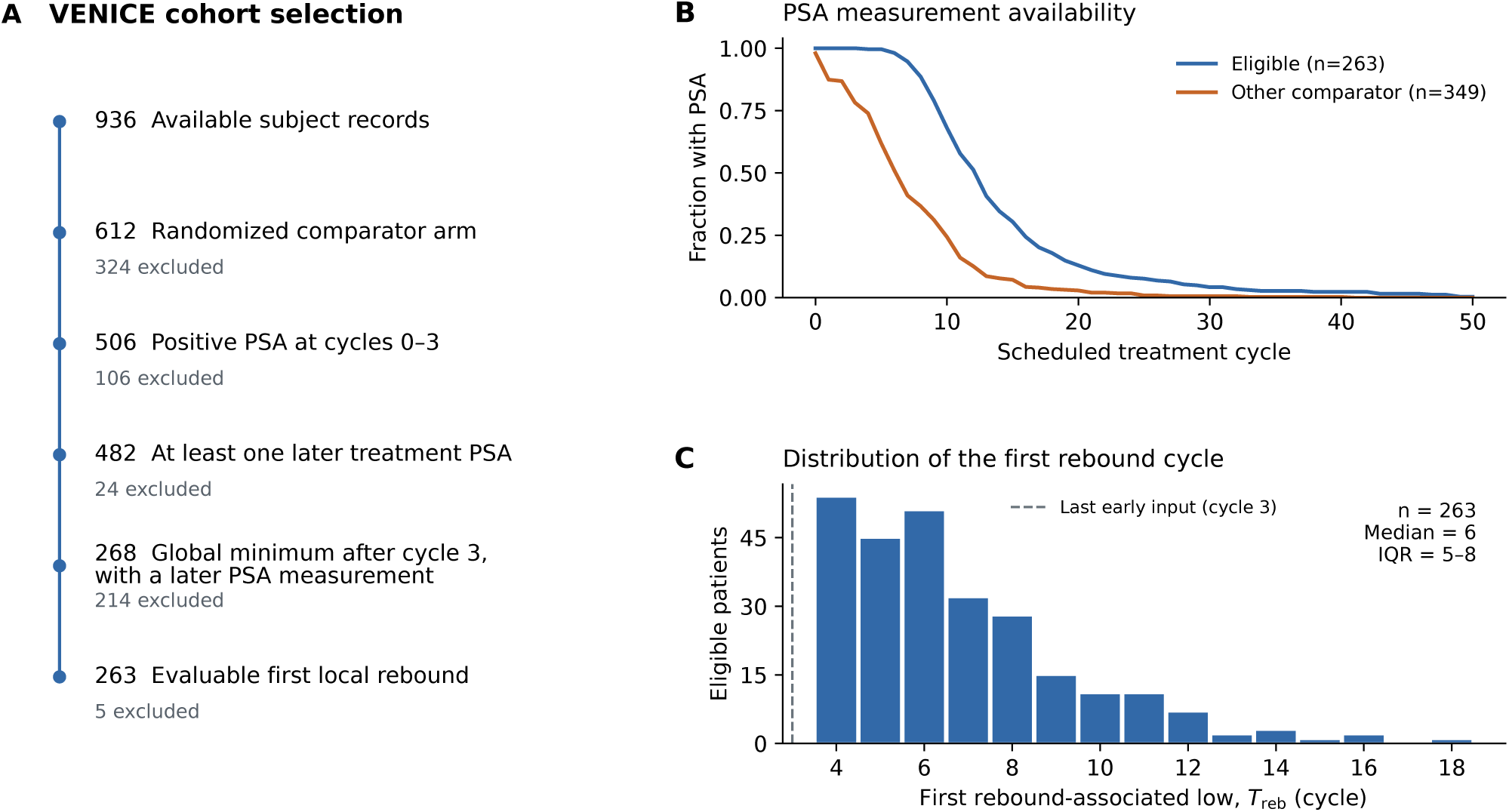
VENICE patient selection and PSA follow-up. (A) Historical eligibility steps leading to 263 patients with an observed *T*_reb_. The additional restrictions for the 90-patient ABC/GP analysis and the later 231-patient cohort are summarized in Figure S27. (B) PSA availability by scheduled treatment cycle among the 263 eligible patients and the other 349 comparator-arm patients. (C) Distribution of *T*_reb_ in the 263 evaluable patients.

Given the limited accuracy of forecasts from four early PSA measurements, we first asked how well the decline and regrowth seen in simulations described patients’ complete PSA histories. We fitted biexponential curves to the VENICE histories and found a median root mean squared error of 0.070 on the log_10_-relative PSA scale (Figure S7B). Even when the fitted minimum (*T*_fit_) fell within follow-up, its timing could differ from the first observed rebound-associated low (*T*_reb_). The mean absolute difference was 2.40 cycles among the 221 patients who met this criterion (Figure S7A). When we used only the early PSA measurements, they constrained the decline rate more tightly than either the initial weight or the growth rate of the growing component (Figure S8).

We then used the curves fitted to the 184 VENICE training patients to guide a second library of 2,000 simulations (Methods). We evaluated ABC forecasts from this library in 47 held-out VENICE patients and tested how well they transferred to 181 MAINSAIL patients. Adding fluctuations sampled from training-fit residuals lowered ABC estimation error in the VENICE test set from 2.76 to 2.19 cycles when using four PSA measurements, close to the training-median error of 2.17 cycles (Figure S22).

We then evaluated our prediction accuracy when using between two and six scans in the same 28 VENICE and 94 MAINSAIL test patients who had PSA measurements through cycle 5 and for whom *T*_reb_ *>* 5. ABC error did not decrease consistently with each additional measurement (see Figure S23A for VENICE). At six scans, MAE was 2.52 cycles in VENICE and 1.82 in MAINSAIL, compared with 2.57 and 1.77 when using the median of the training set as our prediction for all patients. Using the same six scans, the GP correction reduced MAE to 2.40 cycles in VENICE and 1.55 in MAINSAIL (Figure S10A,B). Both errors were lower than those of the fixed cycle 6 forecast. Among VENICE training patients whose rebound was still unconfirmed at cycle 5, however, the median rebound cycle was 7. Predicting cycle 7 for all test patients gave lower errors in both cohorts (2.21 cycles in VENICE and 1.45 in MAINSAIL). Clinical cross-trial comparisons are shown in Figure S5. Changing the target to the observed global PSA minimum did not improve ABC relative to the corresponding training median in either trial (28 VENICE and 72 MAINSAIL patients; Figure S26).

### 3.6 Early PSA measurements distinguish early from late rebound with modest accuracy

We next asked whether the same early PSA measurements could distinguish early from late rebound. For patients whose rebound was still ahead at cycle 5, the cycle 8 cutoff asked whether rebound would occur within the next three treatment cycles. Of the 28 held-out VENICE patients with complete PSA measurements through cycle 5 and *T*_reb_ *>* 5, 19 rebounded by cycle 8 and nine rebounded later. ABC achieved an area under the receiver operating characteristic curve (AUROC) of 0.632 (95% patient-bootstrap interval 0.364–0.884), compared with 0.579 (0.354–0.800) for a logistic model trained on VENICE PSA (Figure 7A). At the probability threshold selected within the simulation library, ABC correctly classified 15 of the 19 early and five of the nine late rebounds.

**Figure 7:**
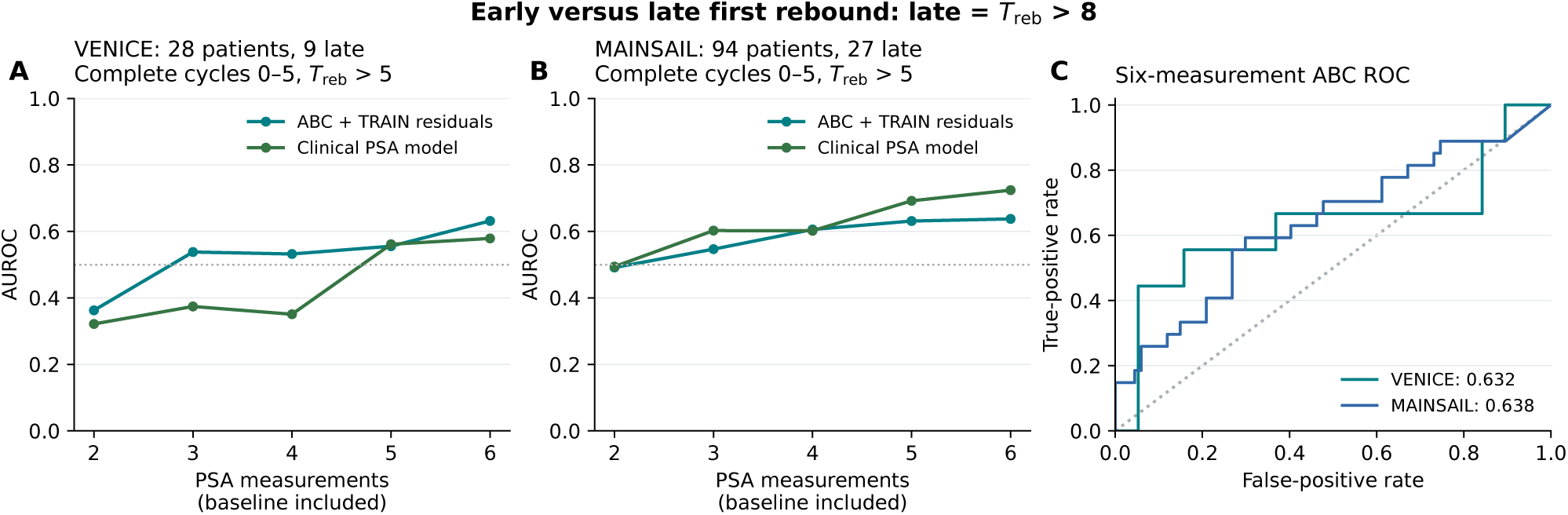
Distinguishing early from late PSA rebound. (A,B) AUROC for simulation-based ABC and VENICE-trained clinical logistic regression with two through six PSA measurements, including baseline. Each curve uses the same patients at every measurement count (28 VENICE, 94 MAINSAIL). Late rebound was defined as *T*_reb_ *>* 8. (C) Six-measurement ABC receiver operating characteristic curves.

Applying the same six-reading predictors to 94 MAINSAIL patients gave an ABC AUROC of 0.638 (95% interval 0.500–0.762; Figure 7B,C). The VENICE-trained logistic model achieved an AUROC of 0.724 (0.604–0.832), showing that early PSA trajectories carried information about relative rebound timing that transferred between trials (Figure S6B). We note that estimates in the smaller VENICE test set were less precise, so it is unclear whether accuracy differed meaningfully between these two sets. We also experimented with changing our threshold for early/late progression, finding that this altered both class balance and discrimination, but across all cutoffs accuracy in the MAINSAIL test data was more consistent and was always higher than random guessing (Figure S24; Table S3).

We also tested whether more training patients or baseline clinical information improved the PSA classifier. In MAINSAIL, mean AUROC increased from 0.665 with 45 training patients to 0.724 with all 182 eligible VENICE training patients; performance in held-out VENICE showed no consistent increase (Figure S16). Adding baseline clinical and laboratory variables, evaluated in VENICE alone, yielded no observable benefit (AUROC of 0.567 versus 0.579 for PSA alone; Figure S15).

### 3.7 Continually updating forecasts following each cycle

As noted above, it was often the case that many regrowth patterns were compatible with a patient’s early PSA trajectory. We used the biexponential fits to the complete PSA trajectories on the VENICE training set to represent those possibilities, weighting each candidate curve by its agreement with a focal test patient’s available measurements (Methods). Among the same 28 VENICE and 94 MAINSAIL patients with six readings before rebound, these empirical-Bayes forecasts did not improve on the training median (Figure S13). Preserving the fitted *q*–*g* association also gave no consistent advantage over the shuffled prior (Figure S14).

We then updated the same predictor at every available visit in the 47 held-out VENICE and 181 MAINSAIL patients, beginning with the fourth PSA reading and scoring forecasts made at time points before reaching *T*_reb_. With equal weight per patient, MAE was 1.77 cycles in VENICE and 1.37 in MAINSAIL, compared with 2.17 and 1.69 for the fixed training-median forecast. Updating the median using training patients whose rebound was still unconfirmed gave errors of 1.63 and 1.35 cycles. Thus, it appears that much, if not all, of the improvement of this approach over a fixed forecast is obtainable from simply conditioning on the patient have reached the current treatment cycle without observed progression (Figure S25; Table S4).

We separately asked whether the current visit was already near the rebound. A robust Kalman filter estimated a smoothed PSA trend using only measurements available at each visit. Only the closeness of the PSA slope to zero received a positive coefficient (0.70) in the fitted classifier. The coefficients for changes in slope over one and two visit intervals were both zero. We first scored predictions from the fourth PSA measurement through the visit at *T*_reb_. At those visits, the PSA and elapsed-time classifiers had AUROCs of 0.618 and 0.587 in VENICE and 0.591 and 0.654 in MAINSAIL, respectively (Figure S17A,B). Neither classifier performed better in both trials.

We then repeated the comparison with one more visit per patient. For example, if PSA reached its low at cycle 8 and rose at cycle 9, the first analysis scored predictions through cycle 8. The second analysis also scored the prediction made at cycle 9, when the rise was already visible. Including the confirming visit changed the AUROC difference between the classifiers by less than 0.01 in each trial (Figure S17C).

### 3.8 Early resistance measurements improved the ranking of simulated nadir times

Because PSA reflects the aggregate tumor burden regardless of its resistance status, we asked what additional timing information would be available if resistance composition could be observed directly. We used a separate set of simulations designed to produce a wider range of responses to drug 1, including more irregular declines and rebounds than those seen in the original 80 simulated patients. We sampled each trajectory on a visit schedule drawn from the VENICE data. Of 1,024 trajectories, 87 reached their global minimum among the sampled visits after cycle 3. In these 87 trajectories, ABC forecasts based on the first four cycles tended to rank earlier and later nadirs in the wrong order (Spearman’s *ρ* = *−*0.227). Mean absolute error was 3.03 cycles, compared with 2.71 cycles for the training-fold median. We calculated *ρ* after pooling held-out predictions from five folds. Assigning each trajectory its training fold’s median also yielded a negative pooled correlation (*ρ* = *−*0.131), even though every trajectory in a given fold received the same prediction. Differences between folds can therefore contribute to the negative correlation.

Adding the fraction of cells carrying drug 1 resistance mutations at those same observations increased *ρ* to 0.368. Adding features derived from estimated sensitive-cell decline and resistant-cell growth further increased it to 0.549 and reduced mean absolute error to 2.37 cycles (Figure S19; resistance-history analysis details). These comparisons used the same trajectories and validation folds, showing that early resistance composition helped distinguish later outcomes that were difficult to rank from total population counts alone. Thus, assays that detect resistance in the cancer cell population could potentially improve decision making about treatment timing.

### 3.9 Observation noise weakens forecasting, but incorporating multiple signals recovers part of the loss

As demonstrated above, we can obtain accurate predictions of *t*_min_ in simulations where the cancer cell population size is measured directly and accurately, and the noise inherent in clinical measurements may be in part responsible for the poor estimation accuracy in prostate cancer patients. To more directly assess the extent to which measurement error alone could impact our predictions, we returned to the 80 simulated patients and observed the same population trajectory through one or more biomarkers with Gaussian noise (Figure 8A). With a noise level of *σ* = 0.10, the mean absolute error in predicting the nadir rose from 0.883 cycles with exact counts to 1.72 cycles with one biomarker. Averaging two or three independent biomarkers reduced this error to 1.60 or 1.52 cycles. Mean extinction probability across the 80 patients followed the same pattern. It was 0.704 with exact counts and 0.609, 0.623, and 0.630 with one, two, and three noisy biomarkers, respectively (Figure 8B,C).

**Figure 8:**
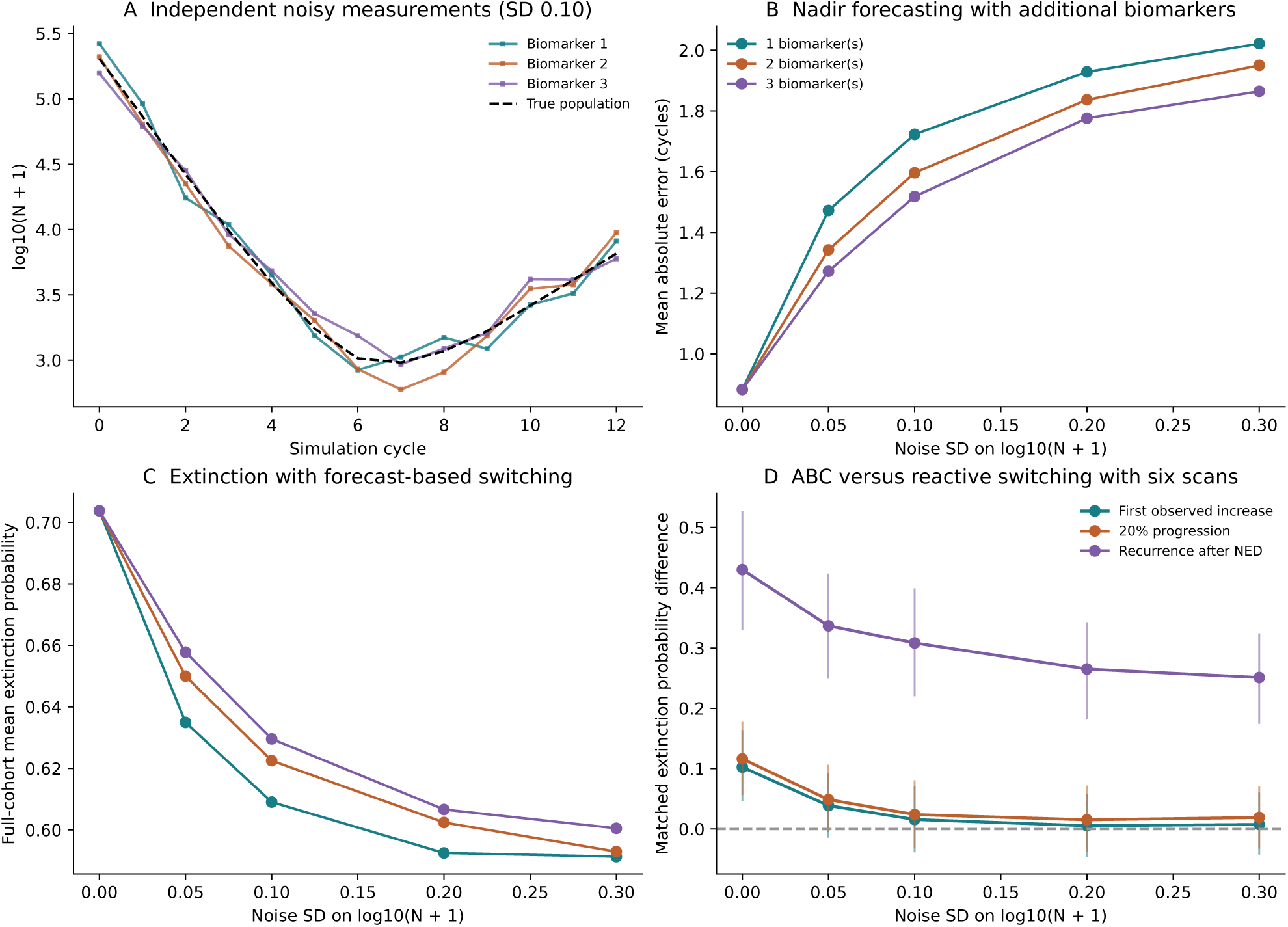
Independent noisy measurements recover some of the timing information lost to observation error. (A) Three noisy measurements of one *in silico* patient’s tumor burden at each displayed cycle (0–12) at *σ* = 0.10, with the true trajectory dashed. (B) Nadir prediction error and (C) mean estimated extinction probability using ABC with one, two, or three biomarkers, evaluated in all 80 simulated patients. The early measurements are taken at cycles 0–3 and averaged on the log_10_(*N* + 1) scale. (D) Mean extinction probability under ABC minus that under each reactive rule on the six-scan schedule at cycles 0, 4, 8, 12, 16, and 19, computed in the same patient–realization pairs that triggered the reactive switch. In this panel, all strategies use one biomarker. The 95% intervals resample patients with all their noise realizations.

With a single noisy biomarker at this error level, the advantage of predicting a switch over the reactive monitoring strategies of switching at the first observed nominal increase or switching after observing 20% progression past the previous minimum was small. Both rules were triggered in all 8,000 patient-noise realization pairs on the six-scan schedule (Figure S21). Detection frequencies and switch delays across noise levels are shown in Figure 5C,D. Mean extinction probabilities were 0.593 under the first-increase rule and 0.585 under the 20% progression rule, compared with 0.609 for ABC. The paired differences were 0.016 (95% interval [*−*0.039, 0.071]) and 0.024 ([*−*0.032, 0.080]), respectively.

The advantage of predictive switching versus reactive monitoring in the NED-recurrence scenario, on the other hand, remained considerable in the presence of measurement noise. Recall that the NED-recurrence switch rule still required an observed fall below the detection threshold of 10,000 and a later rise above this threshold. Among the 6,082 patient-noise realization pairs that met both criteria (Figure S21), mean extinction probability was 0.353 with reactive switching and 0.662 when ABC chose the switch time, a paired gain of 0.308 (95% interval [0.220, 0.399]; Figure 8D). Thus in our simulations, measurement error eroded the advantage of ABC when a small rise was sufficient to trigger a switch. However, when regrowth had to cross the detection threshold, the cost of waiting for that is so high that predictive switching on noisy data remains far superior.

## 4 Discussion

Resistance to therapeutics limits most cancer treatments and managing the emergence of resistance to primary and secondary therapies is critical to improving patient outcomes. Motivated by evolutionary theory, extinction therapy proposes that switching to a second line therapy, a second “strike”, while the residual population of cancer cells is small and vulnerable increases the likelihood for both remission and cure. Recognizing that a patient is in the optimal window—which previous modeling studies show is near the population nadir (Gatenby et al., 2019; Patil et al., 2026; Dabi et al., 2026)—for a switch before that window closes is challenging in principle and practice. Standard reactive monitoring, for instance, can only identify the nadir after regrowth has already been underway for some time, and that is often too late. For extinction therapy to be successful, we need to understand how well the nadir can be detected, or ideally predicted in advance, and how effective a treatment switch near that nadir would be. Here we addressed these questions using *in silico* modeling of different treatment regimes, development of an ABC-based approach to predict the nadir, followed by contrasting the outcomes of predictive vs reactive monitoring. We also experiment with predicting the nadir in empirical data from the VENICE and MAINSAIL mCRPC trials (Tannock et al., 2013; Petrylak et al., 2015). Practically, our analysis suggests that early, frequent measurements of tumor size or other proxies of cancer cell population size can help predict the best moment to switch treatments. However, noisy clinical biomarkers like PSA lose that predictive power, which means that making extinction therapy work in patients demands more or better measurements, especially ones that track resistant cells directly.

### 4.1 The optimal timing of the second strike

Following Dabi et al. (2026), we extended our *in silico* patient model and assessed how the timing of the switch changes the chance of driving the tumor extinct by replaying each patient’s pre-switch history and switching to a second drug at different times. As shown in Figure 2B, the optimal target in our model is on average slightly after the time at which the population reaches its nadir (*t*_min_) during treatment before progressing. However, there is considerable variability across *in silico* patients (Figure 2C), perhaps as a result of the stochastic forces of mutation and genetic drift both before and during treatment with the first drug. Indeed, Dabi et al. showed that, in those cases where pre-existing resistance to drug 2 is present at *t*_min_, continuing to treat with drug 1 can remove this standing variation even though the cancer is growing; in such cases the optimal time to switch to drug 2 is slightly after the nadir (Dabi et al., 2026). However, Patil et al. (2026) also recently showed that in some cases the expected optimal timing of the switch is slightly before *t*_min_, depending on the relative effectiveness of the two drugs and the cost of drug-resistance mutations. Although it is not yet clear whether we should expect the optimum switch time to be slightly before, exactly at, or slightly after *t*_min_, it appears quite likely that the optimal time will generally be near *t*_min_. These modeling results are also consistent with experimental evolutionary rescue experiments in yeast conducted by Bell and Gonzalez (Bell and Gonzalez, 2009), who showed that rescue is far less likely in populations that are smaller when the selective pressure is introduced. Thus, evolutionary studies suggest that predicting *t*_min_ should enable more optimal timing of the switch from first- to second-line therapeutics.

### 4.2 Early scans of tumor burden can be used to predict the nadir, but accuracy suffers when measurements are noisy

An advantage of the the first-strike–second-strike extinction therapy framework is that it modifies standard clinical practice only by altering the timing of the second strike according to a concrete measurement/prediction target: rather than the typical reactive monitoring strategy of waiting clear evidence of progression after the first treatment, we instead seek to predict when the residual population will be most vulnerable to the second strike (Gatenby et al., 2019, 2020). As argued above, this will typically be near *t*_min_. Therefore, we developed an ABC estimator for predicting when the population should be at its nadir when given some number and dispersion of “scans” estimating tumor population size. Using our simulation model, we showed that this ABC approach can be used to predict *t*_min_ when informed by several well-timed, accurate scans prior to the nadir. This result has practical implications as it suggests that with frequent and accurate assays for tumor size, the second strike can be well timed and patient outcome improved. Further, the number of needed scans need not be much greater than performed under standard clinical practice. The difference is the timing: rather than spaced evenly over wide intervals (e.g. several months), these scans would be performed in relatively rapid succession to predict when the cancer’s decline under the first treatment is likely to level off and eventually transition to growth.

We again used our simulated *in silico* patients to evaluate the effectiveness of our approach of administering the second strike at our ABC model’s prediction of *t*_min_ in comparison to two different scenarios of reactive monitoring (Figure 5). The first scenario mimics monitoring for progression following a partial response during the first treatment (the switch occurs once the cancer exhibits 20% growth relative to its previous minimum), and the other scenario models recurrence following complete remission (the switch occurs once the cancer rises above a detection threshold that it had previously dropped below during treatment). The benefits of the ABC-predictive approach were most pronounced in the complete remission scenario: when we wait for a scan to observe that the cancer cell population to rise back above the detection threshold before administering the second strike, the tumor has often grown considerably from its nadir (e.g. Figure 5A). Using the ABC prediction, timing the switch in these patients is closer the optimum. Our simulations showed that tumor extinction probability was 0.34 with reactive switching versus 0.77 when switching at the ABC-predicted nadir, a gain of 0.43 (95% CI 0.33–0.53). The ABC-predictive strategy also obtained a higher extinction probability than the reactive monitoring strategy of waiting for 20% progression, although this difference was not as large.

The dramatic improvement observed for the predictive approach compared to waiting for observed recurrence after complete remission reveals two critical points. First, those *in silico* patients who fell below our detection threshold (*n* = 60) before later recurrence have a higher probability of cure than those patients who did not drop below our predefined detection threshold (*n* = 20) when the second strike was performed at the predicted value of *t*_min_. This is expected, because those cancers that have shrunk to smaller sizes should by definition be easier to eradicate, all else being equal. The second point is that the outcomes obtained by waiting for recurrence in these patients was especially poor (extinction probability of 34% for this strategy vs. 58.8% when using the 20% progression rule). If the overall trends from our modeling results hold for real patients, then these results suggest that those patients for which cure should be most feasible are the same patients that standard treatment practices are failing the most.

These simulations, of course, are idealizations based on a range of assumptions and parameters. Our ABC approach relies on these parameters to simulate a library of cases and then compares the case in question to the most similar cases in those libraries. Measurement noise potentially confounds this approach by either suggesting that there is continued decline when there is not or suggesting rebound when the population is still declining. As expected, ABC extinction probability declined with noise and its advantage over the 20% growth reactive monitoring strategy was greatly diminished, although its advantage in the remission-then-recurrence scenario remained large. Additional biomarkers, however, remedied some of that loss allowing for ABC approach to become more predictive of *t*_min_ and produce more optimal treatment switching. Together these results that it may be possible to improve targeting of the second strike by developing a regime of frequent monitoring using multiple assays of tumor trajectory. Moreover, we note that we did not include any noise in our ABC reference simulations. Including somewhat realistic degrees of measurement noise in the training simulations could potentially somewhat mitigate this issue.

### 4.3 The prospects for predicting *t*_min_ from patient data

To bring real world data to our approach, we mined empirical data from the VENICE and MAINSAIL phase III trials in metastatic castration-resistant prostate cancer. For the subjects in the comparator arm passing our criteria, we investigated how well empirical data matched our expectations for decline and regrowth of tumor cell populations. While in aggregate we see U-shaped trajectories of population size over time, individual responses were highly variable and appeared to exhibit sizeable fluctuations from visit to visit. Serial PSA values also vary within individuals without a prostate cancer diagnosis (Riehmann et al., 1993). In patients receiving docetaxel, an early rise can be transient (Sella et al., 2008). Conversely, radiographic progression occurred without a concurrent PSA rise in some men receiving enzalutamide (Bryce et al., 2017). These findings help explain why the first observed PSA low may be an imperfect guide to the tumor’s population nadir. Nevertheless, we deployed several approaches to predict when PSA would first bottom out and rise again. In short, none of these approaches performed well, which is perhaps unsurprising given the impact of measurement noise on our ABC predictions described above. Indeed, previous tumor-growth studies have shown that while models can fit completed trajectories well, forecasting is less accurate (Benzekry et al., 2014), and sparse observation can leave dynamical parameters weakly determined (Raue et al., 2009).

The impact of noise on our predictions can be understood by considering the information that a predictive model must use in order to estimate when the nadir will be reached before rebounding. Specifically, when an effective cancer treatment is administered, the overall trajectory of the tumor burden is initially dominated by the exponential decline of the population of cells that are sensitive to the drug. The presence of a small subpopulation of drug-resistant cells may begin to grow during this period, which will cause the decline to begin to level off. This leveling off is initially a very subtle trend that that could be largely obscured by measurement noise. We examined this point explicitly by modeling PSA trajectories as as biexponential model, where an initial fraction, *q*, of the cancer cell population is drug resistant and grows at rate *g*, and the remainder of the population shrinks at rate *d*. When fitting these models to the PSA trajectories from the VENICE and MAINSAIL trials, we found that PSA measurements taken early on during the course of treatment were narrowed our uncertainty around *d* far more than either *q* or *g*. This supports the notion that these measures may not provide a precise enough proxy of the cancer’s trajectory to detect the slight leveling off of exponential decline that must be observed to predict when the nadir will occur.

Our finding that incorporating multiple biomarkers from our simulated patients improved prediction of *t*_min_ in the presence of noise underscores the potential clinical benefit of identifying more biomarkers that can serve as independent proxies of disease burden during treatment. Circulating tumor DNA may prove useful for this. For example, Annala et al. (2021) used ctDNA to track changes in androgen-receptor alterations during sequential androgen-receptor pathway inhibition in mCRPC. Further, In the PADA-1 breast cancer trial, switching endocrine therapy when blood tests detected a new or rising *ESR1* mutation before clinical progression prolonged progression-free survival compared with continuing the original regimen (Bidard et al., 2022). Rather than merely measuring a proxy for tumor burden, these examples both seek to assess the prevalence of resistance. Such information could be especially valuable for timing a treatment switch, as we previously showed in simulations, that cells already resistant to the second drug have a strong impact on whether the second strike succeeds (Dabi et al., 2026).

### 4.4 Can course-grained prediction of progression timing improve outcomes?

Given these challenges and their effect on estimating the ideal time for a second strike, we shifted to a different but also useful question: could we classify early- vs. late-progressing patients. When performing this analysis on empirical, we found that our classifiers had discriminatory power that was modest but significantly better than chance (AUROC was typically 0.6–0.7, compared to 0.5 expected under a random classifier). Moreover, a classifier trained on patients from the VENICE cohort transferred reasonably well to the MAINSAIL data, suggesting that the pattern detected was robust to different patient population, sites, and measurement practices. Thus, although fine-scale prediction of *t*_min_ in real patient data was not possible with the data and methods used here, more course-scale prediction is already possible, and accuracy for both could improve with larger datasets.

While not as informative as precisely predicting *t*_min_, this coarse-grained prediction strategy could still help determine whether a treatment switch is likely to be needed soon. A prediction that a given patient is likely to experience progression soon could motivate performing the next scan or lab test sooner than initially planned, thereby decreasing the chance that progression/recurrence is not observed until long after *t*_min_. Such information may be especially vital for patients who have experienced complete remission but for whom recurrence is predicted to happen sooner, as our simulations suggest that regular but infrequent scans may result in the failure to detect recurrence until the cancer has been growing for a long period of time. This information could also be valuable for patient care in cases where the patient is suffering from strong side effects from the first treatment—if a switch predicted to be required soon anyway, then making that switch sooner may reduce patient suffering and potentially increase compliance with treatment.

We note that this coarse-scale classification strategy is not without clinical precedent. For example, in the TAXYNERGY clinical trial, mCRPC patients switched treatments if their PSA had fallen by less than 30% by cycle 4 (Antonarakis et al., 2017), and 46.7% of those patients then went on to experience *≥* 50% PSA reduction after this treatment switch. Evolutionary rescue models would predict that those patients experiencing a relatively small decline under the first treatment would reach *t*_min_ sooner. This treatment strategy is therefore somewhat similar in principle to our classification approach of using early scans to identify cases likely to experience early progression.

### 4.5 Future directions

Our analyses of both simulated and empirical data suggest that useful information about when the population nadir occurs can be detected and that a treatment switch near that nadir would be often beneficial. Our work, however, identified several questions yet explained or explored. First, as noted above, the modest displacement of the time of optimal switch after *t*_min_ deserves both theoretical and empirical investigation. Second, the timing of scans is likely to affect the accuracy of prediction. Assuming a limited number of scans can be performed, then performing them too close together and too soon will not yield enough signal to estimate *t*_min_, but performing them too far apart may result in the nadir being reached before enough data can be accumulated to make a prediction. Further work is required to determine the optimal strategy for scheduling scans early on during treatment. This may require analysis of more patient data from a variety of different types of cancer. One approach that warrants exploration is an adaptive schedule where the timing of the next scan is determined based on the most recent prediction of whether progression is likely to occur soon. The fact that we were able to train binary classifiers to distinguish between early- and late-progression cases with modest accuracy suggests that this approach may be viable. Third, more accurate predictions of *t*_min_ are required. Our simulations demonstrate the potential for improved treatment outcomes when switching treatments at the predicted nadir, but we were unable to accurately predict *t*_min_ in patient data. This could be addressed by identifying and incorporating more informative biomarkers into patient monitoring, accumulating more real training data of repeated scans or lab test results from patients of various cancers, and better predictive models with more informed priors on parameters. Our results suggest that exploring each of these different avenues could have the potential to result in improved patient care and outcomes even without developing new drugs or combinations thereof.

## Data and code availability

All simulation and analysis code required to reproduce the results of this paper are available at https://github.com/SchriderLab/extinctionTherapyTminPred. All data used from the VENICE and MAINSAIL clinical trials were obtained from https://data.projectdatasphere.org/, where they are available in de-identified form only.

## Acknowledgments

This publication is based on research using information obtained from www.projectdatasphere.org, which is maintained by Project Data Sphere. Neither Project Data Sphere nor the owner(s) of any information from the web site have contributed to, approved or are in any way responsible for the contents of this publication. DRS was supported by the National Institutes of Health under award number R35GM138286. CDJ was supported by the University Cancer Research Fund from the University of North Carolina at Chapel Hill.

## S1 Supplementary experiment inventory

Table S1 summarizes the historical early-PSA experiment and the subsequent common-*T*_reb_ reanalysis. The accompanying *Additional analysis details for reproducibility* describes cohort reconstruction, model fitting, and uncertainty estimation.

**Table S1:** Clinical experiment inventory. The initial transfer and clinically guided experiments used distinct reference libraries and evaluation designs. In the updated analyses, “fixed future-six” denotes complete cycles 0–5 with *T*_reb_ *>* 5, and the primary early/late classification uses *T*_reb_ *>* 8 as its positive class.

| Experiment | Question | Population and target | Evaluation |
|---|---|---|---|
| E01 | Reconstruct the historical cohort and target. | 612 comparator patients; 263 evaluable local-low targets. | Exact identities, target times and stage counts. |
| E02 | Assess original direct ABC transfer. | 90 supported/horizon-eligible patients; *T*<sub>reb</sub>. | Historical four-measurement predictions and reference-median comparator. |
| E03a–b | Assess historical clinical controls. | Ridge: 263; GP correction: the same 90 as E02. | Historical patient-held-out predictions; paired errors. |
| E04 | Describe complete trajectories and fitted-nadir agreement. | 263 fits; 231 retained, including 221 in-window fitted nadirs. | Descriptive *T*<sub>fit</sub> versus *T*<sub>reb</sub>, with all-parent and in-window summaries. |
| E05 | Construct TRAIN-guided simulation references. | 184 TRAIN fits; 2,000 attempted single-population simulations. | Joint-shape weights; clean and residual-perturbed observed *T*<sub>reb</sub> labels. |
| E06 | Forecast exact timing from increasing prefixes. | 47 held-out VENICE and 181 MAINSAIL patients; fixed future-six sets of 28 and 94. | Budgets 2–6; future-target and all-complete-input subsets; TRAIN/reference constants. |
| E06b–c | Assess predictor and reference-size controls. | Same common-*T*<sub>reb</sub> tasks as E06. | Discrepancy GP; XGBoost loss comparison; fixed-setting reference subsampling. |
| E07 | Classify early versus late observed rebound. | Same evaluation sets; *T*<sub>reb</sub> ≤ 8 versus *T*<sub>reb</sub> > 8. | Reference-tuned weighted/rejection ABC probabilities and thresholds. |
| E03c–d | Assess updated clinical cross-trial transfer. | VENICE TRAIN to MAINSAIL; MAINSAIL to VENICE TEST; separate MAINSAIL internal analysis. | Ridge/logistic models; source-trained constants; four/six inputs. |
| E08 | Update a clinical prior with early PSA. | Priors from 184 TRAIN patients; same held-out queries as E06. | Predictive *T*<sub>reb</sub> versus separately labeled latent-*T*<sub>fit</sub> proxy; conditional intervals. |
| E08b | Assess parameter dependence and early information. | Joint versus within-*d*-bin shuffled-*g* priors; TRAIN leave-one-patient-out diagnostic. | Paired timing/probability comparisons; transformed-parameter interval widths. |
| E09a–b | Assess baseline covariates and training size. | 182 training patients with six inputs. Training-size evaluation in 28 VENICE and 94 MAINSAIL patients; baseline-variable comparison in VENICE. | TRAIN-tuned logistic regression; 20 subsets per sub-full training fraction. |
| E07c | Test alternative early/late cutoffs. | Same 28 VENICE and 94 MAINSAIL patients. | Compare discrimination at cycles 6, 7, 8 and 9. |
| Global endpoint | Test the observed global PSA minimum as the timing target. | Six-input matched comparison in 28 VENICE and 72 MAINSAIL patients. | Retarget each predictor and compare with its own training median. |
| E11 | Assess sequential timing and local-window prediction. | 47 VENICE and 181 MAINSAIL patients with an eventual event. | Frozen TRAIN model; before-confirmation and inclusive scopes; patient-cluster bootstrap. |

## S2 Supplementary figures

**Figure S1:**
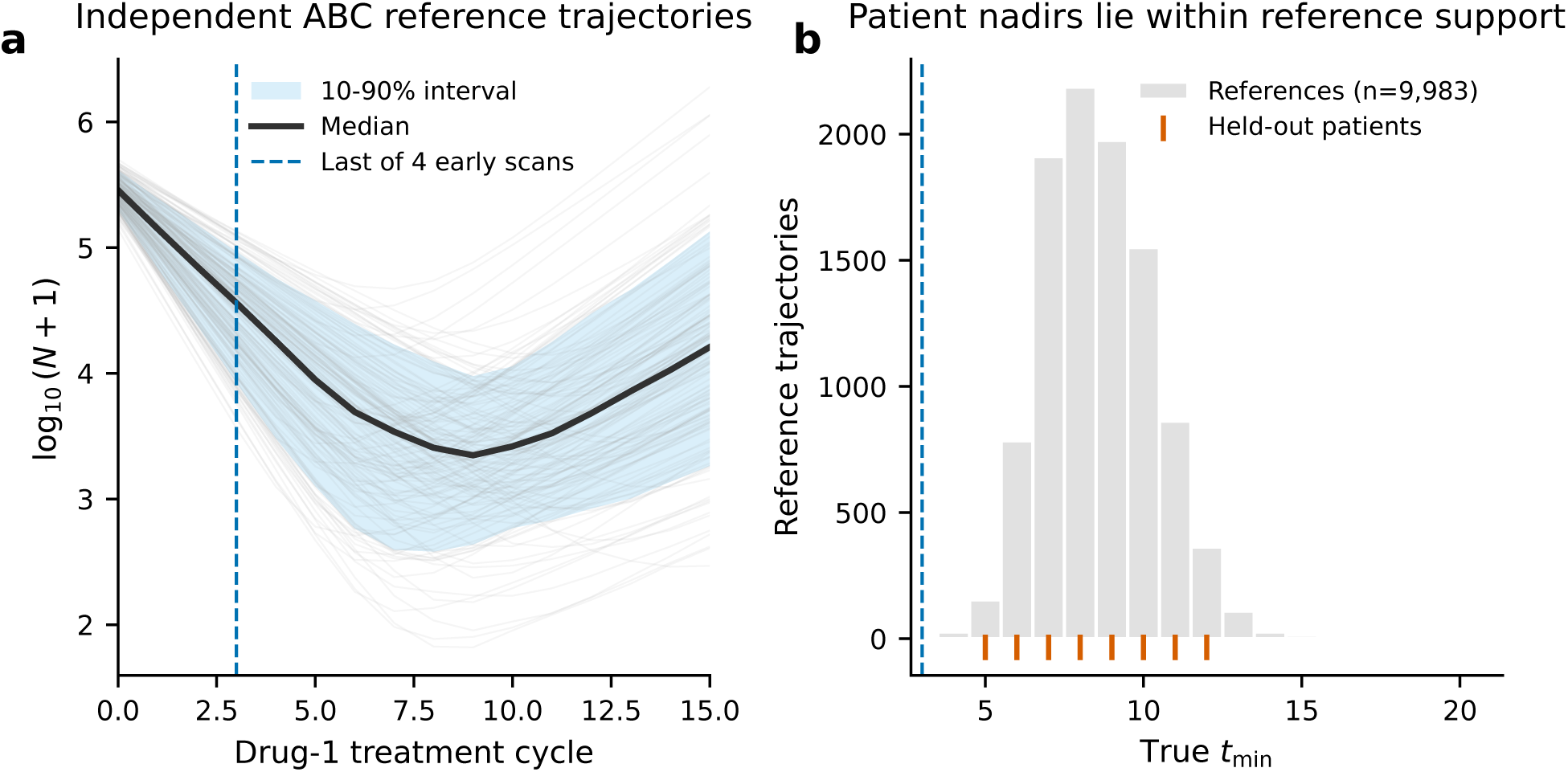
The reference simulations cover the range of nadir times in the 80 simulated test patients. (a) Gray lines show tumor cell counts under drug 1 for the 149 of 150 randomly selected reference trajectories recorded through cycle 15. The black line shows their median at each cycle and the shaded band spans the 10th to 90th percentiles. The vertical dashed line marks cycle 3, the last count used by approximate Bayesian computation (ABC). (b) The histogram shows when the population reached its minimum in each of the 9,983 eligible reference simulations. Orange ticks below the histogram mark the nadir times of the 80 test patients.

**Figure S2:**
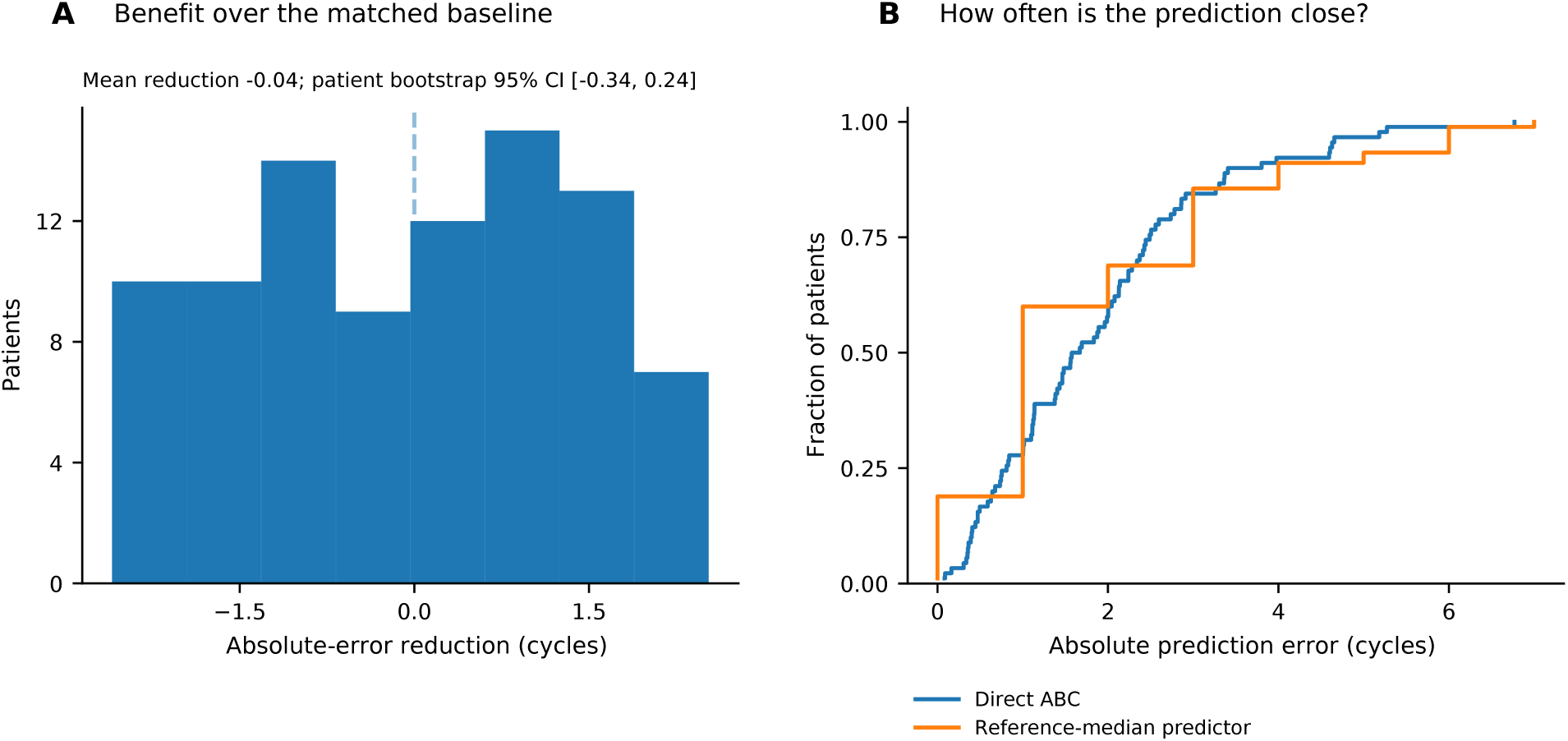
Predicting the first PSA rebound in VENICE by matching early PSA to simulations. ABC used PSA from baseline through cycle 3 to forecast *T*_reb_ in 90 VENICE patients whose early PSA responses were represented in the simulation library and whose rebound fell within cycles 4–12. Spearman’s *ρ* between the predicted and observed cycles was *−*0.01. (A) Distribution of the reduction in absolute error relative to predicting cycle 5, the median in the reference simulations. Positive values favor ABC. The 95% interval for the mean reduction was obtained by resampling patients. (B) Fraction of patients whose absolute prediction error was at or below each value, for each method.

**Figure S3:**
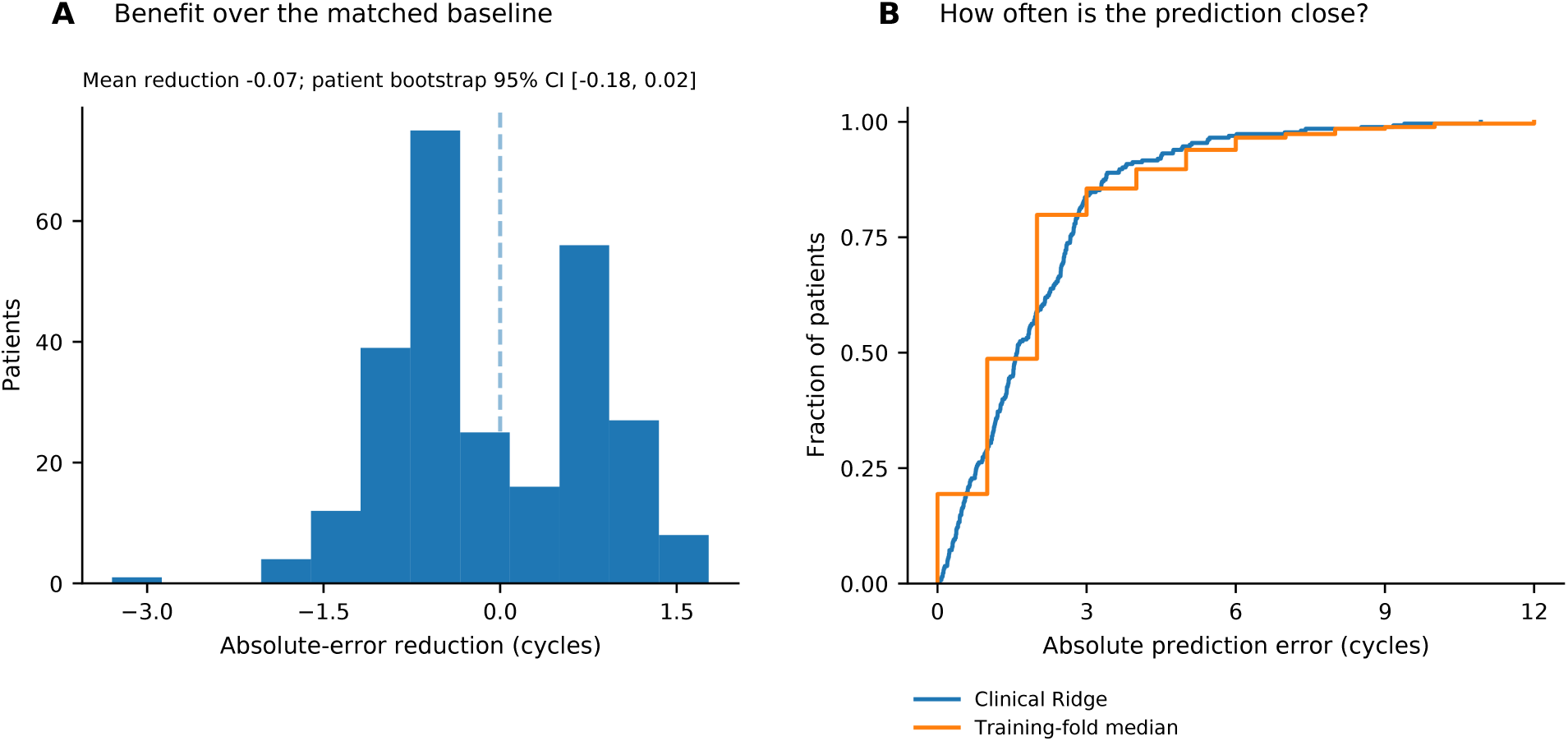
Predicting the first PSA rebound from clinical data alone. Ridge regression used PSA from baseline through cycle 3 to predict *T*_reb_ in 263 VENICE patients. Spearman’s *ρ* between the observed cycles and the mean held-out prediction for each patient was 0.19. (A) Distribution of the reduction in absolute error compared with predicting the median rebound cycle of the training patients in each fold. Positive values favor ridge regression. The 95% interval for the mean reduction was obtained by resampling patients with predictions held fixed. (B) Fraction of patients whose absolute prediction error was at or below each value for the two methods.

**Figure S4:**
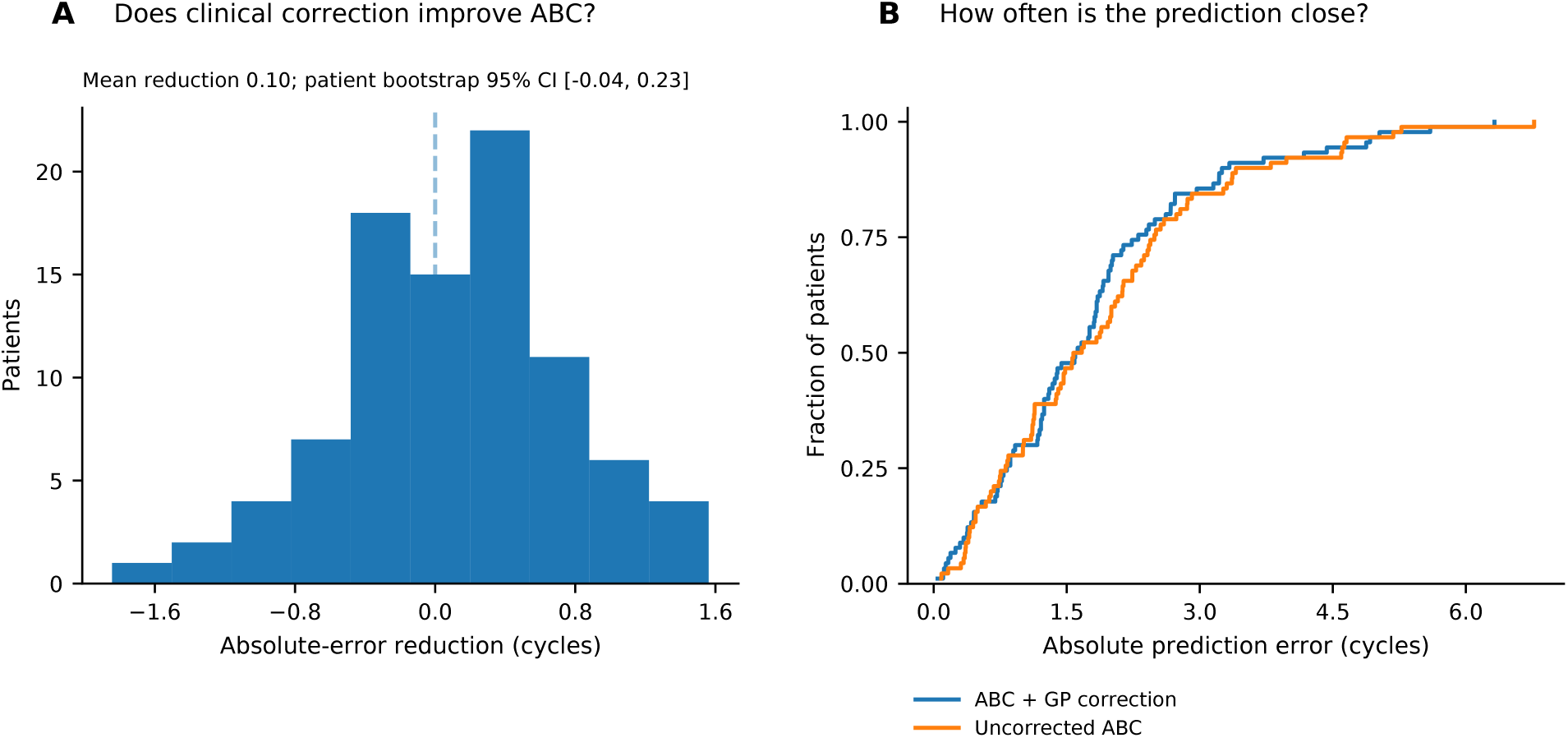
Correcting the simulation-based forecast using VENICE PSA data. A Gaussian process learned how ABC timing errors varied with early PSA and was evaluated by patient-level cross-validation in the same 90 patients as the original ABC forecast. Spearman’s *ρ* between the corrected predictions and observed cycles was 0.01. (A) Distribution of the reduction in absolute error after correction. The mean reduction was 0.10 cycles (95% patient-bootstrap interval [*−*0.04, 0.23]). (B) Fraction of patients predicted within a given number of cycles before and after correction.

**Figure S5:**
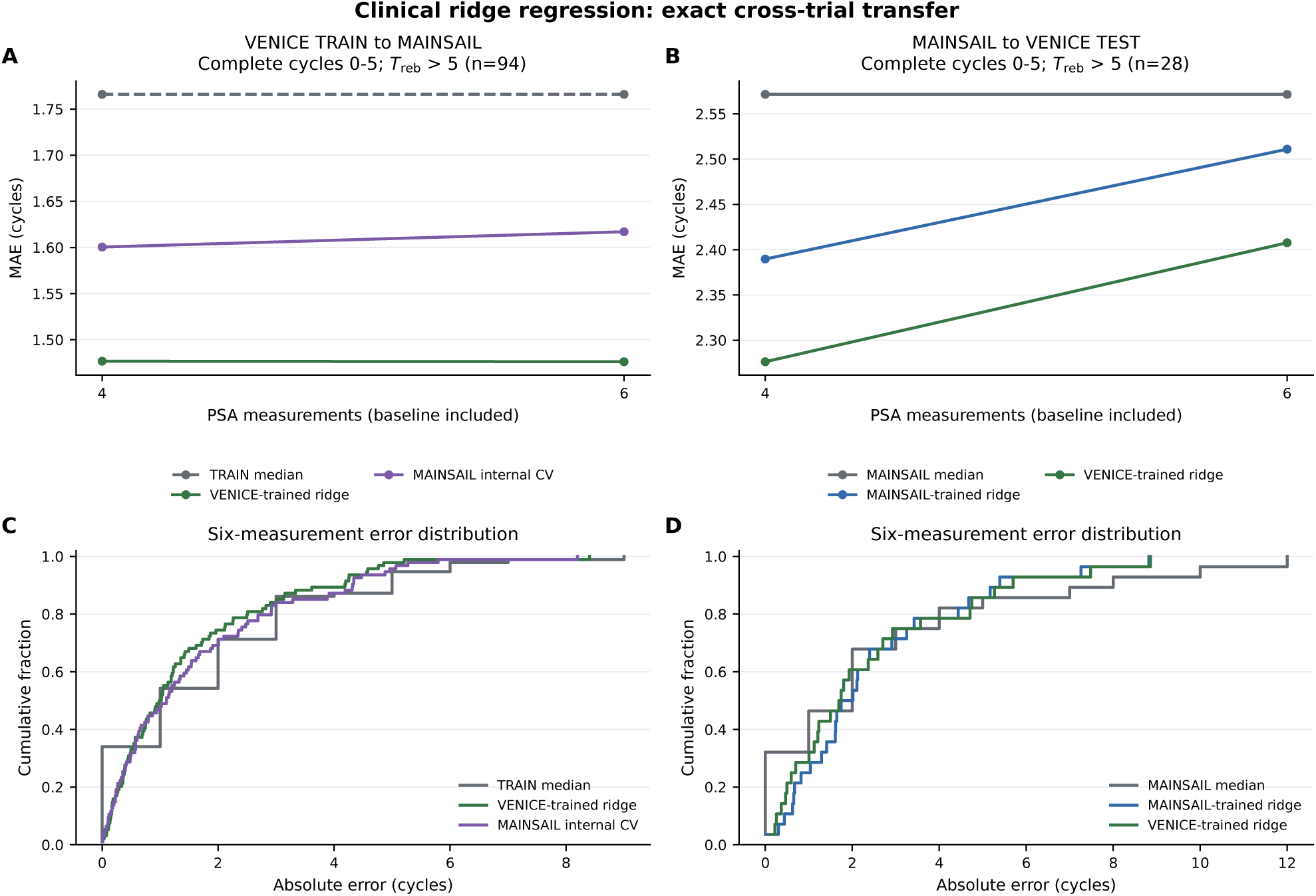
Rebound timing predicted by ridge regression across two clinical trials. (A) Mean absolute error in 94 MAINSAIL patients for a model trained in VENICE, the VENICE training median, and a model evaluated by five-fold cross-validation within MAINSAIL. (B) Mean absolute error in 28 held-out VENICE patients for the MAINSAIL-trained model, the MAINSAIL median, and the VENICE-trained model. Both panels compare forecasts from four and six PSA measurements, including baseline. Within each trial, both forecasts used the same patients, all of whom had readings through cycle 5 and a later *T*_reb_. (C,D) Fraction of MAINSAIL and VENICE patients, respectively, whose six-reading forecast was within the number of cycles on the horizontal axis.

**Figure S6:**
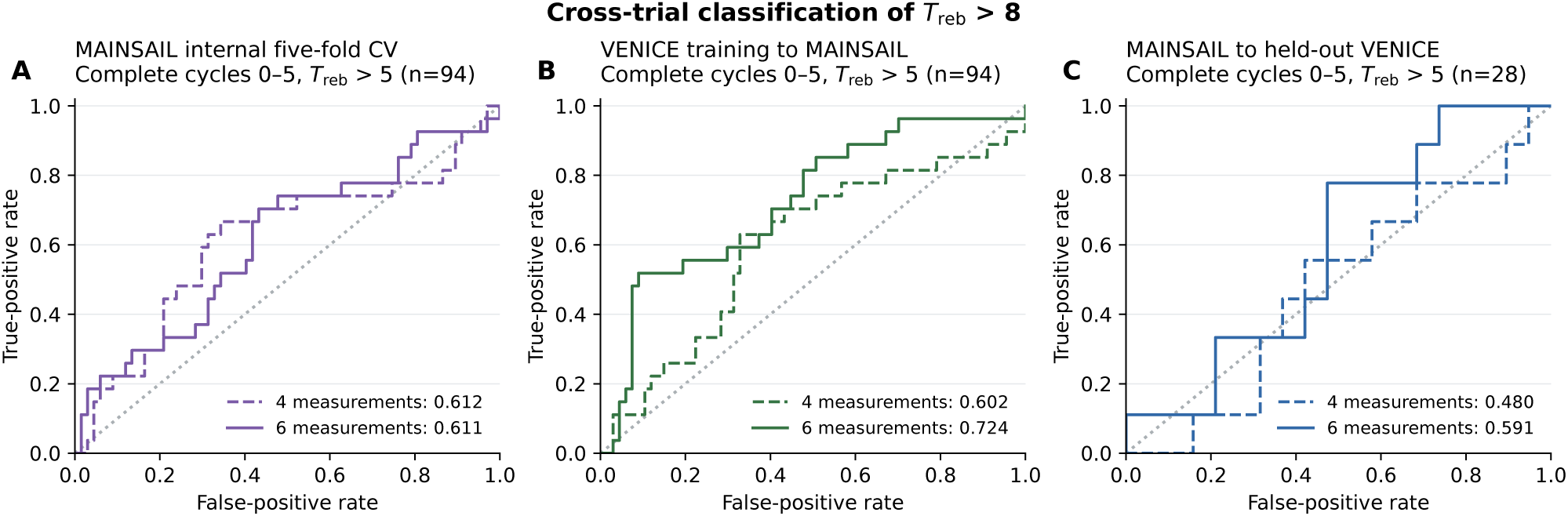
Can early PSA distinguish late rebound in a second trial? Logistic regression used the first four or six PSA measurements, including baseline, to predict whether rebound would occur after cycle 8. Both comparisons used patients with measurements through cycle 5 and a later rebound. (A) Receiver operating characteristic curves from five-fold cross-validation within MAINSAIL. (B,C) The same classifier trained in one trial and tested in the other, first from VENICE to MAINSAIL and then in the reverse direction. The evaluation included 94 MAINSAIL patients in A and B and 28 held-out VENICE patients in C.

**Figure S7:**
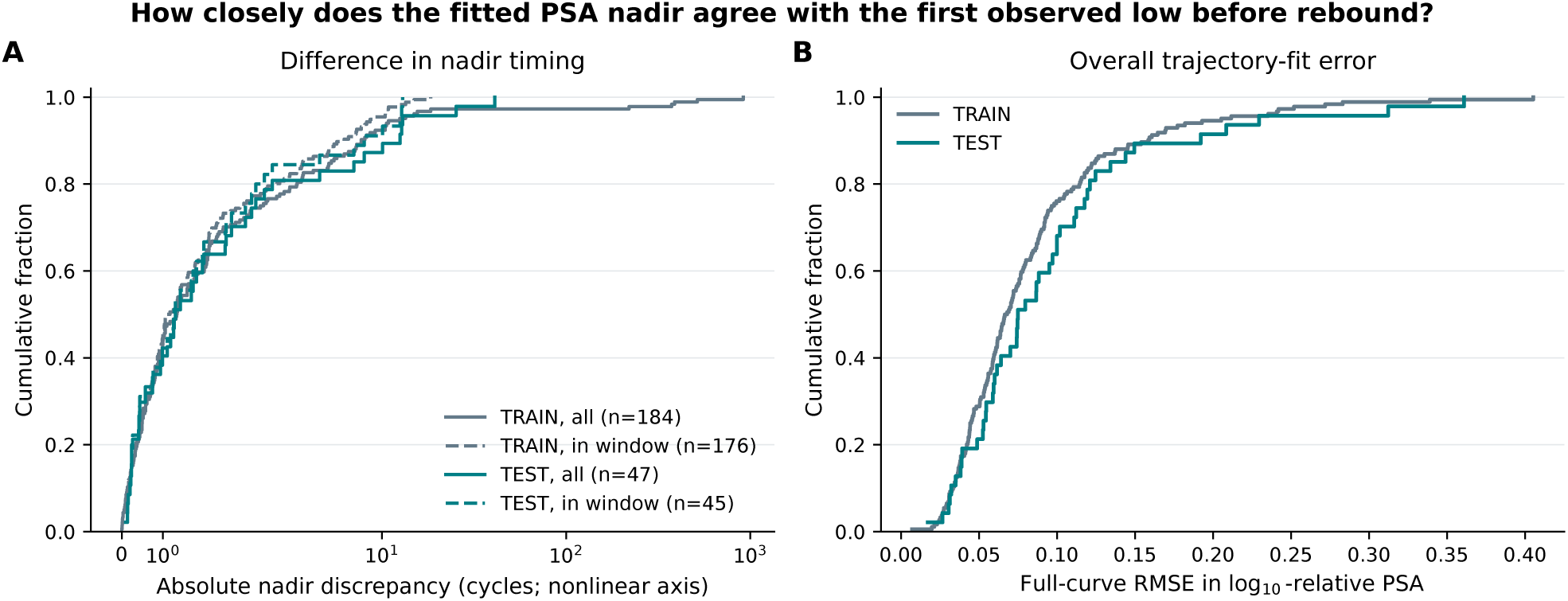
How closely does the fitted PSA minimum agree with the first observed rebound? (A) Cumulative fraction of VENICE patients whose fitted minimum (*T*_fit_) and first observed rebound-associated low (*T*_reb_) occurred within the number of cycles shown. Curves include all 184 training and 47 held-out patients and the subsets whose fitted minimum fell within follow-up (176 and 45, respectively). The horizontal axis compresses large differences to show the full range. (B) Cumulative distributions of the root mean squared error between observed and fitted log_10_-relative PSA over the complete history.

**Figure S8:**
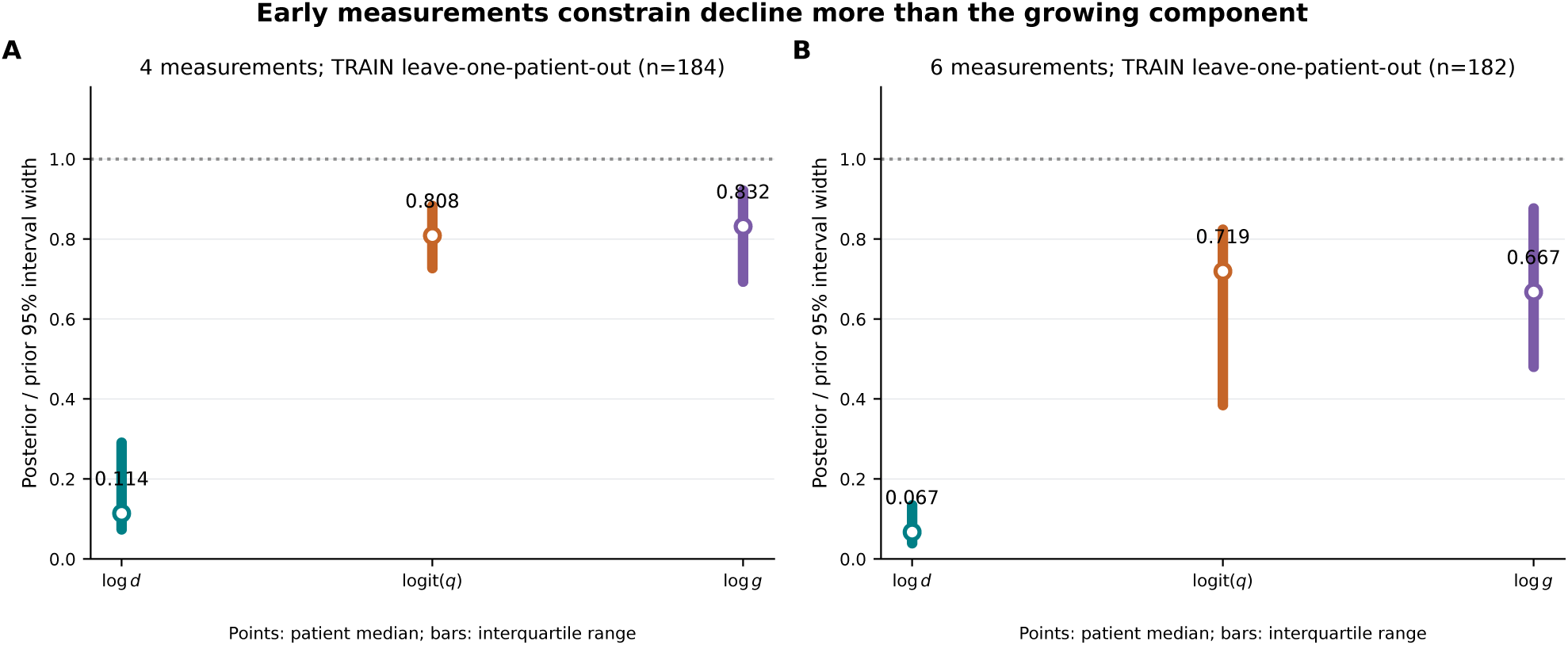
Early PSA measurements narrow estimates of the decline rate more than estimates of regrowth. For each VENICE training patient we compared the width of the 95% interval for each parameter before and after observing (A) four or (B) six PSA measurements, including baseline. Parameters are the decline rate *d*, the initial weight of the growing component *q*, and its growth rate *g*, on the transformed scales shown. A ratio of 1 means the interval width was unchanged. Points give median ratios and bars the interquartile range across patients with complete measurements (184 in A, 182 in B), including those who had already rebounded. Each patient’s prior and estimate of visit-to-visit variation came from the other training patients.

**Figure S9:**
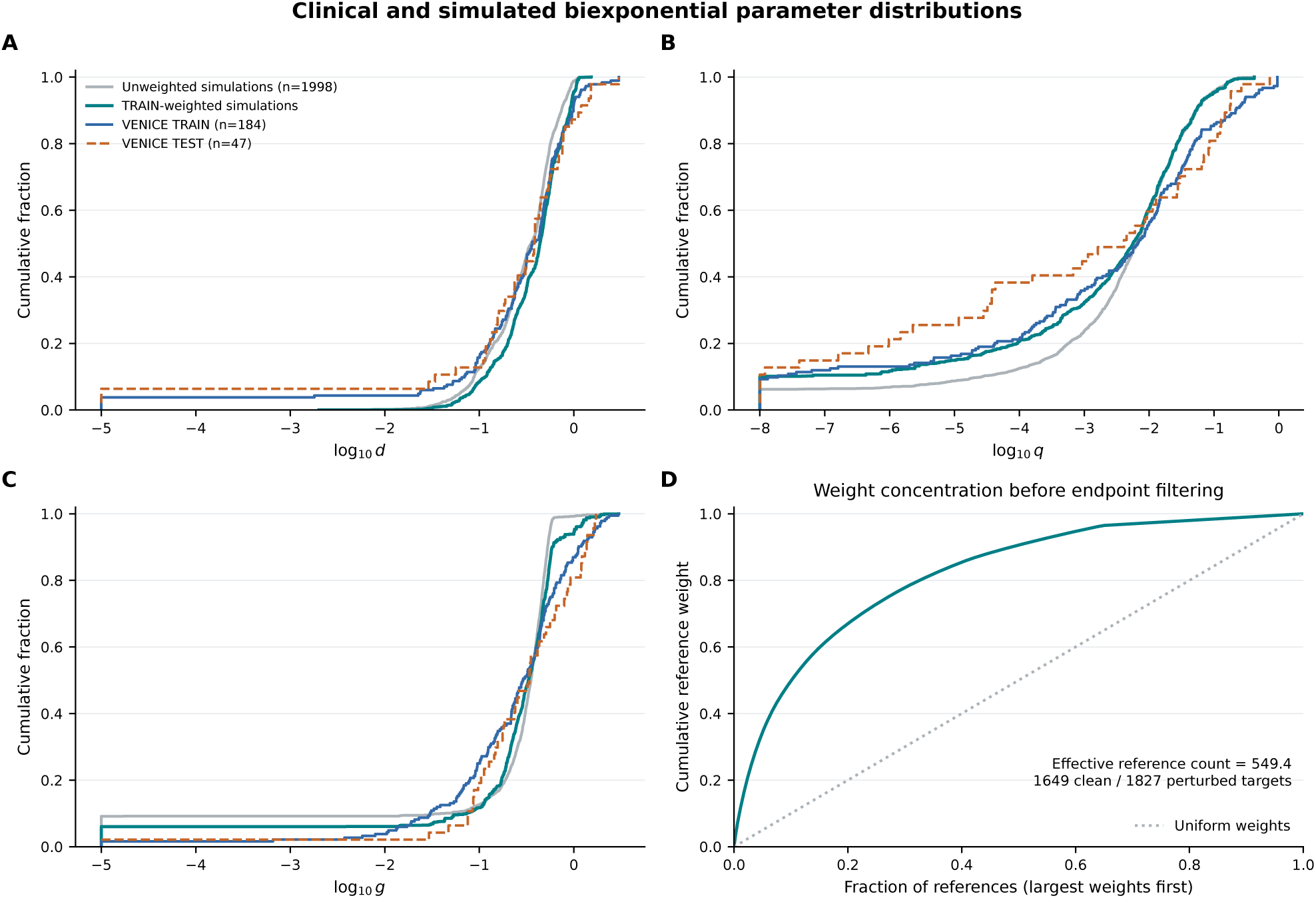
Using VENICE training histories to weight simulated treatment responses. (A–C) Cumulative distributions of the fitted decline rate *d*, initial weight of the growing component *q*, and growth rate *g* on a log_10_ scale. Curves show 1,998 simulations before and after weighting, alongside fits from 184 VENICE training patients and 47 held-out patients. Only training patients determined the weights. Each contributed an equal share of 90% of the total to the 25 simulations closest to their fitted parameters, with more weight going to closer matches. The remaining 10% was spread evenly across simulations. (D) Simulations are ordered from highest to lowest weight. The weights gave an effective sample size of 549 across the 1,998 simulations. A qualifying rebound could be identified in 1,649 simulated trajectories before adding PSA fluctuations and in 1,827 afterward.

**Figure S10:**
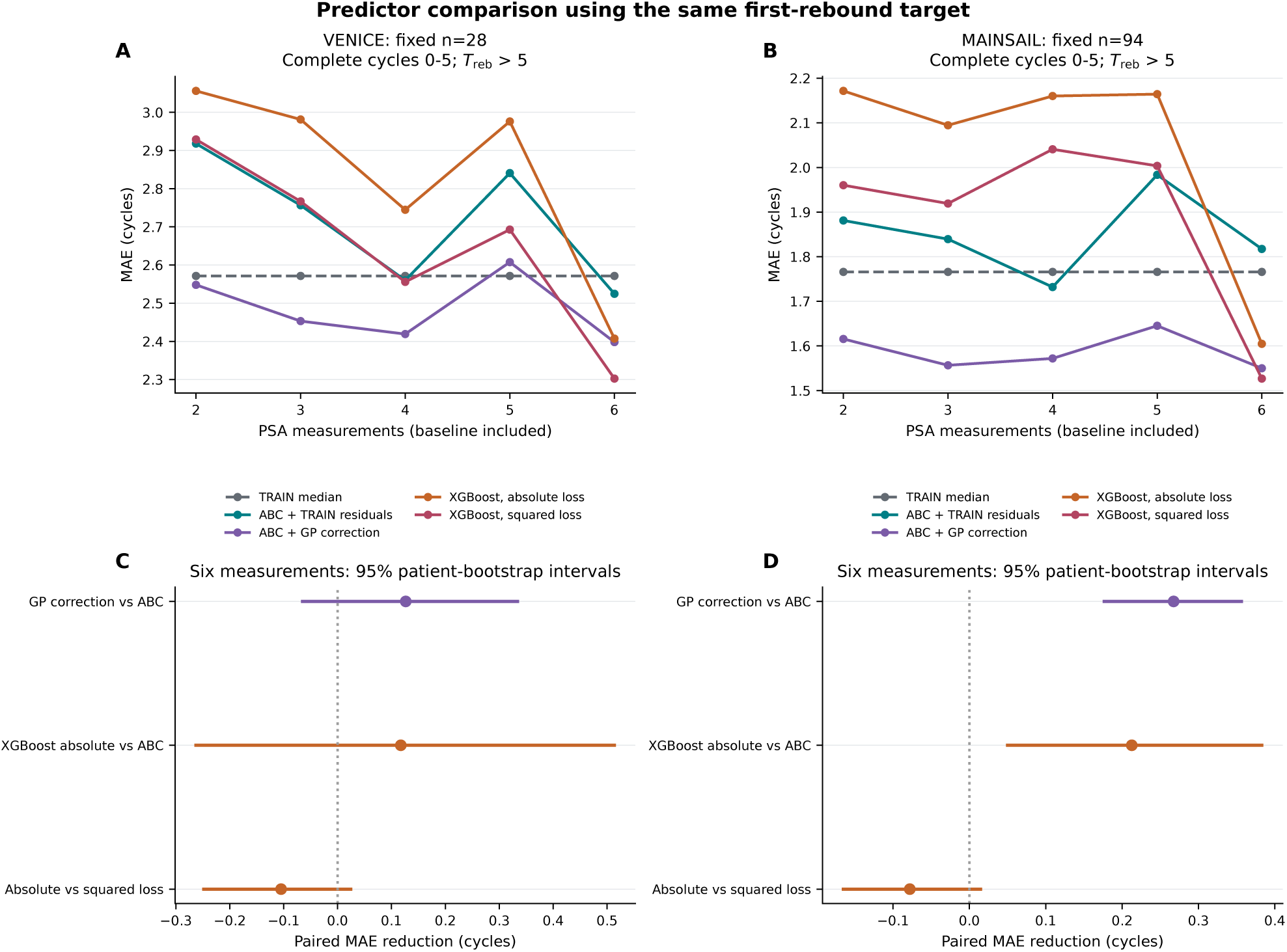
Forecasting the first PSA rebound with ABC and alternative predictors. (A,B) Mean absolute error in predicting *T*_reb_ from two to six PSA measurements, including baseline, in the same 28 held-out VENICE and 94 MAINSAIL patients. All had measurements through cycle 5 and rebounded later. We compared ABC using simulations with added PSA fluctuations, ABC with a Gaussian-process correction learned from VENICE, two simulation-trained XGBoost models using absolute or squared error, and the VENICE training median. (C,D) Differences in mean absolute error for the same patients with six measurements. Positive values give the reduction in error, in cycles, for the first model named on each row. Bars show 95% intervals obtained by resampling patients.

**Figure S11:**
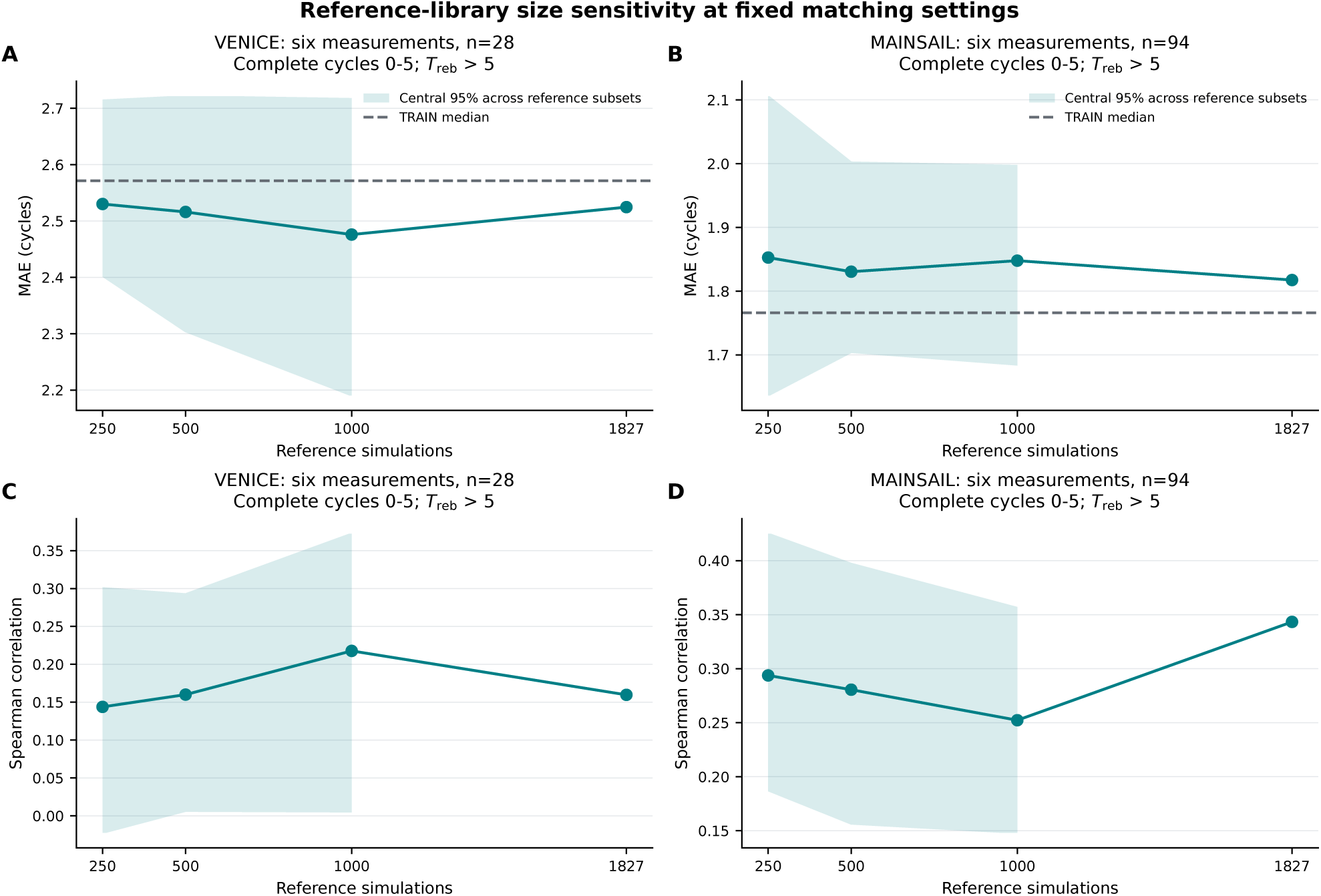
Does a larger simulation library improve ABC forecasts of the PSA rebound cycle? We forecast *T*_reb_ from six PSA readings in the same 28 held-out VENICE and 94 MAINSAIL patients, all of whom rebounded after cycle 5. We kept the ABC matching settings fixed and drew 20 random subsets at each library size (250, 500, or 1,000 simulations). Points show the mean across subsets and shading shows their central 95% range. The last point uses all 1,827 eligible simulations. (A,B) Mean absolute error in treatment cycles. Dashed lines give the error from predicting the VENICE training median for every patient. (C,D) Spearman correlation between predicted and observed rebound cycles.

**Figure S12:**
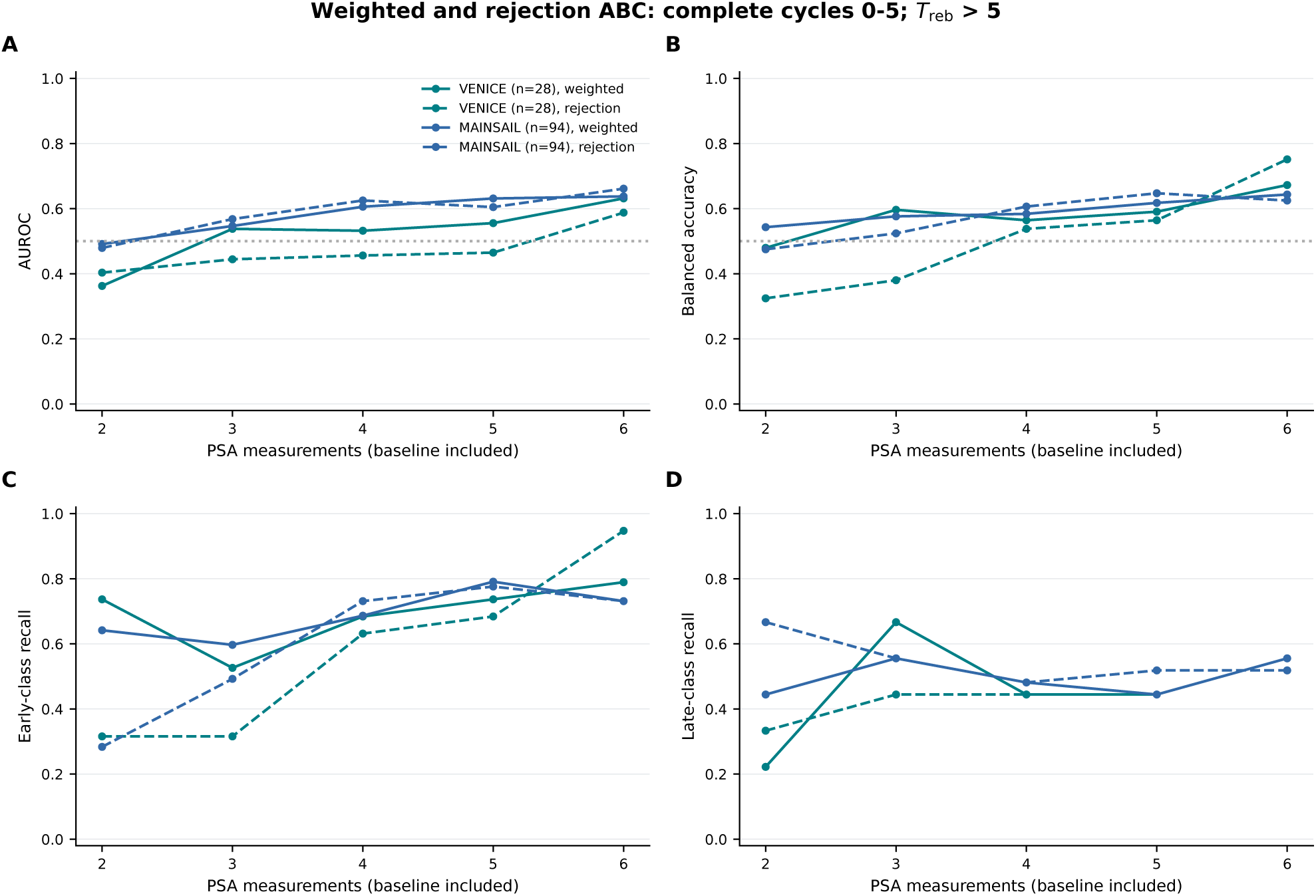
Classifying early and late rebound with weighted and unweighted simulation matches. Weighted ABC (solid lines) gives more weight to simulations that closely match the patient’s early PSA and to those that better represent the VENICE training trajectories. Rejection ABC (dashed lines) gives each accepted match equal weight. We selected matching settings and classification thresholds separately for each method using simulations. At each measurement count, including baseline, we evaluated the same 28 held-out VENICE and 94 MAINSAIL patients with *T*_reb_ *>* 5. (A) Area under the receiver operating characteristic curve (AUROC). (B) Balanced accuracy, the average of the fractions correctly classified in the two groups. (C,D) Fractions correctly classified among early rebounds (*T*_reb_ *≤* 8) and late rebounds (*T*_reb_ *>* 8), respectively.

**Figure S13:**
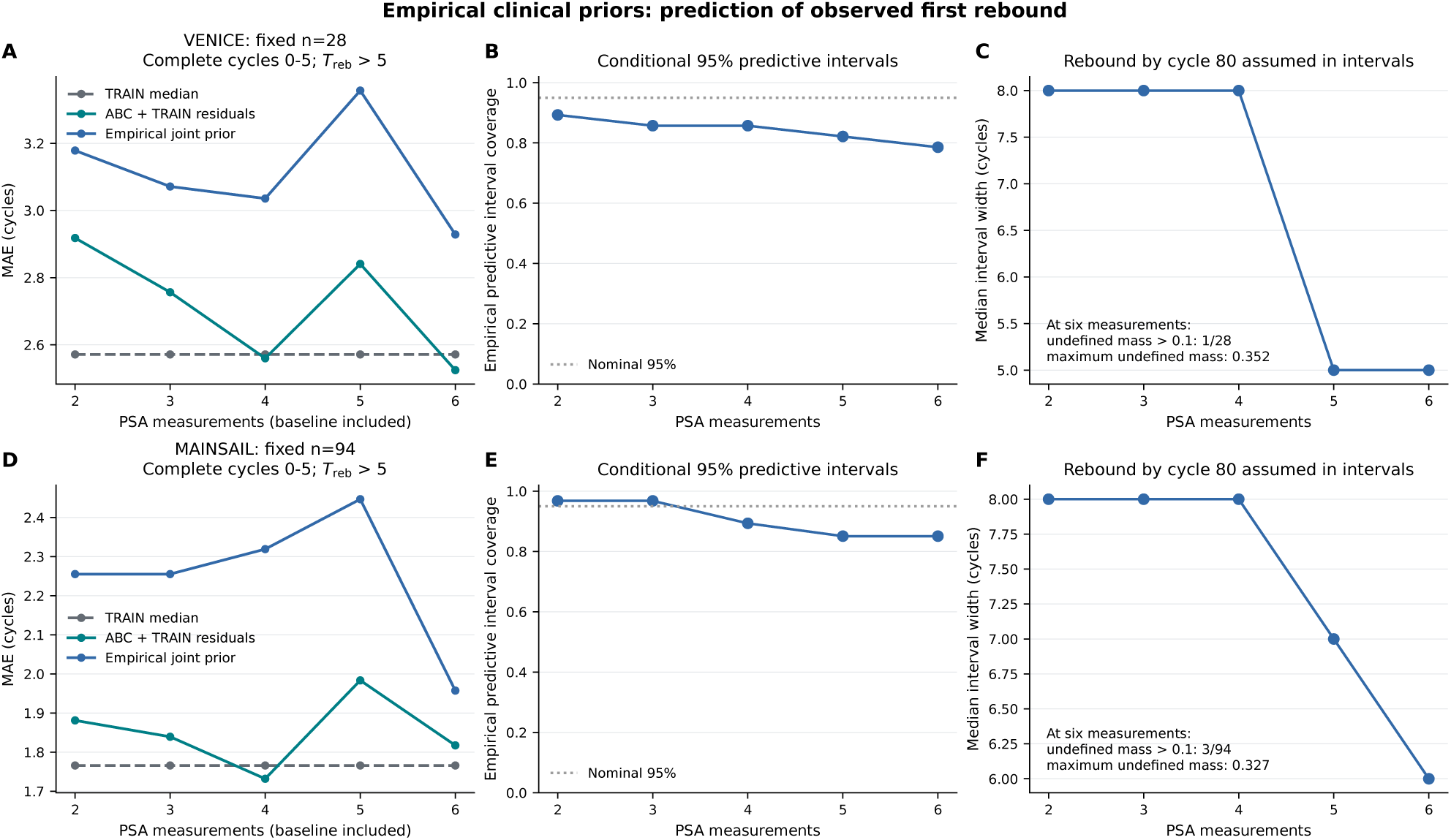
Forecasting rebound from curves fitted to VENICE training patients. At each measurement count, the empirical Bayes model gave greater weight to curves that followed the patient’s PSA readings so far. The top row shows the same 28 held-out VENICE patients and the bottom row the same 94 MAINSAIL patients, all with rebound after cycle 5. (A,D) Mean absolute error in *T*_reb_ for empirical Bayes, ABC with fluctuations sampled from the training data, and a forecast of the VENICE training median for every patient. (B,E) Fraction of observed rebound cycles inside the model’s 95% prediction interval. (C,F) Median interval width in cycles. Intervals use only modeled histories with a rebound by cycle 80. The annotations summarize the predicted probability of no qualifying rebound by then at six readings.

**Figure S14:**
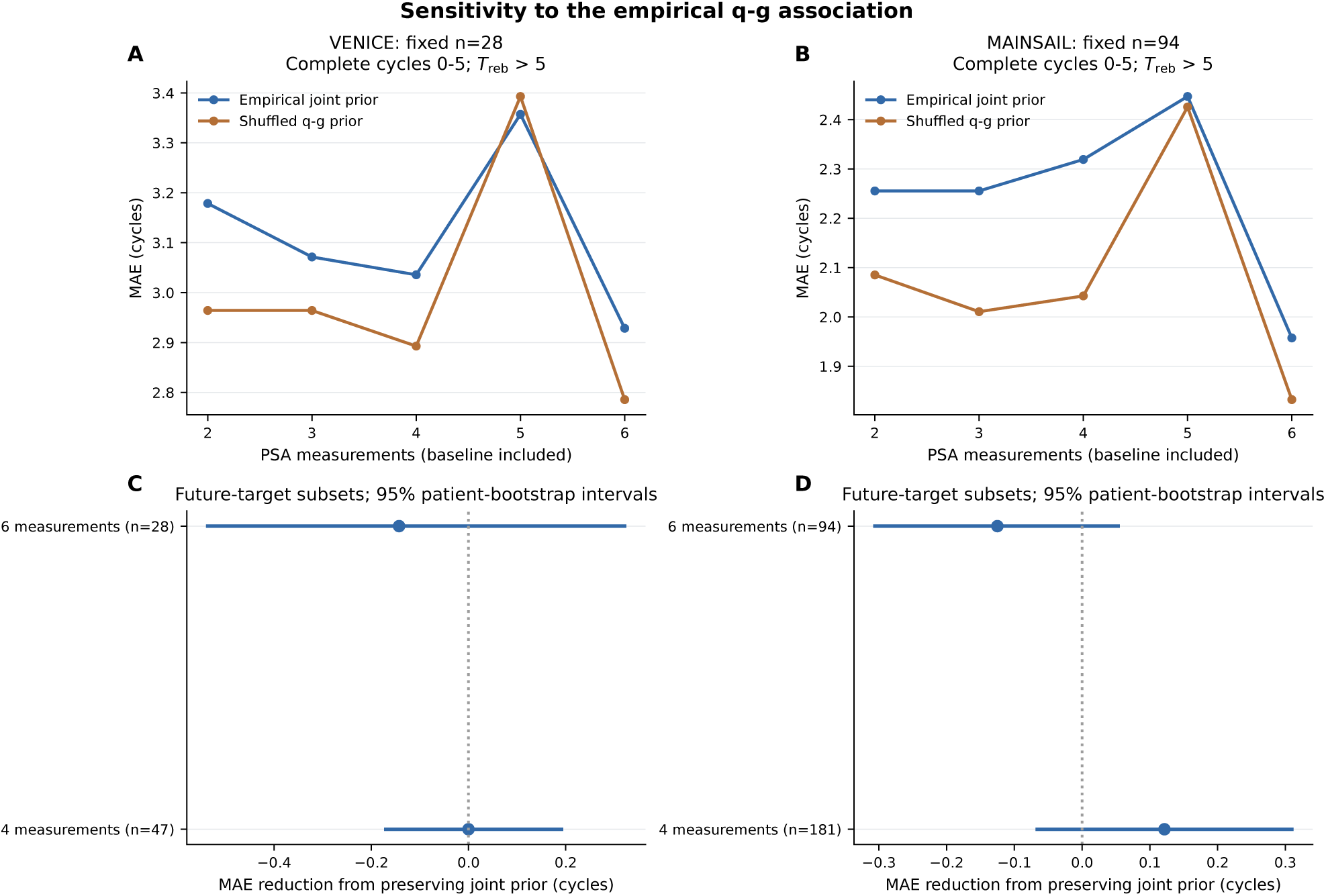
Testing whether the association between the two regrowth parameters improves rebound forecasts. The empirical Bayes model used each VENICE training patient’s fitted initial weight *q* and growth rate *g* together. For comparison, we shuffled *g* within five groups of training patients ranked by their decline rate *d*. (A,B) Mean absolute error in *T*_reb_ using two to six PSA readings in the same 28 held-out VENICE and 94 MAINSAIL patients with *T*_reb_ *>* 5. (C,D) Paired difference in error among patients whose rebound was still ahead at the last reading. Four readings included 47 VENICE and 181 MAINSAIL patients, and six readings included 28 and 94, respectively. Positive values mean that keeping *q* and *g* together reduced error. Bars give 95% patient-bootstrap intervals.

**Figure S15:**
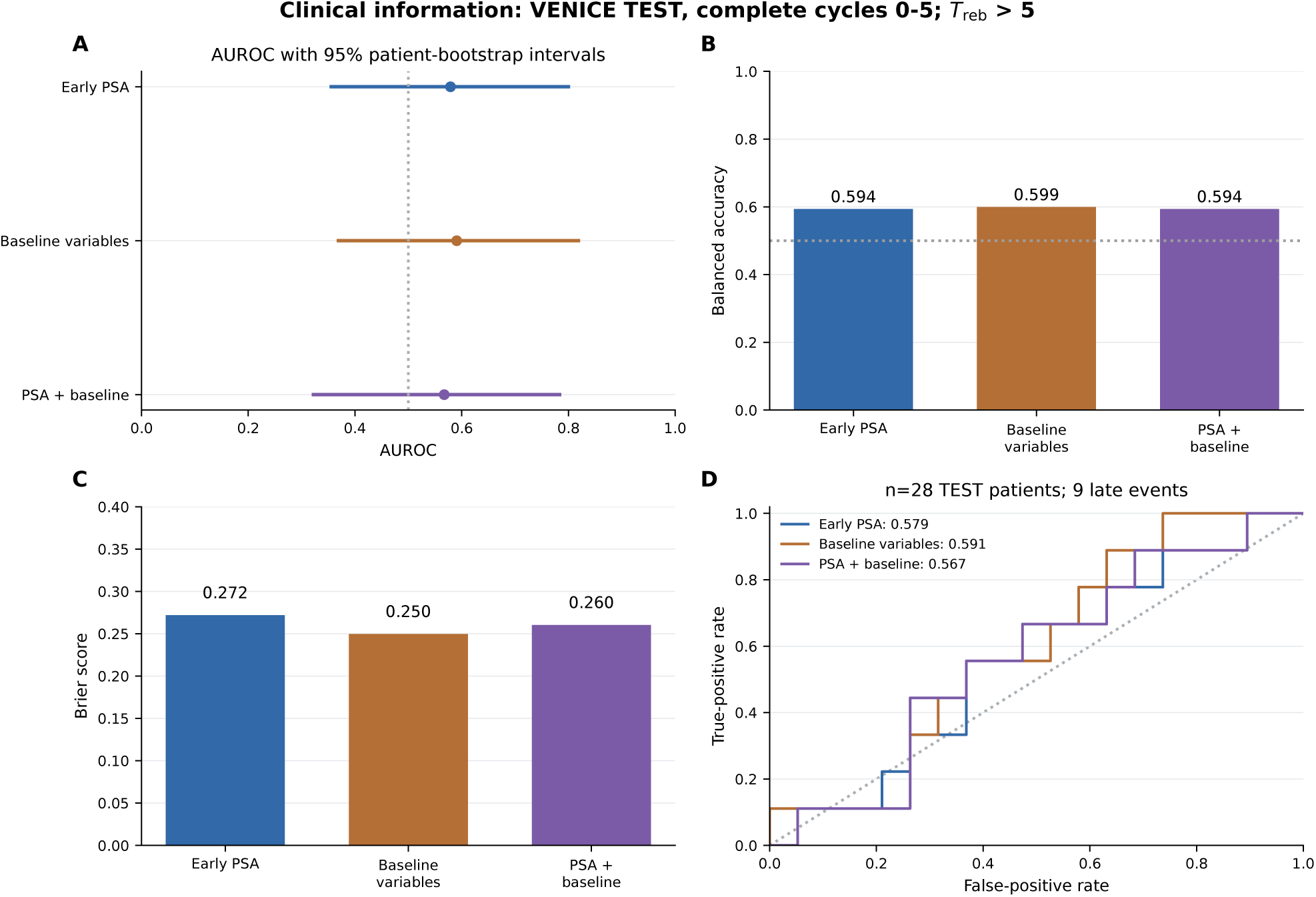
Do baseline clinical measurements improve classification beyond early PSA? We trained three logistic models in VENICE using the first six PSA readings, baseline variables, or both. Baseline variables included absolute PSA, performance status, body mass index, testosterone, hemoglobin, alkaline phosphatase, creatinine, phosphorus, calcium, and albumin. All models were fitted and tuned on training patients and tested on the same 28 held-out patients with *T*_reb_ *>* 5, nine of whom rebounded after cycle 8. (A) Area under the receiver operating characteristic curve (AUROC), with 95% intervals from resampling test patients while holding the models fixed. (B) Balanced accuracy at a probability threshold of 0.5. (C) Brier score, the mean squared error of the predicted probability of late rebound. (D) Receiver operating characteristic curves for the three models.

**Figure S16:**
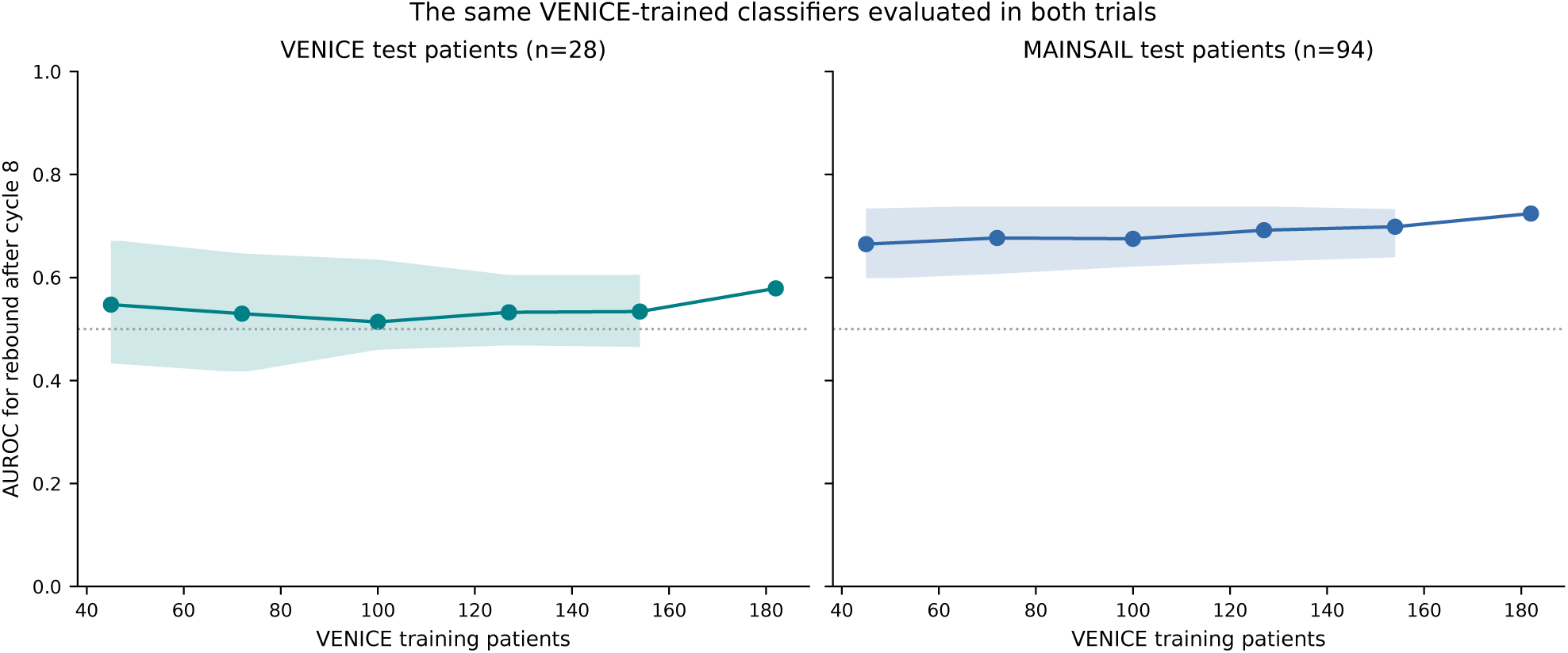
How did classifier performance change as more VENICE patients were used for training? Each logistic model used the first six PSA readings to predict whether rebound would occur after cycle 8. We tested every model on the same 28 held-out VENICE patients (left) and 94 MAINSAIL patients (right), all of whom rebounded after cycle 5. For each training-set size from 45 to 154, dots show the mean area under the receiver operating characteristic curve (AUROC) across 20 subsets and shading shows the central 95% range across subsets. The final point in each panel shows the performance of a single model fitted to all 182 eligible VENICE training patients.

**Figure S17:**
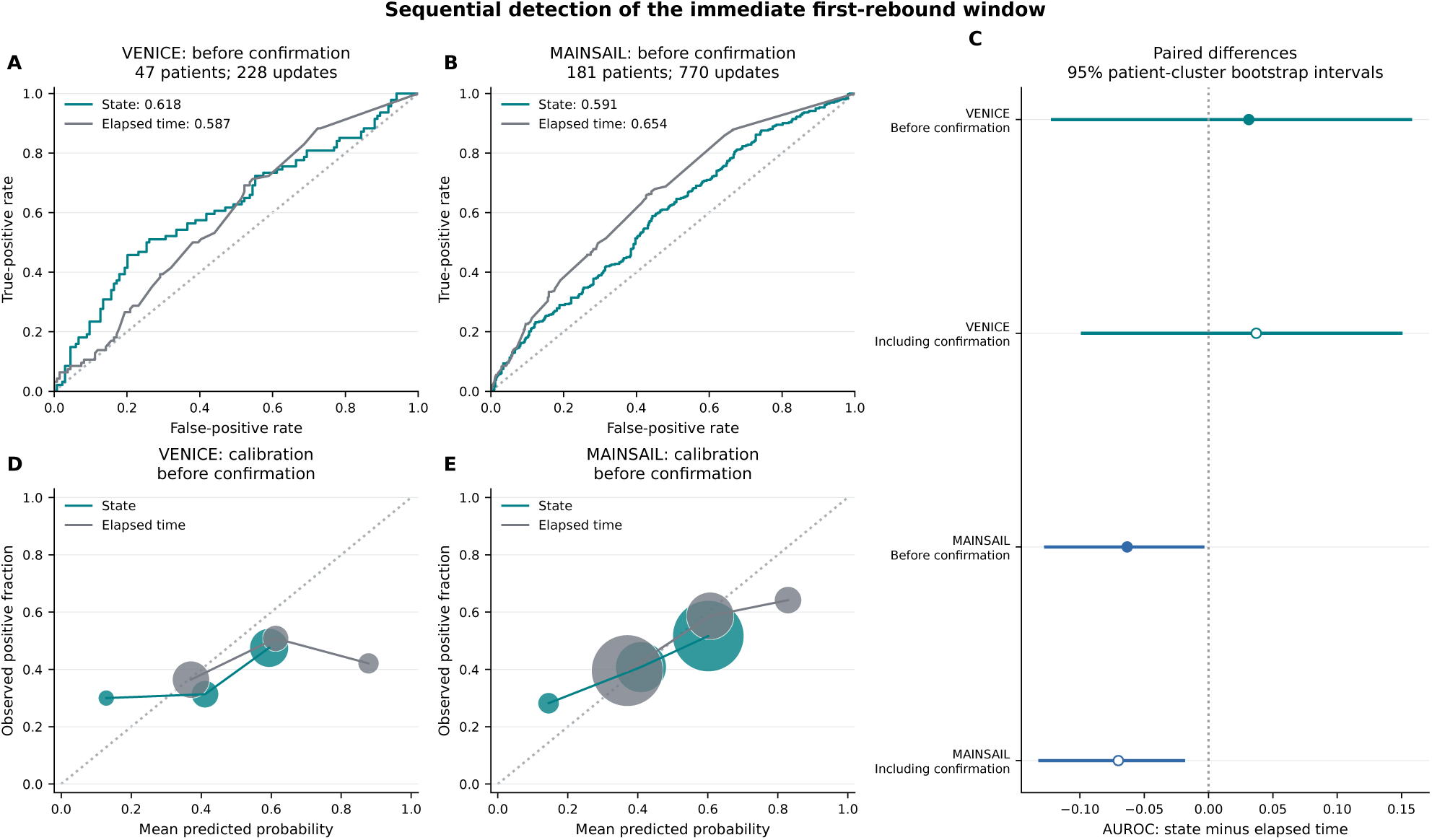
Can the recent PSA trend identify a visit close to rebound? Beginning with the fourth PSA measurement, each model estimated whether the current visit was the first PSA low after cycle 3 followed by a rise (*T*_reb_) or one of its two neighboring visits. (A,B) ROC curves compare the PSA trend with elapsed time since the fourth measurement. They use visits through the low in held-out VENICE patients (228 visits, 47 patients) and in MAINSAIL (770 visits, 181 patients). (C) Points show the difference in area under the ROC curve (PSA minus elapsed time). Filled points use the same visits as A and B. Open points also include the next visit, when PSA rose. Bars show 95% intervals obtained by resampling patients. (D,E) Each point compares the mean predicted probability with the fraction of visits actually in the window for predictions grouped in bins of width 0.25. Larger points represent more visits.

**Figure S18:**
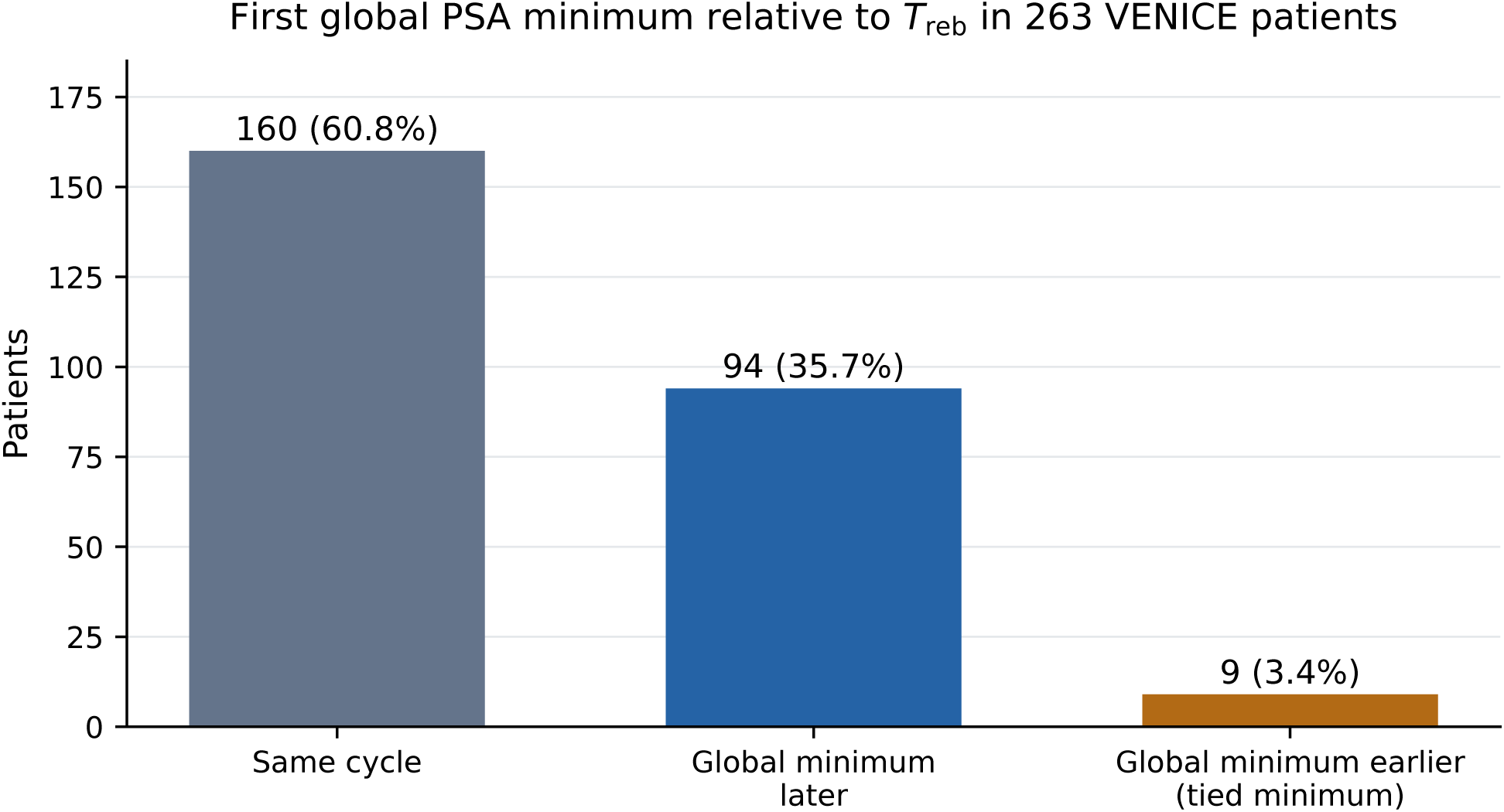
When does the first PSA low differ from the lowest PSA recorded during follow-up? In 160 of 263 VENICE patients, the first local low after cycle 3 followed by a rise (*T*_reb_) was also the first visit at the global PSA minimum. The global minimum came later in 94 patients. In nine, PSA first reached that minimum earlier and then equaled it again.

**Figure S19:**
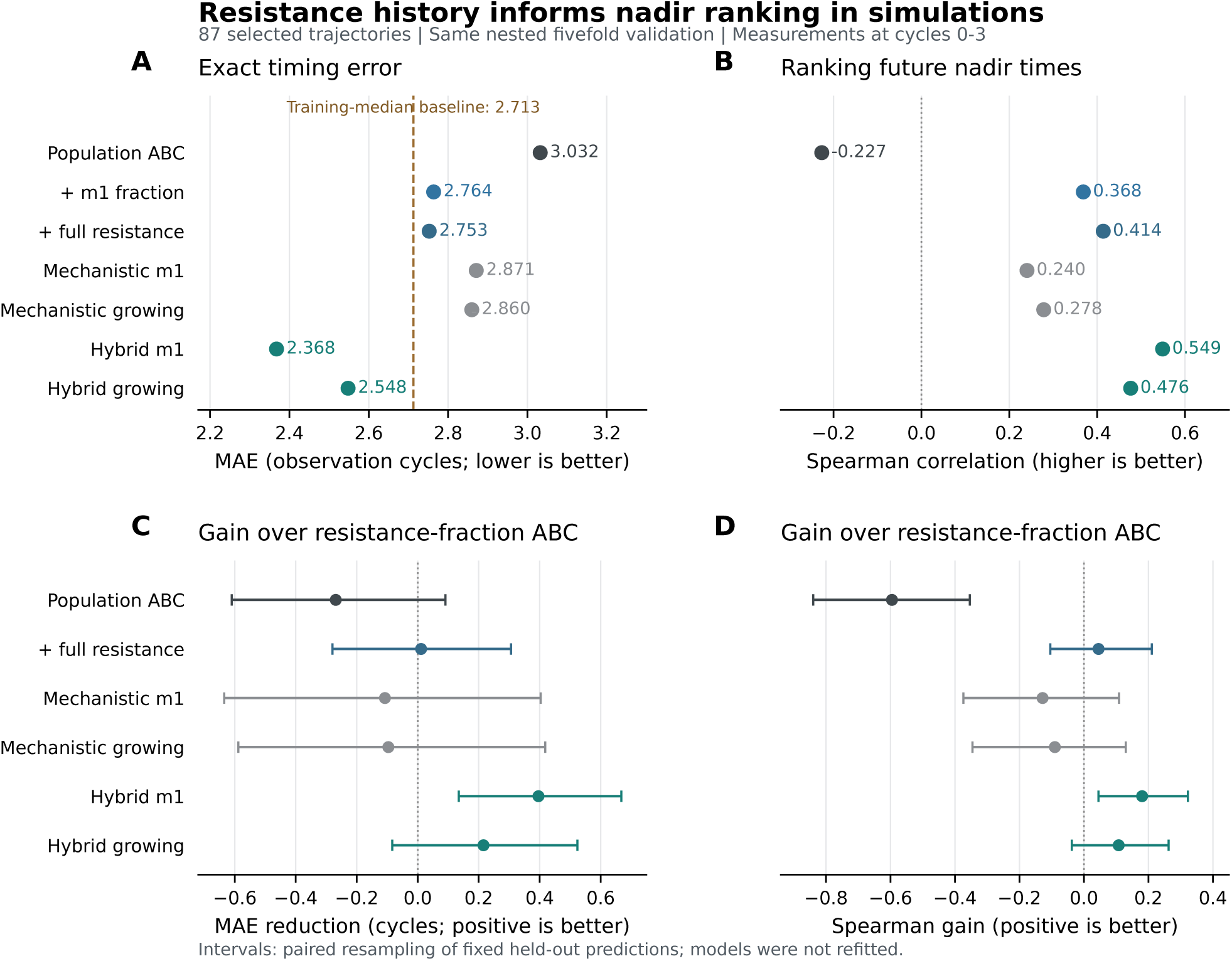
Measuring resistance helped predict which simulated populations would reach their nadir first. We retained 87 simulated trajectories whose lowest observed count first occurred after cycle 3 and was followed by a rise. All models used observations at cycles 0–3 and the same five cross-validation folds. (A,B) Mean absolute error in predicting the cycle of the lowest observed count and Spearman correlation with the observed nadir times. ABC used total cell counts alone, added the fraction carrying a drug 1 resistance mutation (*m*_1_), or used additional measures of resistance and growth. Mechanistic models estimated the nadir from early rates of decline and regrowth, counting either all *m*_1_ carriers or only those expected to grow under drug 1. The exploratory hybrids added those estimates and cell-composition measures to ABC. The dashed line in A gives the error from predicting the training median. (C,D) Reduction in error and gain in correlation relative to ABC with the *m*_1_ fraction. Positive values favor the listed model. Bars show paired 95% bootstrap intervals obtained by resampling trajectories with their held-out predictions fixed.

**Figure S20:**
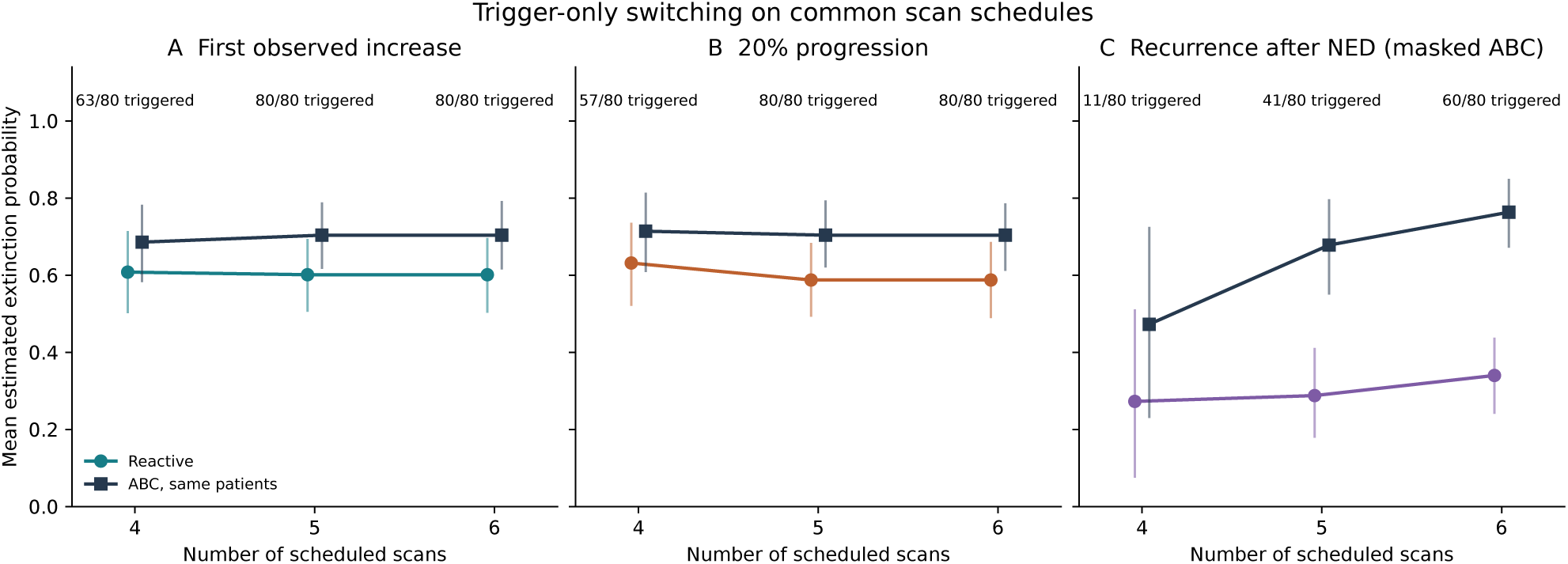
How often did each reactive rule trigger a switch, and what was the chance of extinction when it did? The first four scans measured cell counts at cycles 0, 4, 8, and 12. A fifth added cycle 16 and a sixth added cycle 19. The trigger was (A) the first increase from the previous scan, (B) an increase of at least 20% above the lowest earlier count, or (C) a count above 10,000 cells after an earlier scan below that detection threshold. Labels give the number of the 80 simulated patients who met each rule. Points compare the mean extinction probability after switching at the trigger or at the ABC-predicted nadir in those same patients. ABC used the counts at cycles 0–3. For the recurrence comparison in C, ABC recorded any early count below 10,000 as zero in both the reference simulations and the test patients before calculating changes between scans. Whiskers give 95% intervals from 2,000 bootstrap samples of patients.

**Table S2:** Noiseless reactive switching and matched ABC outcomes. Four scans occur at cycles 0, 4, 8, and 12; the fifth adds 16 and the sixth adds 19. Extinction probabilities are conditional on an observed trigger. The difference is ABC minus reactive extinction probability, with a 95% interval from 2,000 patient-bootstrap samples. ABC extinction probability across all 80 patients was 0.704. The saved extinction estimates are held fixed.

| Rule | Scans | Triggered | Reactive | Matched ABC | Difference [95% interval] |
|---|---|---|---|---|---|
| First increase | 4 | 63/80 | 0.608 | 0.686 | 0.078 [0.017, 0.138] |
| First increase | 5 | 80/80 | 0.601 | 0.704 | 0.103 [0.045, 0.159] |
| First increase | 6 | 80/80 | 0.601 | 0.704 | 0.103 [0.050, 0.166] |
| 20% progression | 4 | 57/80 | 0.632 | 0.714 | 0.082 [0.023, 0.146] |
| 20% progression | 5 | 80/80 | 0.588 | 0.704 | 0.116 [0.059, 0.182] |
| 20% progression | 6 | 80/80 | 0.588 | 0.704 | 0.116 [0.056, 0.179] |
| NED recurrence | 4 | 11/80 | 0.273 | 0.473 | 0.200 [−0.017, 0.414] |
| NED recurrence | 5 | 41/80 | 0.288 | 0.688 | 0.400 [0.278, 0.526] |
| NED recurrence | 6 | 60/80 | 0.340 | 0.770 | 0.430 [0.325, 0.529] |

**Figure S21:**
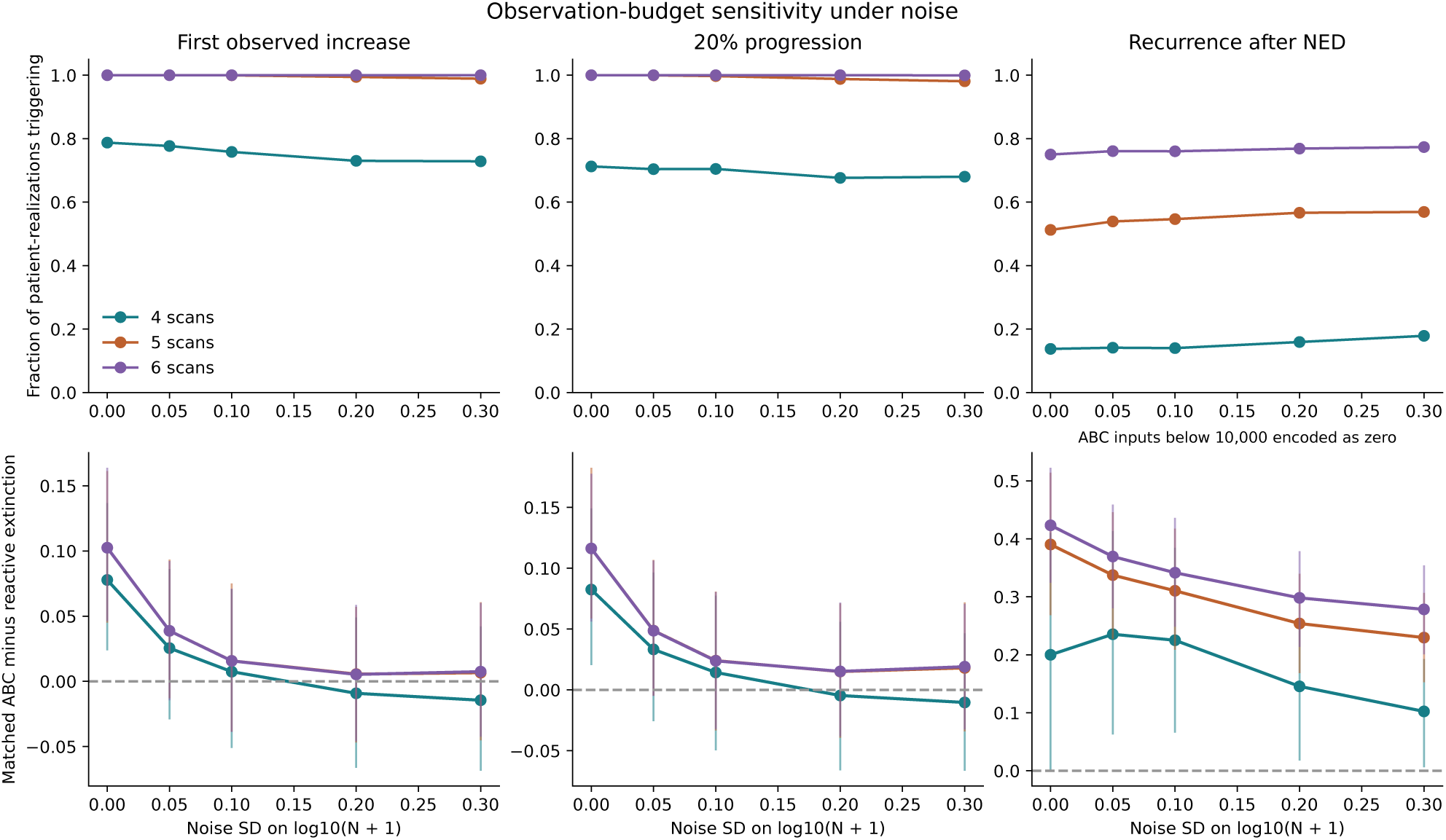
How does measurement noise affect reactive switching and its comparison with ABC? Both strategies used one noisy biomarker. The horizontal axis gives the standard deviation of the noise added to log_10_(*N* + 1), where *N* is the simulated cell count. Columns show the first observed increase, 20% progression above the previous minimum, and recurrence above 10,000 cells after a scan below that threshold. Colors show the four-, five-, and six-scan schedules ending at cycles 12, 16, and 19. The top row shows how often each rule triggered across 80 patients with 100 noise realizations per patient. The bottom row compares the two switch times for the same patients and noise realizations in which the rule triggered. The difference is the mean extinction probability under ABC minus the mean under reactive switching. For the recurrence rule, ABC recorded any early reading below 10,000 as zero before calculating changes between scans. The same threshold applied to the noisy test readings and the noise-free reference counts. Positive differences favor ABC. Whiskers give 95% bootstrap intervals, resampling each patient together with all 100 realizations.

**Table S3:** Six-measurement cutoff sensitivity in matched clinical cohorts. The event definition is *T*_reb_ *> c*. All rows for a trial use the same patients with complete cycles 0–5 and *T*_reb_ *>* 5. Entries give AUROC with 95% patient-bootstrap intervals. The primary definition uses cycle 8.

| Trial | Cutoff *c* | Early / late | ABC AUROC [95% interval] | Logistic AUROC [95% interval] |
|---|---|---|---|---|
| VENICE | 6 | 9 / 19 | 0.526 [0.307,0.750] | 0.480 [0.250,0.733] |
| VENICE | 7 | 13 / 15 | 0.564 [0.337,0.781] | 0.467 [0.245,0.701] |
| VENICE | 8 | 19 / 9 | 0.632 [0.364,0.884] | 0.579 [0.354,0.800] |
| VENICE | 9 | 21 / 7 | 0.735 [0.429,0.992] | 0.558 [0.268,0.835] |
| MAINSAIL | 6 | 32 / 62 | 0.729 [0.622,0.828] | 0.685 [0.564,0.799] |
| MAINSAIL | 7 | 51 / 43 | 0.627 [0.512,0.739] | 0.709 [0.601,0.810] |
| MAINSAIL | 8 | 67 / 27 | 0.638 [0.500,0.762] | 0.724 [0.604,0.832] |
| MAINSAIL | 9 | 81 / 13 | 0.733 [0.617,0.832] | 0.656 [0.528,0.781] |

**Figure S22:**
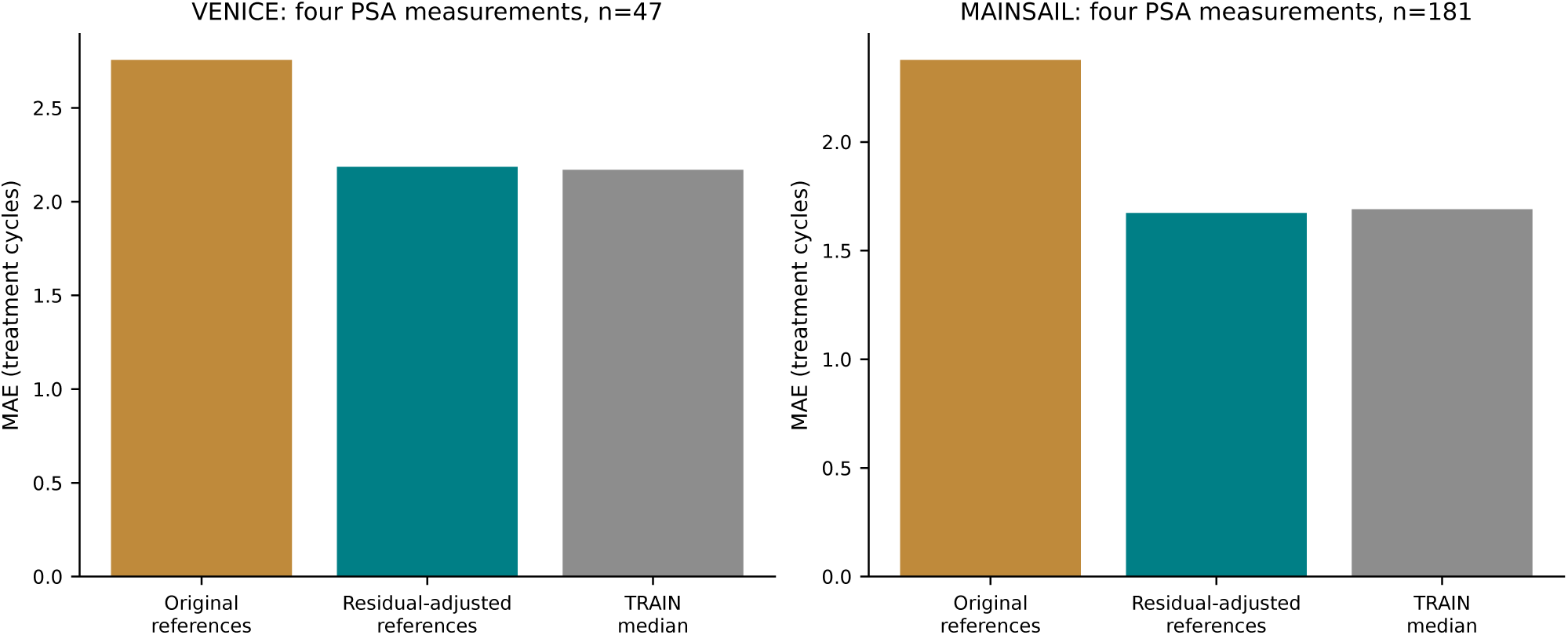
Forecasting the first PSA rebound from four measurements. Each bar shows the mean absolute error in predicting *T*_reb_ from PSA at baseline and cycles 1–3 in 47 held-out VENICE patients (left) and 181 MAINSAIL patients (right). ABC matched each patient’s early PSA to simulated trajectories. The first two bars use the same simulations, before and after adding fluctuations sampled from the VENICE training patients’ PSA residuals. The third bar shows the error from predicting the VENICE training median for everyone. Errors are in treatment cycles.

**Table S4:** Sequential timing errors on identical patient–visit pairs. MAE is in treatment cycles with equal weight for each patient’s average error. Reductions are comparator minus empirical Bayes MAE, so positive values favor empirical Bayes. The fixed comparator predicts cycle 6. The updated comparator uses the median among VENICE training patients whose rebound is not yet confirmed at the current cycle. One VENICE update lacks an updated-comparator prediction and is omitted from both sides of that comparison. Intervals use 2,000 patient-cluster bootstrap samples.

| Trial | Comparator | Updates | EB MAE | Comparator MAE | Reduction [95% interval] |
|---|---|---|---|---|---|
| VENICE | Fixed median | 181 | 1.766 | 2.170 | 0.404 [0.090, 0.788] |
| VENICE | Updated median | 180 | 1.775 | 1.632 | −0.143 [−0.347, 0.051] |
| MAINSAIL | Fixed median | 589 | 1.368 | 1.691 | 0.323 [0.179, 0.464] |
| MAINSAIL | Updated median | 589 | 1.368 | 1.346 | −0.021 [−0.145, 0.106] |

**Figure S23:**
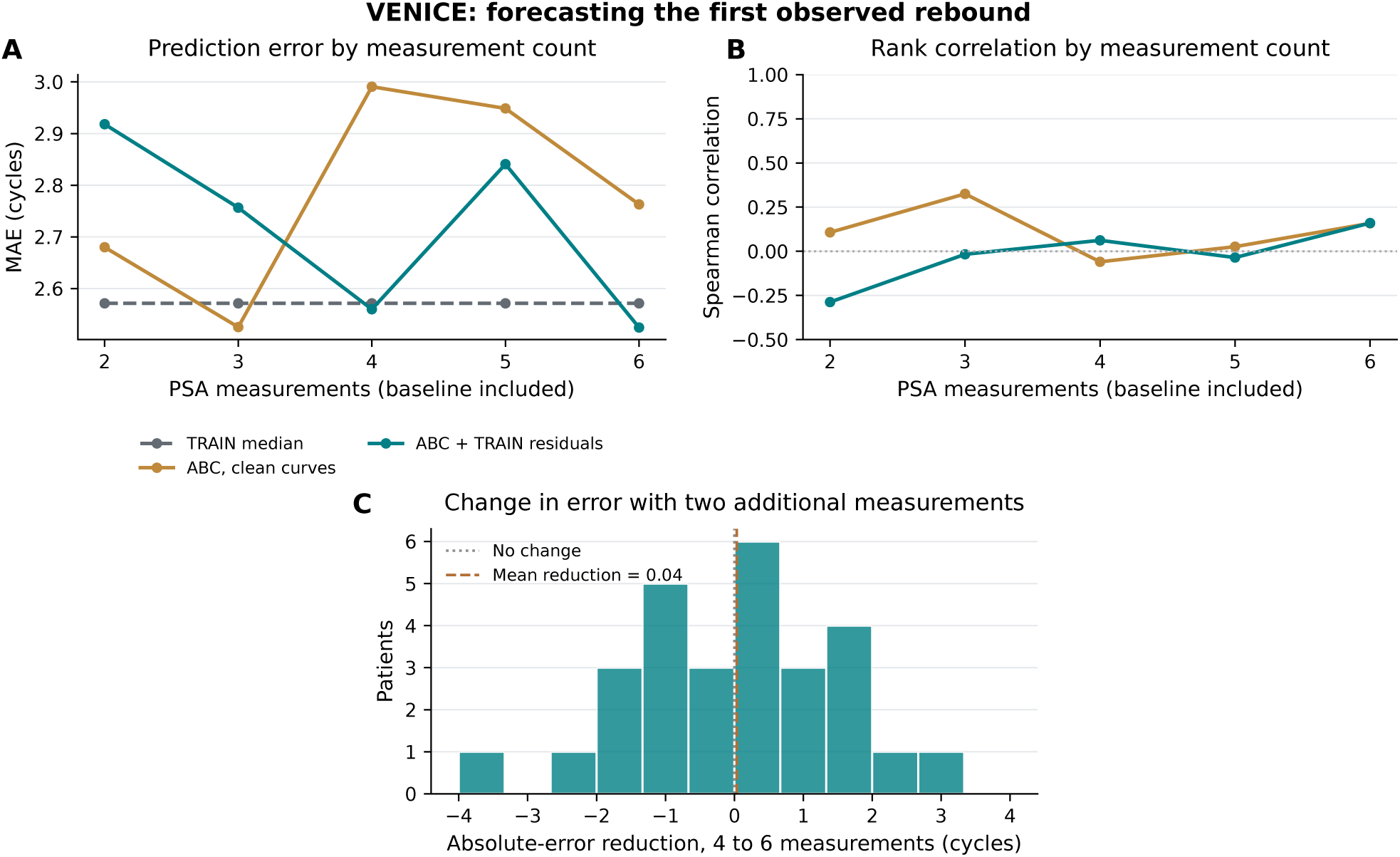
What do two additional PSA readings tell us about rebound timing in VENICE? All panels use the same 28 held-out patients with PSA measurements at cycles 0–5 and a first rebound-associated low (*T*_reb_) after cycle 5. (A,B) Mean absolute error and Spearman rank correlation as ABC received two to six readings, including baseline. The two ABC curves use simulated trajectories with or without fluctuations sampled from VENICE training patients. The dashed line in A gives the error from predicting the training median. (C) Distribution of the reduction in absolute error from four to six readings for ABC using simulations with added fluctuations. Positive values favor six readings. The dashed line marks the mean reduction of 0.04 cycles.

**Figure S24:**
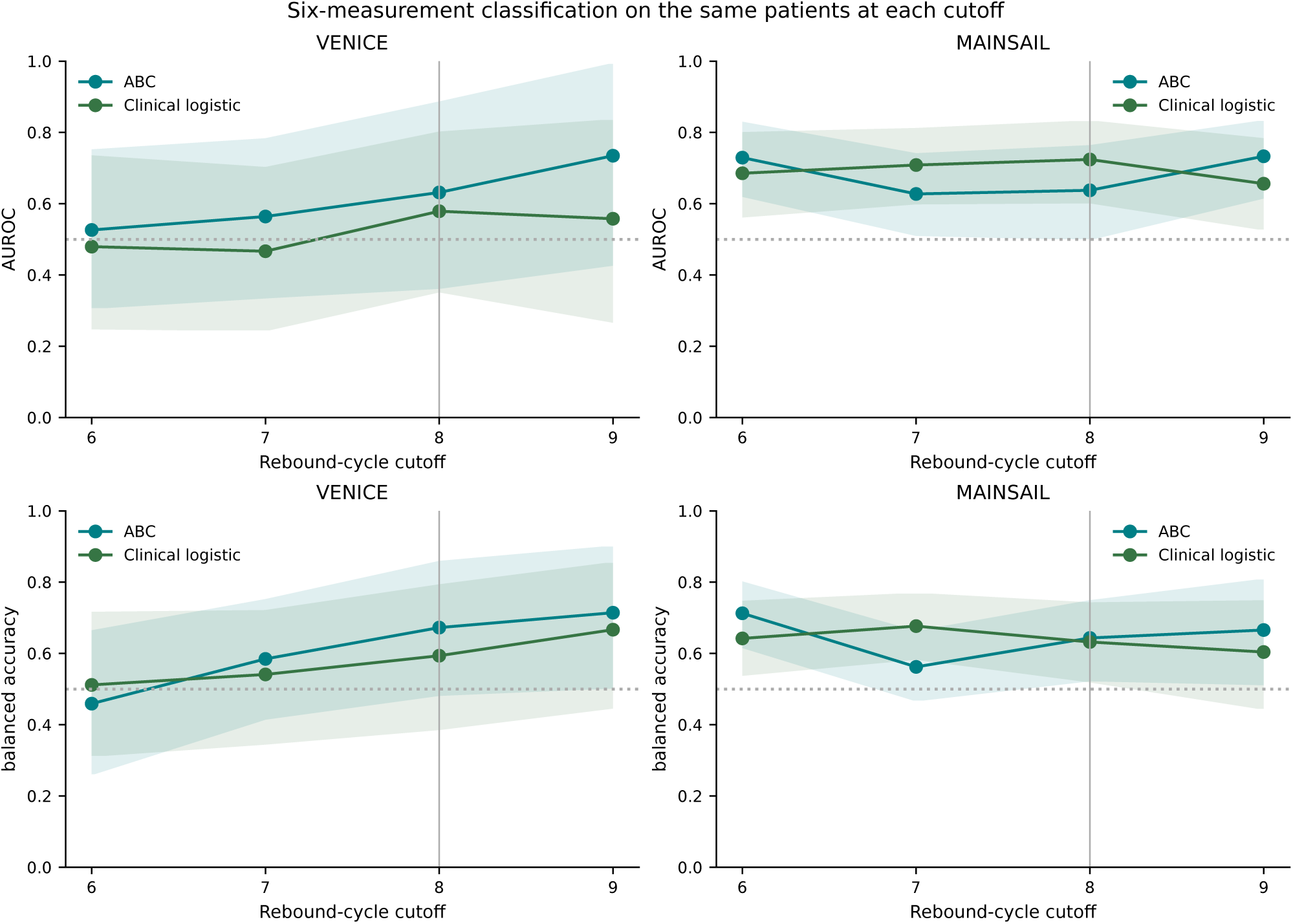
How does the choice of cutoff affect early-versus-late rebound classification? ABC and VENICE-trained logistic regression used PSA measurements through cycle 5 to classify rebound as early or late. At each cutoff *c*, the late group comprises patients whose first rebound-associated low occurred after that cycle (*T*_reb_ *> c*). All cutoffs use the same 28 held-out VENICE patients (left) and 94 MAINSAIL patients (right). The top row shows the area under the ROC curve. The bottom row shows balanced accuracy, the average of the fractions correctly classified in the early and late groups. The vertical line marks the primary cutoff at cycle 8. Shading gives 95% intervals from 2,000 patient bootstrap samples with predictions held fixed. Table S3 gives the class counts.

**Figure S25:**
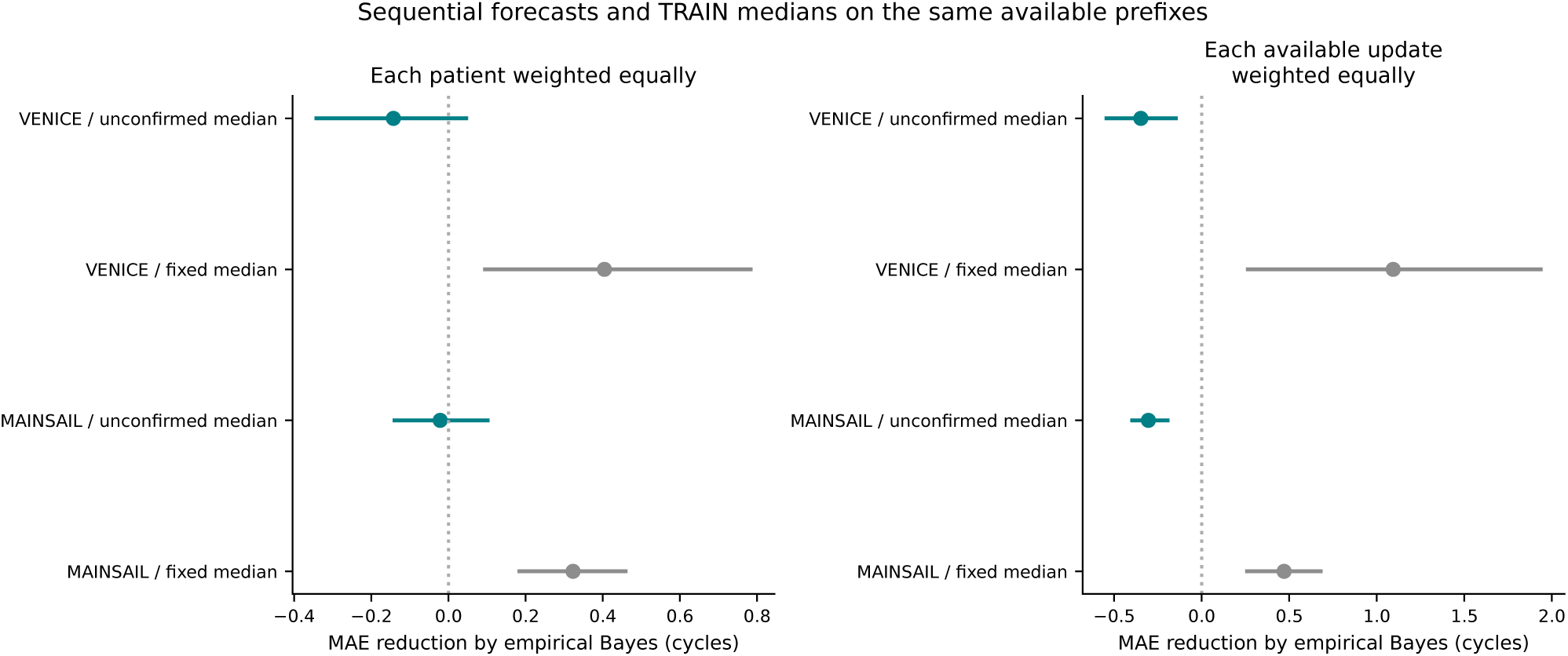
Updating the rebound forecast as PSA readings accumulate. From the fourth PSA reading onward, we compared empirical Bayes forecasts with two benchmarks at the same visits before *T*_reb_ in 47 held-out VENICE patients and 181 MAINSAIL patients. One benchmark always predicted cycle 6. The other used the median rebound cycle among VENICE training patients whose rebound was still unconfirmed at the cycle of prediction. Points show the benchmark’s mean absolute error minus the empirical Bayes error, in treatment cycles. Positive values favor empirical Bayes. Each patient contributes equally on the left, and each visit contributes equally on the right. Horizontal lines show 95% intervals from 2,000 patient bootstrap samples. Table S4 gives the numbers of visits compared.

**Figure S26:**
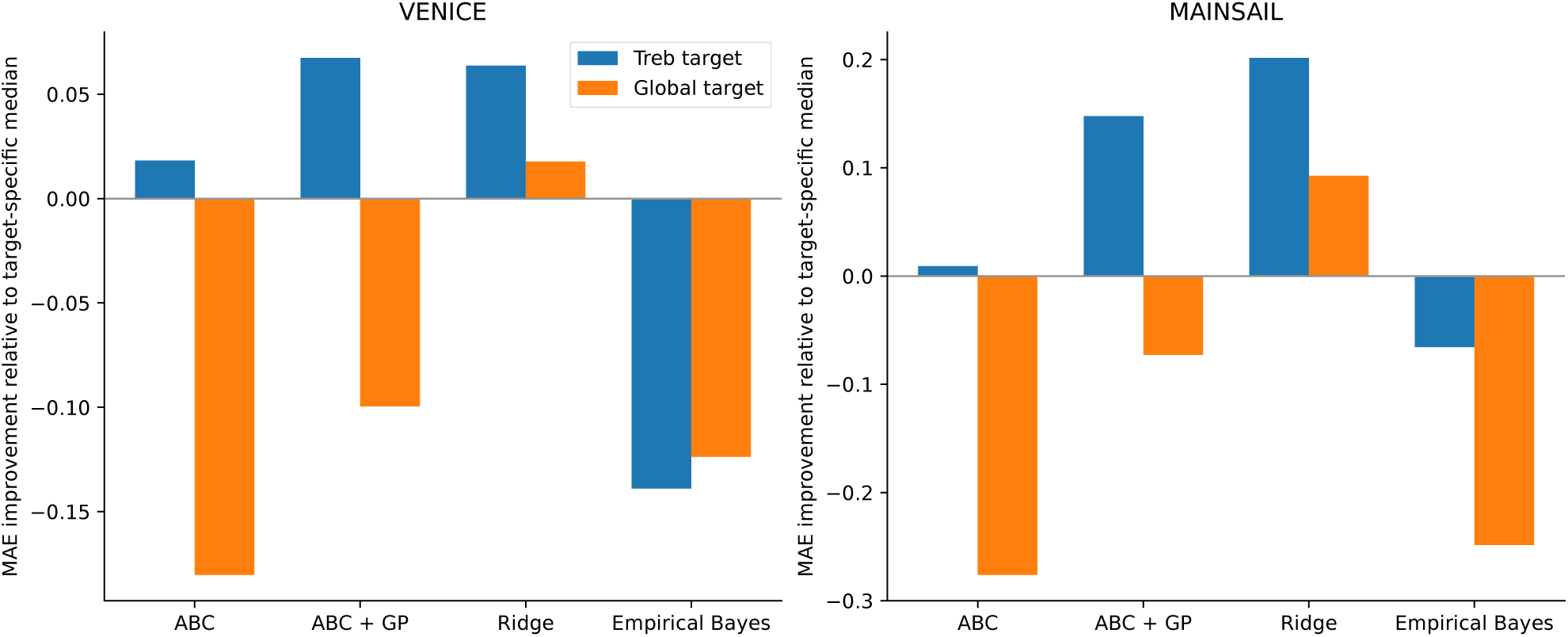
Forecasting the first PSA rebound or the lowest PSA reached during follow-up. Each model used the first six readings to predict either *T*_reb_, the first local low after cycle 3 followed by a rise, or the first visit at which PSA reached its lowest recorded value. The same 28 held-out VENICE patients (left) and 72 MAINSAIL patients (right) had both outcomes after cycle 5 and a further reading after the global minimum. Each bar gives 1 *−* MAE_model_*/*MAE_median_, using the training median for the corresponding outcome. Zero denotes the same mean absolute error as predicting that median for everyone. Positive values indicate a smaller error. In both trials ABC performed close to the median for the first rebound and had a larger error for the global minimum, whose timing depends on the length of follow-up.

**Figure S27:**
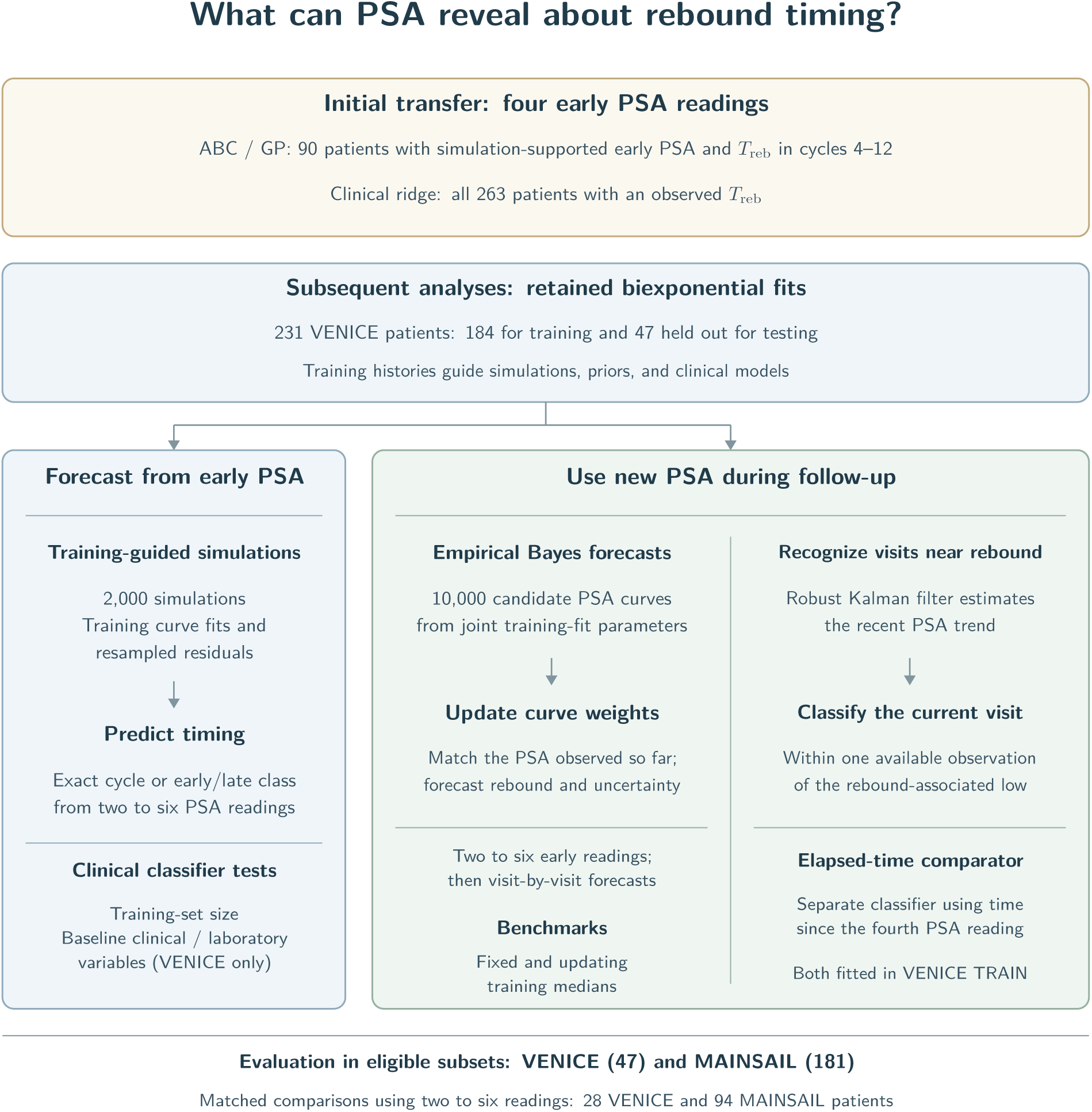
How we tested whether PSA could predict rebound. We first used four PSA readings to predict *T*_reb_, the first low after cycle 3 followed by a rise at the next visit. The initial VENICE analysis compared ABC with its Gaussian-process correction in 90 eligible patients and evaluated ridge regression in all 263 patients with an observed rebound. For subsequent analyses, we used 184 VENICE training histories to guide a second simulation library and fit the clinical models. The left branch tests whether early PSA predicts the rebound cycle or distinguishes rebound by cycle 8 from later rebound. The two branches on the right ask how the timing forecast changes with each new reading and whether a patient is already within one visit of the low. We evaluated these approaches in eligible subsets of 47 held-out VENICE and 181 MAINSAIL patients. Comparisons across two to six readings used the same 28 and 94 patients, respectively. We tested the additional value of baseline laboratory measurements in VENICE alone.

**Figure S28:**
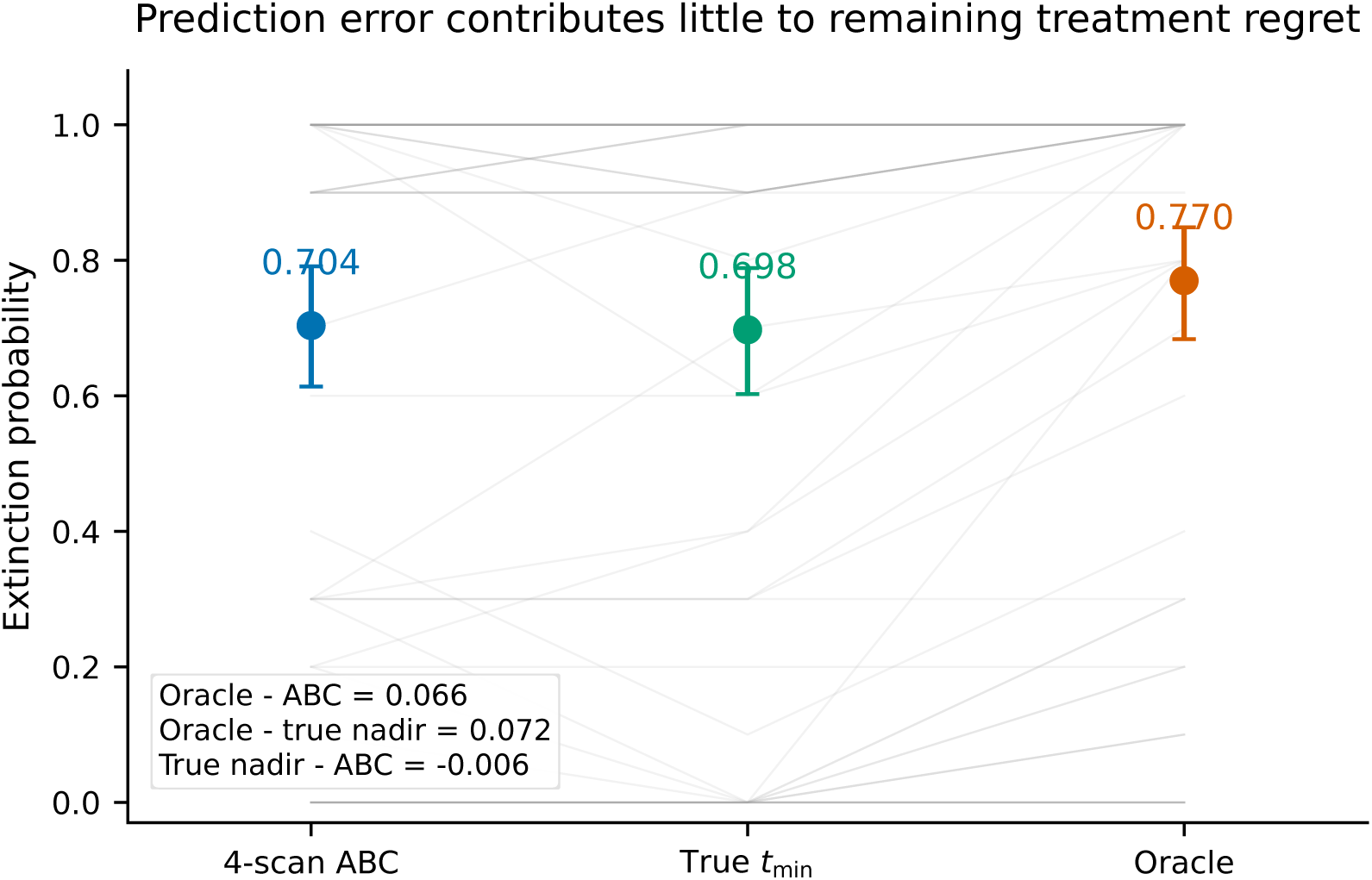
Switching at the predicted and true nadirs gave similar extinction probabilities. Each gray line connects three estimates for one simulated patient. From left to right, the switch occurred at the nadir predicted by ABC from four early counts, at the true nadir, or at the best of 20 switch times tested for that patient (the empirical oracle). Extinction probability at each switch time was estimated from ten replicate treatments. Colored dots give the means across 80 patients, and whiskers show 95% intervals from 10,000 bootstrap samples of patients. Mean extinction probability was 0.704 at the predicted nadir, 0.698 at the true nadir, and 0.770 at the best observed switch. The inset separates the gap to that best switch into the gap between the best switch and the true nadir and the additional difference from using the predicted nadir (Equation 3).

